# Genome sequencing identifies deep intronic and complex structural variants in inherited eye diseases

**DOI:** 10.64898/2026.12.21.26370854

**Authors:** Jinu Han, Emily M. Place, Marianna E. Weener, Riccardo Sangermano, John S. Borchert, Jatniel Rodriguez, Angelina Micacci, Mihoko Leon, Hilary Scott, Junwon Lee, Ikhyun Jun, Yuri Seo, Yong Joon Kim, Christopher Seungkyu Lee, Sung Soo Kim, Suk Ho Byeon, Ungsoo Samuel Kim, Dongju Won, Seung-Tae Lee, Michalis Georgiou, Rachel M. Huckfeldt, Jason Comander, Eric A. Pierce, Kinga M. Bujakowska

## Abstract

**Purpose:** To evaluate the diagnostic utility of genome sequencing (GS) in patients with inherited eye diseases who remained undiagnosed following prior exome sequencing (ES) or gene panel testing.

**Methods:** We performed GS in 213 undiagnosed probands from two tertiary referral centers. Structural variants (SVs) were analyzed with GATK-SV in cohort mode, integrating five callers. Mitochondrial deletions and repeat expansions were also assessed, and splicing variants were functionally tested where feasible.

**Results:** A molecular diagnosis was established in 103 probands (48.4%), including nine candidate diagnoses. The yield was higher in probands with a prior single pathogenic variant than in those without (60.0% vs. 40.6%; *P* = .006). One-third of diagnoses (34/103) required GS, including deep intronic variants, small or non-coding SVs and snRNA gene variants. Structural rearrangements disrupting *CHM* (inversion-deletion) and *RP2* (copy-neutral inversion) were resolved by cohort-level SV calling. The remaining diagnoses were detectable by reanalysis of prior data or by current exome designs; misinterpretation of existing data was the most common reason for a missed diagnosis (23.3%).

**Conclusion:** GS with multi-caller cohort-level SV analysis diagnosed nearly half of previously unresolved inherited eye diseases. Because two-thirds of diagnoses did not require GS, structured ES reanalysis should precede escalation to GS.

## Introduction

Exome sequencing (ES) and genome sequencing (GS) have become integral tools in the molecular diagnosis of inherited eye diseases in contemporary ophthalmic practice. Compared with ES, GS interrogates the entire genome without hybridization-based capture or PCR amplification, conferring several analytical advantages: superior detection of copy number variants (CNVs), improved identification of deep intronic and regulatory variants inaccessible to ES, more reliable characterization of structural variants (SVs), and more uniform coverage of GC-rich genomic regions that are systematically underrepresented in exome capture designs.^1,2^ As sequencing costs continue to decline, GS—despite remaining approximately three times more expensive than ES—is increasingly being adopted across clinical genomics programs, driving a shift towards a "genome-first" diagnostic paradigm. Nevertheless, GS is not without limitations: the substantial computational infrastructure required for analysis and storage of the large volume of generated data, together with the interpretive challenge posed by the vast number of variants identified in 95% of the non-coding genome, all represent significant practical barriers to its widespread implementation.

In inherited retinal diseases (IRDs), the diagnostic yield of ES or targeted gene panel sequencing is 55–65%, which is comparatively high relative to many other Mendelian disorders.^1,3–5^ Despite the theoretical advantages of GS, reported diagnostic rates in IRD cohorts have not increased substantially beyond those achieved with ES, with most studies citing yields of approximately 50–60%—not meaningfully different from well-optimized exome or panel approaches. A critical examination of the variants identified in prior GS studies reveals that the majority are located within exonic regions or within 50 bp of exon-intron boundaries—i.e., within the canonical capture zone of standard ES—suggesting that the incremental diagnostic benefit of GS has been modest in practice. Similarly, CNVs identified by GS in IRD cohorts have frequently involved three or more exons, a threshold at which exome-based CNV calling tools are already reasonably reliable.^3,6^ While several studies have demonstrated increased diagnostic yield through the detection of SVs and deep intronic variants by GS, the estimated incremental gain in diagnostic rate attributable specifically to GS-unique variant classes remains 10–30%.^1,4,7–9^

Several factors likely account for the limited additional diagnostic yield observed with GS relative to ES in IRDs. First, the functional annotation of non-coding variants remains substantially incomplete; without robust resources to support the pathogenicity of intronic, regulatory, and intergenic variants, their clinical interpretation is challenging even when detected. Second, most prior GS studies have employed only one or two SV calling algorithms,^1,8^ resulting in high false-positive rates and impeding appropriate filtering and clinical prioritization of genuine pathogenic SVs. Third, variant classes such as mobile element insertions (MEIs), mitochondrial variants, and copy-neutral SVs have frequently been excluded from the analytical scope of previous studies, potentially contributing to a lower-than-expected diagnostic yield. Finally, complex genomic rearrangements involving multiple breakpoints or copy-neutral configurations are inherently difficult to detect and characterize using short-read sequencing technologies and standard bioinformatic pipelines, and may be systematically underrepresented.^10,11^

To address these gaps, the present study aimed to evaluate the clinical utility of GS in a cohort of 213 undiagnosed probands with inherited eye diseases recruited from two tertiary referral centers in the United States and South Korea. SVs were analyzed using the GATK-SV cohort-mode pipeline deployed on the Terra cloud computing platform, integrating evidence from five orthogonal SV callers to improve sensitivity and specificity across diverse SV classes.^12^ Short tandem repeats and Mitochondrial SVs were also investigated simultaneously. This comprehensive, multimodal analytical strategy was designed to maximize diagnostic yield beyond what is achievable with conventional ES or single-caller SV analysis in patients who had previously remained undiagnosed.

## Materials and Methods

### Ethical guidelines and clinical evaluation

The study was approved by the institutional review board at the Human Studies Committee of Massachusetts Eye and Ear (MEE) and the Institutional Review Board at Severance Hospital and adhered to the tenets of the Declaration of Helsinki. Informed consent was obtained from all individuals on whom genetic testing was performed. Patients included in the study were recruited and clinically examined at MEE (Boston, MA, USA) or Severance Hospital (Seoul, South Korea) and were assigned de-identified sample numbers that are known to the research team only. Ophthalmic examinations included best-corrected visual acuity, visual field testing, optical coherence tomography, fundus photographs, fundus autofluorescence, wide fundus photographs, and full-field electroretinogram if indicated.

### Genomic DNA extraction, genome sequencing and sequence analyses

DNA was extracted from venous blood using the DNeasy Blood and Tissue Kit (Qiagen, Hilden, Germany) and sequenced on Hiseq or NovaSeq 6000 NGS platform (Illumina, San Diego, CA). Reads were aligned to hg38 alt-masked references with DRAGEN v.4.0.3 (US samples) or DRAGMAP v.1.3.0 (Korean samples), and duplicate reads were marked with MarkDuplicatesSpark. The sample gVCF files were generated with Genome Analysis Toolkit (GATK) Haplotypecaller v.4.4.0.0, and joint calling was done with GenomicsDBImport and GenotypeGVCFs.^13^ The joint call sets were filtered with Variant Quality Score Recalibration (VQSR). The joint-called VCF file was uploaded into seqr (https://seqr.broadinstitute.org/),^14^ and annotated using the Variant Effect Predictor (VEP) tool (https://useast.ensembl.org/info/docs/tools/vep/) with in silico predictors (AlphaGenome, AlphaMissense, BayesDel, CADD, REVEL, SpliceAI, and VEST).^14–21^ Large mitochondrial deletions were called with mitoSAlt,^22^ and known disease-associated repeat expansions were genotyped with ExpansionHunter (Supplemental Figure 1).^23^ Rare variants were selected based on the minor allele frequency (MAF) in gnomAD v4.1, depending on the pattern of inheritance. If a single pathogenic or likely pathogenic variant was found in autosomal recessive genes, the MAF threshold was adjusted to 0.1 to detect common hypomorphic variants such as c.5603A>T; p.(Asn1868Ile) in *ABCA4*.^24–26^ Variants were classified according to the ACMG/AMP guidelines^27^ refined by the ClinGen Sequence Variant Interpretation (SVI) working group (Supplemental Figure 2).^28–31^ Given that the cohort was recruited across multinational samples, we performed rigorous quality control to address potential issues such as sample duplication and sex misclassification; one sample showed discordance between recorded and genetically inferred sex and was corrected (Supplemental Table 1). The details of the annotation and variant filtering process are described in the Supplemental Methods.

### Structural variant analysis

SVs were called using GATK-SV cohort mode (v0.28.4-beta), which combines split-read (SR) and discordant paired-end (PE) evidence from Manta, Wham, and SCRAMble^32–34^ with read depth (RD) evidence from GATK-gCNV and cn.MOPS.^35,36^ Candidate SV calls were merged and filtered using a random forest model that evaluates SVs with respect to alignment signatures including PE, SR, RD, and B-allele frequencies.^12^ Thirteen samples with poor coverage uniformity were excluded from read-depth calling and were analyzed by Manta and Wham.^32,33^ The remaining 201 samples were divided into two batches by whole-genome dosage score and PCR status (101 and 100 samples) for copy-number calling. They were then merged for cohort-level genotyping, complex-variant resolution and annotation, including population allele frequencies (Supplemental Figure 3). One sample, later found to come from family that included only unaffected individuals, was excluded, leaving 200 probands in the joint callset. Breakpoints were confirmed by Sanger sequencing where feasible.

### Mini-gene splicing assays

Splicing assays were performed using a mini-gene split GFP construct, in which N and C-terminal parts of the *GFP* gene were separated by *SMN1* introns 7 and 8 (NM_000344).^37^ Reference and mutated gene fragments containing 500-1000 bp of the test sequences flanked with 30bp vector homology arms were synthesized (TWIST Bioscience) and cloned into the mini-gene construct (Gibson Assembly Master Mix, New England Biolabs). After Sanger sequencing verification of all constructs, they were transfected into HEK293 cells (Lipofectamine 3000, Thermo Fisher Scientific). Forty-eight hours post-transfection, total RNA was extracted (RNeasy Mini Kit, Qiagen) and cDNA was generated using random hexamer primers (SuperScript IV Synthesis Kit, Thermo Fisher Scientific). Subsequently, the minigene transcripts were amplified from the cDNA using primers specific to the split GFP fragments (F: 5’-CACACTGGTGACAACATTTACATAC-3’; R: 5’-GAAATCGTGCTGTTTCATGTGATC-3’). The PCR products were column-purified (DNA Clean & Concentrator-5, Zymo Research) and analyzed by Sanger sequencing or with next-generation amplicon sequencing (MiSeq, Illumina, OGI Genomics Core). The splicing pattern analysis was performed by aligning the sequence reads to the hg38 reference genome and visualization using the Integrative Genome Viewer (IGV).^38^

## Results

### Study cohort and diagnostic yield

A cohort of 265 individuals from 213 families (131 enrolled in the USA & 82 in South Korea) were sequenced with GS. Of these, 185 families were proband only, 8 were duo/duo+, and 20 were trio/trio+. All probands were previously screened with ES or targeted panel sequencing, and the results were reported as non-diagnostic. The mean sequencing depth was 40.5x for the autosomal genome and 3,694x for the mitochondrial genome. Among the 213 probands, 113 (53.1%) were female. Consanguinity was confirmed in three families. The most common clinical diagnoses were retinitis pigmentosa (RP; n=117, 54.9%), macular dystrophy (MD; n=17, 8.0%), Leber congenital amaurosis/early-onset severe retinal dystrophy (LCA/EOSRD; n=16, 7.5%), infantile nystagmus syndrome (INS; n=13, 6.1%), cone or cone-rod dystrophy (CD/CRD; n=15, 7.0%), unspecified retinal dystrophy (n=7, 3.3%) and other less frequent ocular phenotypes (n=28, 13.1%). Genetic ancestry was inferred using gnomAD v3 principal component analysis and random forest classification; the two predominant ancestry groups were Non-Finnish European (NFE; n=102, 47.9%) and East Asian (EAS; n=85, 39.9%), reflecting the multinational composition of the cohort (Supplemental Figure 4).

GS identified 94 causal/likely causal genotypes (44.1%; classified as solved) and 9 candidate diagnoses (4.2%; Tier 3 VUS) (Figure 1, Supplemental Table 1-2). The diagnostic yield did not differ significantly between the two centers (OGI: 60/131, 45.8%; Korea: 43/82, 52.4%; *P* = .346), nor between ancestry groups (EAS: 43/85, 50.6%; NFE: 48/102, 47.1%; *P* = .631). Similarly, no significant difference in diagnostic yield was observed between female and male probands (54.0% vs. 42.0%, respectively; *P* = .081). Of the 213 cases, 85 (39.9%) had a single pathogenic or likely pathogenic variant previously identified in a known disease gene (the "monoallelic group") but lacked a confirmed second allele. The diagnostic yield in the monoallelic group was significantly higher than in probands without a prior candidate variant (60.0% [51/85] vs. 40.6% [52/128]; chi-square, *P* = .006). Among the 51 solved probands in the monoallelic group, a second variant within the same gene was identified in 33 cases (64.7%), confirming biallelic variants in that gene. In 17 probands, the diagnosis was established in a different gene, and in one (*SLC45A2*) the original variant was reinterpreted as a monoallelic dominant cause^39^ (Table 1). Thirty-four probands in the monoallelic group (40.0%) remained unsolved despite GS. *In silico* prediction scores and MAF for the novel missense variants are summarized in Supplemental Table 2.

**Figure 1.**
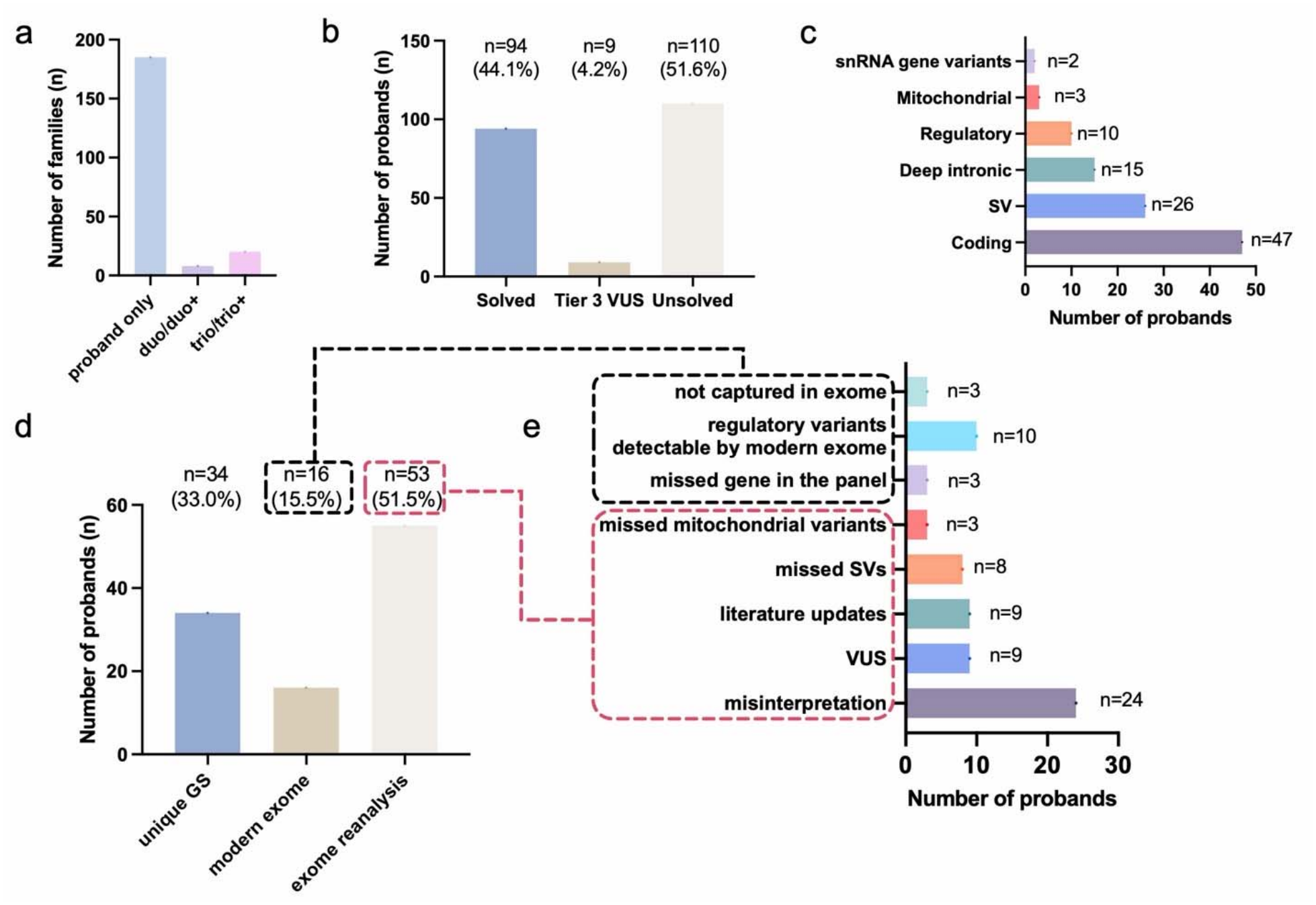
Overview of the study cohort, diagnostic yield, and spectrum of causative variants identified by genome sequencing. **(a)** Bar chart showing the pedigree structure of the 213 enrolled probands, categorized by the availability of family members for sequencing: proband only, duo or duo-plus, and trio or trio-plus. **(b)** Overall molecular diagnostic yield in the study cohort (n=213). Probands were classified as Solved (definitive diagnosis; n=94, 44.1%), Tier 3 VUS (candidate diagnosis based on variant of uncertain significance; n=9, 4.2%), or Unsolved (n=110, 51.6%). **(c)** Horizontal bar chart showing the number of new diagnoses (n=103), stratified by variant class: coding variants (n=47), structural variants (SVs; n=26), deep intronic variants (n=15), regulatory or non-coding variants (n=10), mitochondrial variants (n=3), and snRNA gene variants (n=2). **(d)** Classification of diagnoses according to the sequencing strategy required for diagnosis. Unique GS (n=34, 33.0%) denotes variants exclusively detectable by genome sequencing; modern exome (n=16, 15.5%) denotes variants detectable by contemporary exome designs but missed by prior testing; and exome reanalysis (n=53, 51.5%) denotes variants present in prior sequencing data but not identified at the time of original analysis. **(e)** Detailed breakdown of reasons for prior missed diagnosis corresponding to the categories in (d). Dashed boxes indicate the correspondence between diagnostic categories in (d) and specific reasons in (e). Black dashed box: variants detectable by modern exome, comprising regulatory variants covered by contemporary capture kits (n=10), variants not captured in old exome designs (n=3), and genes absent from prior targeted panels (n=3). Red dashed box: variants missed through analytical or interpretive failure, including misinterpretation of existing data (n=24), previously reported variants of uncertain significance (VUS; n=9), literature updates enabling novel gene-disease associations (n=9), missed structural variants (n=8), and missed mitochondrial variants (n=3).

**Table 1.** Molecular diagnoses in 51 solved probands referred with a monoallelic variant.

| **Patient ID (phenotype)** | **Prior monoallelic finding** | **Final causative gene** | **Variant(s) identified by GS** | **GS required** |
|---|---|---|---|---|
| **Second allele identified in the same gene (n = 33)** |  |  |  |  |
| OGI1573 (STGD) | *ABCA4* c.834del; p.(Asp279Ilefs\*21) | *ABCA4* (AR) | c.1927G>A; p.(Val643Met) | No |
| OGI3591 (STGD) | ABCA4 c.4918C>T; p.(Arg1640Trp) | *ABCA4* (AR) | c.5603A>T; p.(Asn1868Ile) | No |
| OGI1341 (RP) | *ADGRV1* c.11256del; p.(Gly3753Valfs\*13) | *ADGRV1* (AR) | c.5443+731C>G | Yes |
| OGI3581 (LCA/EOSRD) | *CEP290* c.3176del; p.(Ile1059Lysfs\*6) | *CEP290* (AR) | c.1190-1636A>G | Yes |
| URD_GH086 (Corneal dystrophy) | *CHST6* c.820G>A; p.(Glu274Lys) | *CHST6* (AR) | upstream deletion (40.3 kb) | Yes |
| OGI1885 (Likely NCL) | *CLN3* partial exon 6–7 deletion (0.7 kb) | *CLN3* (AR) | exon 8-9 deletion (1.0 kb) | Yes |
| URD_GH016 (RP) | *CNGB1* c.217+5G>C | *CNGB1* (AR) | c.2154C>T; p.(Gly718=) | No |
| URD_GH060 (Syndromic optic atrophy) | *ECHS1* c.861C>A; p.(Phe287Leu) | *ECHS1* (AR) | exon 5-8 duplication (52.0 kb) | No |
| IR_GH0097 (RP) | *EYS* c.6557G>A; p.(Gly2186Glu) | *EYS* (AR) | non-coding exon 1-2 deletion (1.06 Mb) | Yes |
| OGI1304 (RP) | *EYS* c.8054G>A; p.(Gly2685Glu) | *EYS* (AR) | exon 29 tandem duplication (9.4 kb) | Yes |
| OGI2045 (RP) | *EYS* c.4350_4356del; p.(Ile1451Profs\*3) | *EYS* (AR) | exon 33 deletion (29.1 kb) | Yes |
| OGI475 (RP) | *EYS* c.3003T>A; p.(Cys1001\*) | *EYS* (AR) | c.2259+3291G>T | Yes |
| URD_GH058 (RP) | *EYS* c.2528G>A; p.(Gly843Glu) | *EYS* (AR) | non-coding exon 1-2 deletion (227.0 kb) | Yes |
| URD_GH069 (RP) | *EYS* c.2697C>A; p.(Cys899\*) | *EYS* (AR) | non-coding exon 1-2 deletion (1.06 Mb) | Yes |
| OGI2131 (RP) | *IMPG2* c.2716C>T; p.(Arg906\*) | *IMPG2* (AR) | exon 9 deletion (0.7 kb) | Yes |
| URD_SH004 (LCA/EOSRD) | *NMNAT1* c.709C>T; p.(Arg237Cys) | *NMNAT1* (AR) | c.-57+21C>T | No |
| URD_SH005 (LCA/EOSRD) | *NMNAT1* c.709C>T; p.(Arg237Cys) | *NMNAT1* (AR) | c.-57+21C>T | No |
| OGI3582 (ESCS) | *NR2E3* c.119-2A>C | *NR2E3* (AR) | c.1100+1124G>A | Yes |
| OGI335 (USH1) | *PCDH15* c.3964del; p.(Asp1322Ilefs\*39) | *PCDH15* (AR) | c.2751+11585A>G | Yes |
| OGI1440 (RP) | *PDE6B* c.1580T>C; p.(Leu527Pro) | *PDE6B* (AR) | c.1923_1969delinsTCTGGG; p.(Asn643Glyfs*29) | No |
| OGI773 (RP) | *PDE6B* c.1923_1969delinsTCTGGG; p.(Asn643Glyfs\*29) | *PDE6B* (AR) | 3' UTR and downstream deletion (7.5 kb) | Yes |
| URD_GH008 (MD) | *RP1* c.5797C>T; p.(Arg1933\*) | *RP1* (AR) | c.4052_4053ins328; p.(Tyr1352Alafs*9) | No |
| URD_SH001 (CRD) | *RP1* c.4196del; p.(Cys1399Leufs\*5) | *RP1* (AR) | c.4052_4053ins328; p.(Tyr1352Alafs*9) | No |
| IR_GH0099 (LCA/EOSRD) | *RPGRIP1* 11-20 duplication (19.5 kb) | *RPGRIP1* (AR) | c.1612-219G>T | Yes |
| IR_GH0100 (LCA/EOSRD) | *RPGRIP1* c.3565_3571del; p.(Arg1189Glyfs\*7) | *RPGRIP1* (AR) | c.1612-219G>T | Yes |
| URD_GH009 (Optic nerve disorder) | *SACS* c.7272C>A; p.(Cys2424\*) | *SACS* (AR) | c.11319_11321del; p.(Arg3774del) | No |
| URD_GH005 (LCA/EOSRD) | *SCLT1* c.1631A>G; p.(Lys544Arg) | *SCLT1* (AR) | exon 3-10 duplication (76.5 kb) | No |
| URD_GH033 (RP) | *SCLT1* c.1631A>G; p.(Lys544Arg) | *SCLT1* (AR) | c.290+2732A>G | Yes |
| OGI295 (MD, microcephaly, developmental delay) | *TUBGCP4* c.1597-11A>G | *TUBGCP4* (AR) | c.1746G>T; p.(Leu582=) | No |
| OGI1476 (RP) | *USH2A* c.9424G>T; p.(Gly3142\*) | *USH2A* (AR) | c.13335_13347del13insCTTG; p.(Glu4445_Ser4449delinsAspLeu) | No |
| OGI2133 (RP) | *USH2A* c.1841-2A>G | *USH2A* (AR) | c.6971C>T; p.(Thr2324Ile) | No |
| OGI2292 (RP) | *USH2A* c.9921T>G; p.(Cys3307Trp) | *USH2A* (AR) | exon 62-63 tandem duplication (38.2 kb) | Yes |
| OGI2599 (RP) | *USH2A* c.2299del; p.(Glu767Serfs\*71) | *USH2A* (AR) | c.8682-654C>G | Yes |
| **Diagnosis in another genes (n = 17)** |  |  |  |  |
| OGI2692 (USH4) | *PEX1* c.3693_3696del; p.(Gln1231Hisfs\*3) | *ARSG* (AR) | c.1004C>T; p.(Thr335Met)<br>exon 6 deletion (4.1 kb) | Yes |
| OGI2355 (RP) | *PDE6A* c.2506+1G>A | *BBS10* (AR) | c.271dup; p.(Cys91Leufs*5)<br>c.-80dup | No |
| OGI2030 (RP, unknown syndromic status) | *SLC7A14* c.118G>A; p.(Gly40Arg) | *BBS9* (AR)<sup>a</sup> | c.1537+3A>G<br>c.1790-7770A>G | Yes |
| URD_GH072 (RP) | *CRB1* c.1576C>T; p.(Arg526\*) | *CDK9* (AR) | c.862G>A; p.(Ala288Thr) (hom) | No |
| OGI203 (RP) | *USH2A* c.14519T>C; p.(Leu4840Pro) | *COQ8B* (AR) | c.490+1del<br>c.995del; p.(Leu332Argfs*7) | No |
| IR_GH0098 (RP) | *EYS* c.6571+6T>A | *IMPG1* (AD)<sup>a</sup> | c.311A>C; p.(Glu104Ala) | No |
| OGI2730 (RP) | *USH2A* c.3692G>A; p.(Ser1231Asn) | *IMPG1* (AD)<sup>a</sup> | c.1841G>C; p.(Arg614Pro) | No |
| OGI499 (RP) | *MAK* c.1195_1196del; p.(Thr399Tyrfs\*7) | *MERTK* (AR) | c.345C>G; p.(Cys115Trp)<br>upstream & exon 1 deletion (10.8 kb) | Yes |
| OGI1486 (RP) | *PCARE* c.148del; p.(Cys50Alafs\*43) | *PDE6B* (AR) | c.1712C>T; p.(Thr571Met)<br>c.1923_1969delinsTCTGGG; p.(Asn643Glyfs*29) | No |
| OGI1786 (MD) | *NMNAT1* c.514G>T; p.(Glu172\*) | *PROM1* (AD) | c.2110C>T; p.(Arg704Cys) | No |
| OGI1575 (CRD) | *EYS* c.7868G>A; p.(Gly2623Glu) | *RPGR* (XL) | c.2218G>T; p.(Glu740*) | No |
| OGI3487 (RP) | *EYS* c.2137+1G>A | *RPGR* (XL) | c.2405_2406del; p.(Glu802Glyfs*32) | No |
| OGI1000 (RP) | *BBS4* c.616dup; p.(Thr206Asnfs\*18) | *SNRNP200* (AD) | c.6037C>T; p.(Arg2013Cys) | No |
| OGI1851 (LCA/EOSRD) | *CEP290* exon 9-12 deletion (4.4 kb) | *SNRNP200* (AD) | c.1873G>A; p.(Gly625Ser) | No |
| OGI1653 (RP) | *PDE6B* c.192G>C; p.(Gln64His) | *TMEM216* (AR) | c.-69G>T (hom) | No |
| OGI1683 (RP) | *ROM1* c.165G>A; p.(Trp55\*) | *TMEM216* (AR) | c.-69G>T (hom) | No |
| OGI1295 (MD, seizures) | *ABCA4* c.2588G>C; p.(Gly863Ala) | *TPP1* (AR)<sup>a</sup> | c.622C>T; p.(Arg208*)<br>c.1287C>A; p.(Phe429Leu) | No |
| **Reclassified inheritance (n=1)** |  |  |  |  |
| IR_GH0038 (OCA) | *SLC45A2* c.220T>C; p.(Trp74Arg)<sup>b</sup> | *SLC45A2* (AD) | No other variant in *SLC45A2* | No |

GS required: variant class not detectable by exome sequencing (deep intronic variants, SVs spanning fewer than 3 exons, and non-coding SVs). "No" indicates variants detectable by reanalysis of existing data or by current exome designs; the reason each was missed is given in Supplemental Table 1.
□Candidate (tier 3) diagnosis based on a variant of uncertain significance.
<sup>b</sup>The heterozygous SLC45A2 c.220T>C; p.(Trp74Arg) variant was shown experimentally to act in a dominant-negative manner, and its segregation in the family was consistent with autosomal dominant inheritance (PMID: 41705770).
Abbreviations: AD, autosomal dominant; AR, autosomal recessive; CRD, cone-rod dystrophy; ESCS, enhanced S-cone syndrome; GS, genome sequencing; hom, homozygous; LCA/EOSRD, Leber congenital amaurosis/early-onset severe retinal dystrophy; MD, macular dystrophy; NCL, neuronal ceroid lipofuscinosis; OCA, oculocutaneous albinism; RP, retinitis pigmentosa; STGD, Stargardt disease; SV, structural variant; USH1, Usher syndrome type 1; USH4, Usher syndrome type 4; UTR, Untranslated region; XL, X-linked.

### Unique capabilities of genome sequencing

The 103 new genetic diagnoses included: coding or exon-intron boundary variants (n=47, 45.6%), SVs (n=26, 25.2%) including one mitochondrial SV and complex or copy-neutral SVs (n=2), deep intronic variants (n=15, 14.6%), regulatory variants (n=10, 9.7%), mitochondrial variants (n=3, 2.9%), and variants in the non-coding snRNA genes *RNU4-2* and *RNU6-8* (n=2, 1.9%)^40^ (Figure 1c). One third of diagnoses (34/103, 33.0%) could only have been made by GS due to the involvement of deep intronic variants, non-coding RNA genes and GS-unique SVs.

### Structural variants

GS identified a total of 28 causative SVs in 27 probands, comprising deletions (DEL; n=19), duplications (DUP; n=5), inversions (INV; n=1), insertions (INS; n=2), and a complex inversion-deletion (CPX:INVdel; n=1) (Figure 2 & Supplemental Table 3). Eighteen of the 28 causative SV variants (64.3%) involved events spanning fewer than 3 exons, affecting non-coding regulatory regions, or representing copy-neutral rearrangements – structural variant classes that are below the detection threshold of standard exome-based CNV analysis and thus eluded prior investigations (Supplemental Figure 5-6). Recurrently affected genes included *EYS* (n=5), *CRX* (n=4), and *RP1* (n=2; mobile element insertions, MEI). Two probands harbored complex SVs or copy-neutral inversions on the X chromosome, undetectable by exome sequencing. A choroideremia case carried a large inversion-deletion encompassing the 15-exon *CHM* gene (chrX:85883331_91637578inv 91637579_91673941del), where exons 1-12 and 5.5Mb upstream of *CHM* were inverted, and a further 36kb upstream of the gene was deleted. An RP case carried an inversion with a breakpoint in *RP2* intron 3 (chrX:46,235,433–46,862,503, ∼627 kb) resulting in a gene disruption (Figure 3). One proband carried a large mitochondrial deletion (m.6230_14129del, ∼7,900 bp, 16.07% heteroplasmy), resulting in chronic progressive external ophthalmoplegia (Supplemental Figure 7). Notably, three regulatory SVs in *EYS* and one upstream deletion in *CHST6* were identified (Supplemental Figure 8), demonstrating the importance of GS for detecting non-coding SVs invisible to ES. Of note are also four cases with heterozygous null *CRX* alleles (whole gene or >85% coding region deletions), who presented with late-onset cone, cone-rod, or macular dystrophies, diagnosed between the third and sixth decades of life (Supplemental Tables 1 & 3). No clinically relevant pathogenic repeat expansions were detected in the cohort.

**Figure 2.**
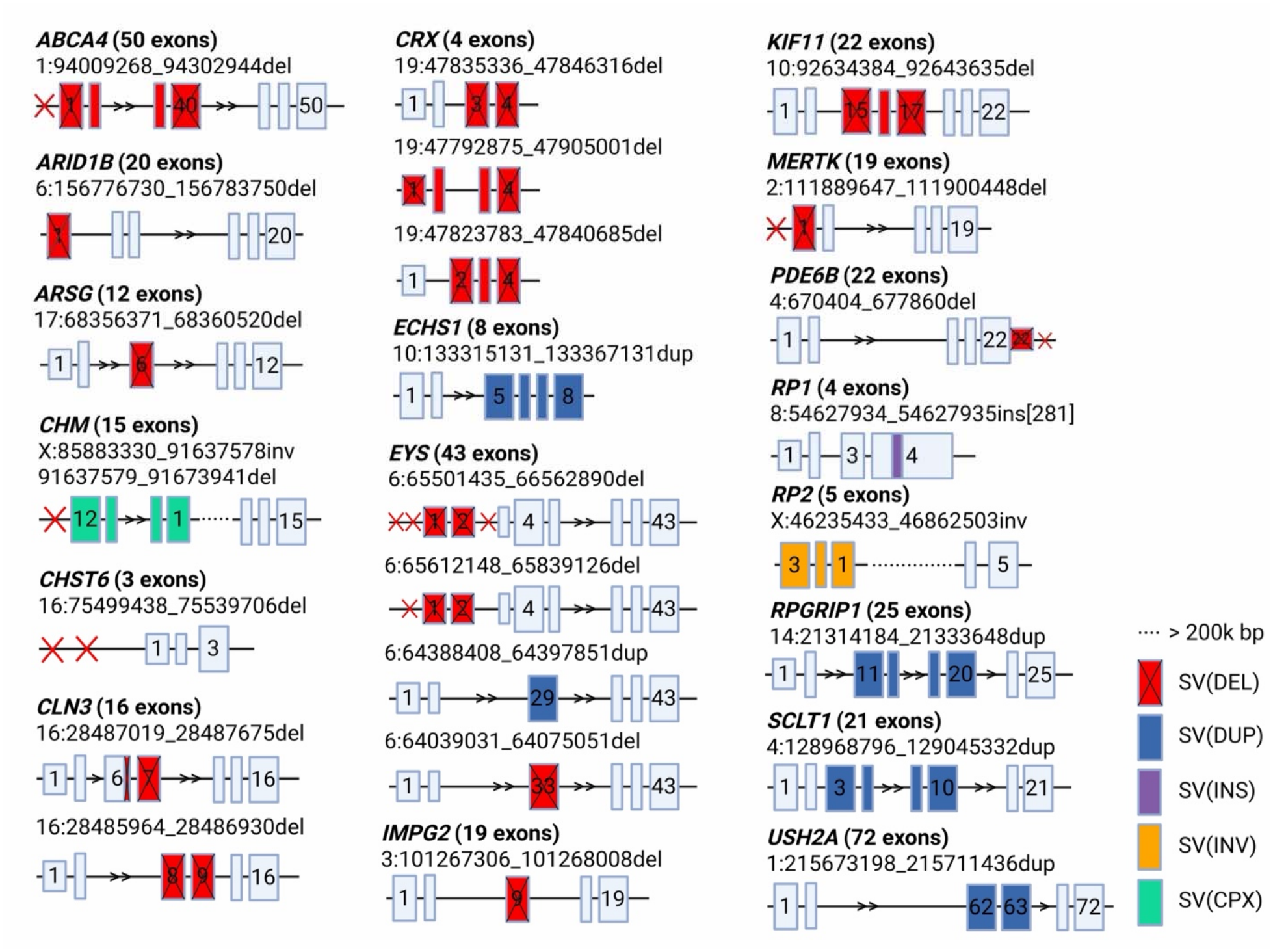
Schematic representation of unique pathogenic structural variants (SV) identified by genome sequencing. Each gene is depicted as a linear exon map drawn to relative scale, with the gene name and total exon count shown above. Individual exons are represented as boxes and numbered; smaller boxes indicate non-coding exons, and arrows indicate intervening intronic sequences. Dotted lines denote intronic intervals exceeding 200 kilobases (>200 kb). SV are color-coded according to type: deletions [SV(DEL); red boxes with cross mark], duplications [SV(DUP); dark blue boxes], insertions [SV(INS); purple boxes], inversions [SV(INV); orange boxes] and complex SV [SV(CPX); green boxes]. Upstream or non-coding deletions that do not directly involve annotated exons are indicated by red cross marks (X).

**Figure 3.**
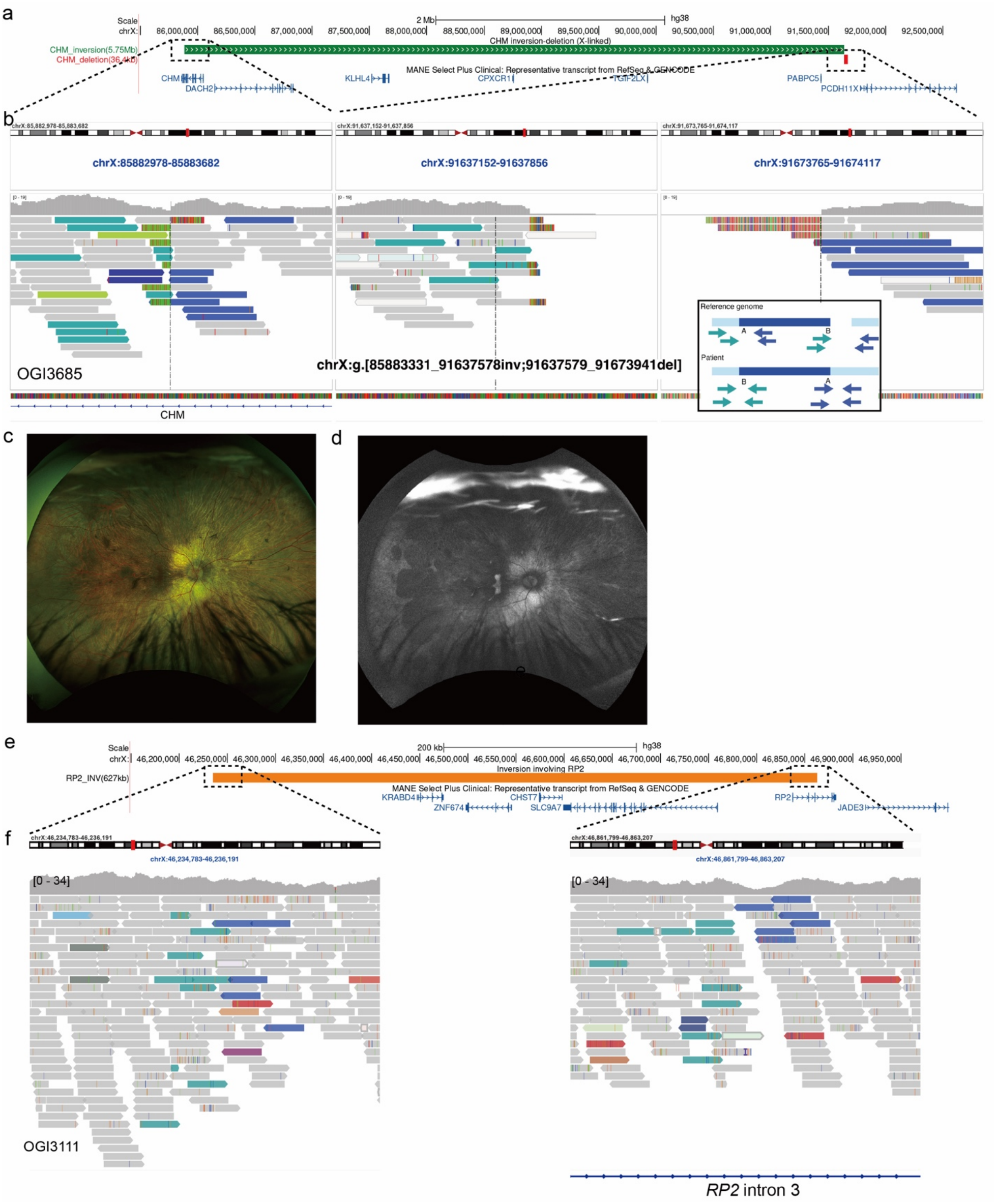
Structural rearrangements causing choroideremia and X-linked retinitis pigmentosa: a large inversion-deletion disrupting *CHM* and a copy-neutral inversion disrupting *RP2*. **(a, b)** UCSC Genome Browser and Integrative Genomics Viewer (IGV) split-screen views depicting the genomic landscape of the *CHM* inverted-deletion (OGI3685). Three tracks are overlaid: the inversion components [*CHM*_inversion, green; chrX:85,883,331–91,637,578, ∼5.75 Mb] and the hemizygous deletion component [*CHM*_deletion, red; chrX:91,637,579–91,673,941, ∼36.4 kb]. **(c, d)** Color fundus photograph and widefield fundus autofluorescence image demonstrating the characteristic appearance of advanced choroideremia: diffuse, scalloped atrophy of the retinal pigment epithelium and choroid with visible underlying choroidal vessels and a central island of relatively preserved macular tissue. **(e, f)** UCSC Genome Browser view and IGV split-screen views depicting the *RP2* copy-neutral inversion (OGI3111). The inversion spans intron 3 of the *RP2* gene and extends into the intergenic region, encompassing portions of the *ZNF674*, *SLC9A7*, and *CHST7* loci

### Variants leading to aberrant pre-mRNA splicing

Fifteen probands (14.6% of diagnoses) had a molecular diagnosis or likely diagnosis involving deep intronic variants; three carried non-canonical splice site variants in a 5’ regulatory intron and five additional ones carried non-canonical or exonic splicing variants, all of which were single-nucleotide variants (SNVs) predicted to weaken the existing splice site and/or create an aberrant one in 18 genes (Supplemental Table 4). Deep intronic variants were identified in 12 distinct genes, with *FRMD7* being the most frequently affected (n=3, all in X-linked infantile nystagmus probands), followed by *RPGRIP1* (n=2). Other genes harboring deep intronic variants included *ADGRV1*, *BBS9*, *CEP290*, *CFAP410*, *EYS*, *NR2E3*, *PCDH15*, *PRPH2*, *SCLT1*, and *USH2A*, some of which were previously reported and validated.^41–46^ Splicing consequences of *ADGRV1* (c.5443+731C>G), *CEP290* (c.1190-1636A>G), *PCDH15* (c.2751+11585A>G), *PRPH2* (c.829-2267C>T), and *RPGRIP1* (c.1612-219G>T) were validated by minigene assay or amplicon RNA sequencing (Figure 4 & Supplemental Figures 9-13). In one proband, the disease was caused by two elusive variants: a deep intronic c.1612-219G>T variant and a tandem duplication of *RPGRIP1* exons 11-20 (Figure 4). Notably, one proband (OGI295) with maculopathy, microcephaly, and developmental delay carried two variants in *TUBGCP4* leading to aberrant splicing. The c.1746G>T; p.(Leu582=) variant was reported previously to lead to a partial in-frame exon 16 skipping, resulting in an unstable protein,^47^ and has been classified as pathogenic/likely pathogenic in ClinVar. The novel c.1597-11A>G variant identified in this study leads to a complete in-frame exon 15 skipping p.(Val533_Pro577del) in a mini-gene assay (Supplemental Figure 12).

**Figure 4.**
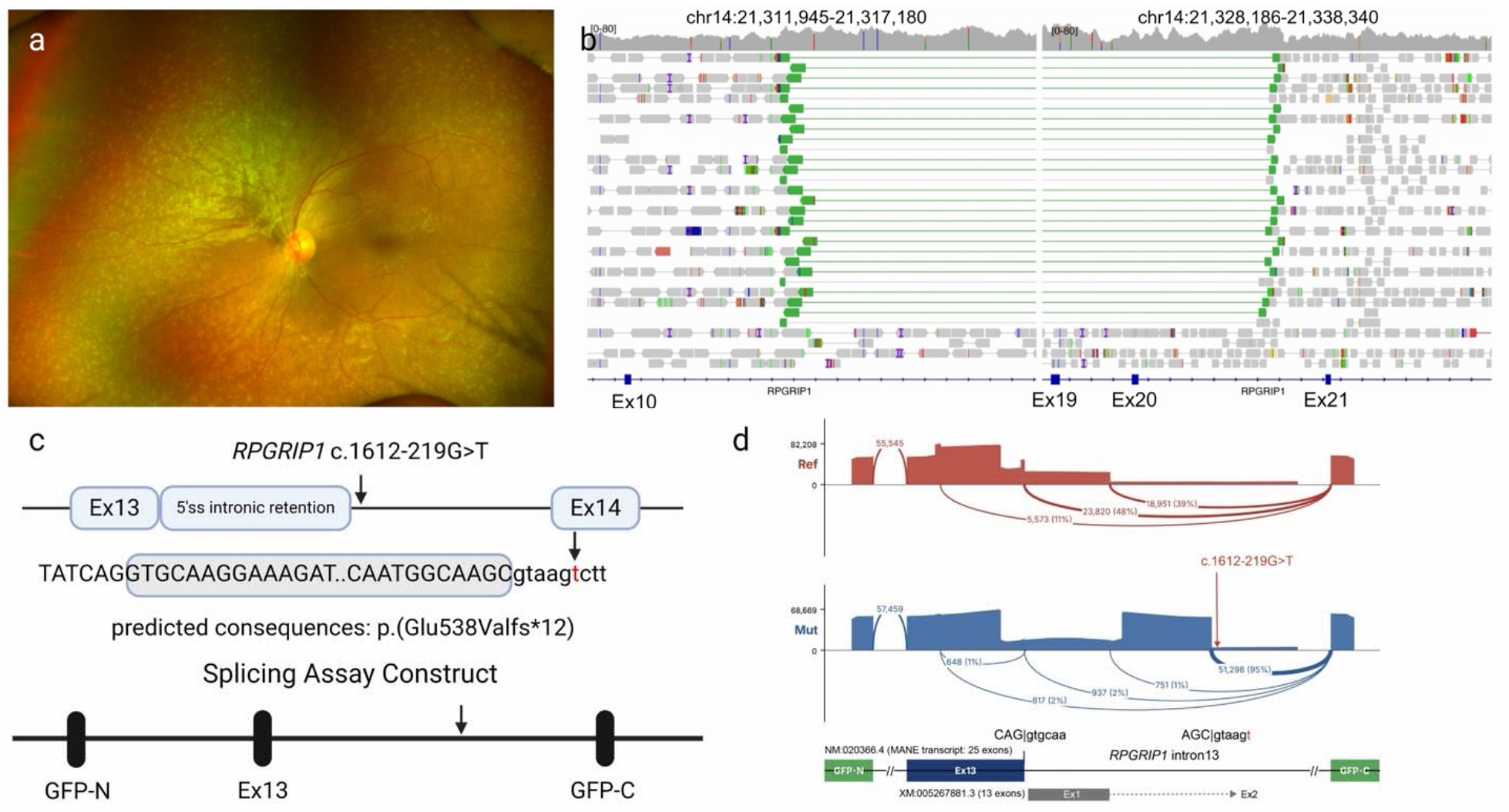
Clinical, genomic, and functional splicing evidence for biallelic *RPGRIP1* variants including a deep intronic variant and exon 11–20 duplication. **(a)** Wide-field fundus photograph of the proband showing findings consistent with retinal dystrophy, including attenuated retinal vasculature and diffuse granular mottling changes extending to the mid-peripheral retina. **(b)** Genome sequencing (GS) read alignments (IGV view) at the *RPGRIP1* locus supporting a tandem duplication spanning exons 11–20. **(c)** Schematic of the deep intronic variant *RPGRIP1* c.1612-219G>T in intron 13. The variant changes position +6 of a pre-existing intronic donor site from G to T, creating a consensus donor (gtaagt) 227 bp downstream of the exon 13 donor. The predicted consequence at the protein level is a frameshift, p.(Glu538Valfs*12). Below, the minigene construct: *RPGRIP1* exon 13 with the 5′ part of intron 13 containing the variant, cloned between the GFP-N and GFP-C exons. **(d)** Sashimi plots of minigene amplicon sequencing for the reference (Ref, red) and variant (Mut, blue) constructs; arcs show junction read counts and the percentage of reads spliced to GFP-C. In Ref, the weak exon 13 donor was used in only 48% of reads, with alternative donors at −102 bp (11%) and +104 bp (39%). The c.1612-219G>T variant, at position +6 of an intronic donor, shifted 95% of splicing to this site, extending exon 13 by 227 bp and predicting p.(Glu538Valfs*12).

### Reasons for missed diagnosis after exome/panel sequencing

To understand the added value of GS, we classified the reasons for the 103 diagnoses after ES and panel sequencing (Figure 1d-e, Supplemental Table 1). One third (n=34, 33.0%) required GS, as described above. Sixteen cases (15.5%) involved variants covered by current exome design but missed by older ES technology or gene panel design: poorly captured regions (n=3, 2.9%), regulatory variants (n=10, 9.7%) (Supplemental Figure 14), and genes absent from the panel employed (n=3, 2.9%). The remaining 53 cases (51.5%) were present in the original data and could have been found by reanalysis. Variant misinterpretation was the most common reason (n=24, 23.3%). It included incorrectly filtered hypomorphic variants (n=4), mis-annotated multi-nucleotide variants (n=3, e.g. *USH2A* c.13335_13347delinsCTTG, p.(Glu4445_Ser4449delinsAspLeu) Supplemental Figure 15), synonymous and missense variants affecting splicing (n=3), non-canonical splicing variants (n=2), variants in the dominant genes dismissed due to incomplete penetrance (n=2), a novel mode of inheritance in a known gene (n=1), and other interpretation errors (n=9) e.g. *RS1* c.647T>C; p.(Leu216Pro) in a proband whose late-stage X-linked retinoschisis mimicked RP (Supplemental Figure 16). The other reanalysis-detectable diagnoses involved genes recognized as disease genes after prior testing (n=9, 8.7%, e.g. homozygous *CDK9* c.862G>A; p.(Ala288Thr), Supplemental Figure 17), previously reported VUS that were later reclassified as likely pathogenic (n=3), or that remain VUS but occur together with a pathogenic allele (n=2), candidate (tier 3) diagnoses based on rare VUS (n=4), missed SVs (n=8, 7.8%) and mitochondrial variants (n=3, 2.9%).

### Candidate novel mode of inheritance

In family OGI707, the heterozygous *IMPG2* variant c.3011A>T; p.(Asp1004Val) segregated with RP across three generations, even though variants in this gene are most often associated with autosomal recessive RP and autosomal dominant vitelliform macular dystrophy.^48,49^ All five affected individuals who were tested carried the variant, and an unaffected sibling of two of them (III.2) did not (Supplemental Figure 18). The proband’s father had reported night blindness but was unavailable for testing. The proband (II.1, in her 70s) had advanced RP, with widespread bone-spicule pigmentation, diffuse loss of fundus autofluorescence, and severe outer retinal thinning. Her daughter (III.1, in her 50s) had milder disease, with mid-peripheral patchy chorioretinal atrophy and relatively preserved outer retinal layers. Both showed remaining autofluorescence in the macula, and the daughter (III.1) had an unusual lattice-like pattern in the peripheral autofluorescence. On full-field ERG, both had absent rod responses and reduced, delayed cone responses in both eyes, compatible with RP. In the absence of functional data, the c.3011A>T; p.(Asp1004Val) variant was classified as a VUS, and therefore it remains a candidate diagnostic variant (Supplemental Table 1-2).

## Discussion

In this study, of 213 probands with inherited eye diseases without molecular diagnosis following prior ES or targeted panel testing, GS solved 48.4% of cases (103/213), including 4.2% candidate diagnoses. This diagnostic yield was significantly higher in probands with a previously identified monoallelic variant (60.0% vs. 40.6%). One-third of diagnoses required GS, involving deep intronic variants, small, non-coding or copy-neutral SVs, snRNA genes, and a large mitochondrial deletion. The remaining two-thirds involved variants that had been missed or misinterpreted in prior sequencing, or that current exome designs now capture. Diagnostic failure after ES is attributable not only to technical limitations but also to analytical and interpretive gaps.

Our diagnostic yield exceeds the 21-40% reported for GS in previously unresolved rare Mendelian disorder cohorts^2^ and IRD GS studies.^1,8^ This is likely due to two factors. First, the cohort was enriched for probands with a single known pathogenic variant (40%), in whom yield was highest. Second, the clinician-driven cohort-level SV analysis integrated clinical expertise, in-depth review by a multidisciplinary team of clinical geneticists and genetic counsellors, and functional validations of regulatory, non-canonical, or deep intronic variants. This approach enabled re-interpretation of previously dismissed variants (n=24), re-evaluation of previously reported VUS (n=9), and new diagnoses based on recently described disease genes (n=9), missed SVs (n=8), and mitochondrial variants (n=3). A further 16 involved regulatory or poorly captured regions that current exome kits cover (Supplemental Figure 14). These findings align with growing evidence that systematic reanalysis of existing sequencing data can substantially improve diagnostic yield before escalation to GS.^50–52^

This is well illustrated by the heterozygous *CRX* deletions, which removed all or most of the coding sequence in four probands who had late-onset cone, cone-rod, or macular dystrophy diagnosed between the third and sixth decades. The phenotype was consistent with the milder, later-onset disease reported for *CRX* alleles that cause haploinsufficiency.^53^ Three of these deletions were detectable in prior exome data but were not considered diagnostic, because heterozygous *CRX* loss of function was not yet an established cause of disease at the time of testing. Two probands shared identical breakpoints, suggesting a recurrent or founder event. *CRX* dosage should therefore be part of routine CNV review in late-onset macular and cone disease.

Among GS-specific findings, a major strength of the present study was SV detection with a cohort-level joint calling with GATK-SV, integrating evidence from five SV callers (Manta, Wham, SCRAMble, GATK-gCNV and cn.MOPS)^32–36^ at both the sample level and the cohort level, allowing cohort allele frequency estimation and substantially reducing the burden of rare or novel SV prioritization. It also resolved rearrangements that standard pipelines filter out or misclassify: a large inversion-deletion disrupting *CHM* and a copy-neutral inversion resulting in disruption of *RP2* in intron 3. Furthermore, a large mitochondrial deletion (m.6230_14129del, 7,900 bp, 16.07% heteroplasmy) was identified using mitoSAlt and validated by visual inspection in Integrative Genomics Viewer, illustrating the utility of GS for both nuclear and mitochondrial SV analysis.

Splice-altering variants were the other major class of GS-dependent findings. Fifteen probands carried deep intronic variants that only GS could detect, and in other cases the splicing effect of a near-exon or exonic variant was not evident from its annotation. In the *TUBGCP4* case, both alleles caused in-frame skipping of adjacent exons. The c.1746G>T; p.(Leu582=) variant was previously shown to cause partial exon 16 skipping,^47^ and the c.1597-11A>G is a novel intronic variant that abolished inclusion of the in-frame exon 15 in our minigene assay. Neither would pass standard filters for protein-altering or canonical splice variants. Finally, two probands with dominant RP carried variants in the snRNA genes *RNU4-2* and *RNU6-8,* recently associated with non-syndromic RP.^40^ These genes lie outside exome capture designs and are absent from most diagnostic panels; the *RNU6* paralogs are also multi-copy, which complicates short-read mapping. Variants in U4/U6 snRNA genes may account for ∼1.4% of non-syndromic RP,^40^ while distinct *RNU4-2* variants cause a frequent neurodevelopmental disorder.^54,55^ These findings further support including non-coding RNA genes in GS-based IRD analysis.

Our study also adds evidence for recently described gene–disease associations. A homozygous *CDK9* c.862G>A; p.(Ala288Thr) variant in a proband (URD_GH072) with isolated retinal dystrophy supports the recently reported non-syndromic retinal phenotype.^56^ This contrasts with the first report of *CDK9* variants as a cause of a multiple-malformation syndrome with retinal dystrophy mimicking the CHARGE syndrome.^57^ At this point, the phenotype-genotype correlations are not clear, as the c.862G>A; p.(Ala288Thr) allele has also been reported in syndromic cases.^57^ A homozygous *CFAP20* c.301C>T; p.(Arg101Cys) variant identified in a case with non-syndromic RP further supports this ciliary gene as a cause of IRD.^7,58^ *CFAP20* (Cilia and Flagella Associated Protein 20) encodes a highly conserved axonemal protein involved in ciliary structure and function and biallelic variants in this gene have recently been associated with syndromic or non-syndromic retinal dystrophy.^7,58,59^ The heterozygous *IMPG2* c.3011A>T; p.(Asp1004Val) missense variant segregated with RP in five affected relatives across three generations. Biallelic *IMPG2* variants cause recessive RP with early macular involvement, whereas monoallelic variants have been linked mainly to a milder vitelliform maculopathy.^48,49^ To our knowledge, panretinal degeneration with absent rod ERGs has not been described in heterozygous carriers.

Functional studies and additional families will be needed to establish whether some *IMPG2* missense alleles act dominantly.

For patients with a monoallelic variant, our data suggest that the yield of GS depends on the gene involved. Second alleles in *EYS* were found only by GS, largely as non-coding or small SVs, whereas in *ABCA4* they were coding hypomorphic variants that reinterpretation of existing data could have identified. Moreover, about one third of monoallelic probands were ultimately diagnosed in another gene, often with dominant or X-linked inheritance. Therefore, a single variant in a recessive gene should not be assumed to be causal. Given the small numbers per gene, these observations require confirmation in larger cohorts.

Our study has several limitations. It was a retrospective, referral-based multicenter study, enriched in monoallelic cases, and therefore the diagnostic yield may not generalize to unselected cohorts. Segregation analysis was not uniformly performed across all diagnosed cases due to limited availability of parental or familial DNA and some families were lost to follow-up. Splicing effects were assessed mainly with minigene assays rather than patient-derived RNA and most missense VUS were classified based on *in silico* predictions and published literature, without experimental evidence of pathogenicity. Short-read GS also has limited sensitivity for SVs in repetitive regions and for some complex rearrangements, which long-read sequencing may resolve in the remaining unsolved cases.

In summary, a comprehensive GS analysis that combined cohort-level SV calling, mitochondrial and splicing analysis with clinician-led interpretation achieved a molecular diagnosis in approximately 48% of previously unresolved cases. One-third of diagnoses involved truly GS-unique variants undetectable by ES, confirming the clinical utility of GS. The fact that two-thirds of diagnoses could have been reached by systematic reanalysis of exome data supports structured reanalysis after a negative exome, followed by GS for patients who remain unsolved. The continued development of machine learning-based variant prioritization tools, population-scale SV reference databases, and long-read sequencing technologies hold promise for further increasing diagnostic rates in currently unsolved inherited eye diseases.

## Declaration of generative AI and AI-assisted technologies in the manuscript preparation process

During the preparation of this work, the author(s) used Claude Opus 5.5 for English editing, error checking, and code of RNA-seq visualization. The author(s) reviewed and edited the output and take full responsibility for the content of the article.

## Data Availability

De-identified data from the Korean cohort are available upon reasonable request and the requestor will be required to complete an institutional Data Use Agreement. De-identified data from the US cohort are deposited in dbGap (phs001272 and phs002459).

## Ethics Declaration

The research protocol was approved by research ethics boards at Mass Eye and Ear (MGB IRB#: 2019P001098) and the Institutional Review Board of Severance Hospital (3-2024-0420). The sample numbers presented in the study are de-identified and are not known to anyone besides the research team.

## Acknowledgements

We are grateful to the patients (and their families) who participated in this study at Mass Eye and Ear and Severance Hospital.

## Funding

This study was funded by grants from the National Eye Institute [R01EY035717 (K.M.B.), R01EY012910 (E.A.P.), and P30EY014104 (MEE core support)], the Foundation Fighting Blindness (BR-GE-0725-0917-MEE, K.M.B.), Iraty Award 2023 (K.M.B.), Lions Foundation (K.M.B.), Research to Prevent Blindness Unrestricted Grant (K.M.B.), the Curing Kids Foundation (K.M.B.) the National Research Foundation of Korea grant funded by the Korean government (MSIT) (grant No. 2020R1C1C1007965) (J.H.), a grant of the Korean ARPA-H Project through the Korea Health Industry Development Institute (KHIDI), funded by the Ministry of Health & Welfare, Republic of Korea (grant number: RS-2025-25455885 and RS-2025-25459065) (S.H.B., and I.J.), Yonsei-SCL research grant of Yonsei University College of Medicine (6-2024-0149) (S.H.B.).The funders had no role in the study design, data collection, analysis, interpretation, manuscript writing or decision to submit the manuscript for publication.

## Author Contributions

Conceptualization: J.H., E.A.P, K.M.B.; Data Curation: J.H., E.M.P., M.E.W., R.S., J.S.B.; Formal analysis: J.H., H.S., D.W., S-T.L.; Funding acquisition: J.H., S.H.B., E.A.P., K.M.B.; Investigation: H.S., D.W., S-T.L., R.S., A.M., J.R., M.L; Methodology: J.H., K.M.B.; Resources: J.L., I.J., Y.S., Y.J.K., C.S.L., S.S.K., S.H.B., U.S.K., M.G., R.M.H., J.C., E.A.P; Supervision: K.M.B.; Validation: M.E.W., R.S., K.M.B.; Visualization: J.H., M.E.W., R.S., K.M.B; Writing-original draft: J.H., K.M.B.; Writing-review and editing: J.H., K.M.B. All authors reviewed and approved the final manuscript.

## Additional Information

The online version of this article contains supplemental material, which is available to authorized users.

## Conflict of Interest

The authors have no conflicts of interest related to this work.

## Notes

### Competing Interest Statement

The authors have declared no competing interest.

### Author Declarations

research ethics boards at the Mass Eye and Ear (MGB IRB#: 2019P001098) Institutional review board of Severance Hospital (3-2024-0420)

