## Supplemental Materials for "Genome sequencing identifies deep intronic and complex structural variants in inherited eye diseases"

**Supplemental Tables and Figures**

[Supplemental Methods	1](#_TocSupp001)

[Supplemental Table 1. Causal, likely causal and candidate (tier 3) variants identified in 103 patients with inherited eye diseases, and the reason each diagnosis was missed by prior testing.	5](#_TocSupp002)

[Supplemental Table 2. In silico predictions and minor allele frequency of novel missense variants	12](#_TocSupp003)

[Supplemental Table 3. Causative structural variants (n = 28) in 27 patients, with ACMG/ClinGen copy-number scores and supporting evidence.	13](#_TocSupp004)

[Supplemental Table 4. Variants affecting pre-mRNA splicing (23 variants in 23 patients): deep intronic, non-canonical splice site and exonic variants, with in silico predictions and functional evidence.	14](#_TocSupp005)

[Supplemental Figure 1. Schematic diagram of the next-generation sequencing analysis workflow.	16](#_TocSupp006)

[Supplemental Figure 2. The ACMG/AMP ClinGen SVI guidelines for *SNRNP200* c.1873G>A:p.(Gly625Ser) using MutLand visualization and evidence-based scoring.	17](#_TocSupp007)

[Supplemental Figure 3. Structural variant (SV) counts from GATK-SV pipeline quality control.	18](#_TocSupp008)

[Supplemental Figure 4. Inferred genetic ancestry using gnomAD genetic ancestry principal component analysis loadings and random forest classifier.	19](#_TocSupp009)

[Supplemental Figure 5. Identification of a pathogenic *EYS* non-coding exon 1–2 deletion as the second allele in a patient with autosomal recessive retinitis pigmentosa.	20](#_TocSupp010)

[Supplemental Figure 6. Identification of a *KIF11* exon 15–17 deletion in a patient with familial exudative vitreoretinopathy, microcephaly, and mild intellectual disability.	21](#_TocSupp011)

[Supplemental Figure 7. Large mitochondrial deletion (m.6230_14129del) identified by mitoSAlt in a patient with chronic progressive external ophthalmoplegia.	22](#_TocSupp012)

[Supplemental Figure 8. Identification of an upstream structural variant in *CHST6* in a patient with macular corneal dystrophy.	23](#_TocSupp013)

[Supplemental Figure 9. Clinical findings and functional validation of the *PRPH2* deep intronic variant c.829-2267C>T.	24](#_TocSupp014)

[Supplemental Figure 10. Minigene splicing assay validation of the *CEP290* deep intronic variant c.1190-1636A>G.	25](#_TocSupp015)

[Supplemental Figure 11. Minigene splicing assay validation of the *ADGRV1* deep intronic variant c.5443+731C>G.	26](#_TocSupp016)

[Supplemental Figure 12. Minigene splicing assay shows that *TUBGCP4* c.1597-11A>G causes skipping of exon 15.	27](#_TocSupp017)

[Supplemental Figure 13. Minigene splicing assay shows that the deep intronic *PCDH15* variant c.2751+11585A>G strengthens inclusion of a 71-bp cryptic exon.	28](#_TocSupp018)

[Supplemental Figure 14. Coverage comparison between older and modern exome capture designs at clinically relevant non-coding regions.	29](#_TocSupp019)

[Supplemental Figure 15. Misinterpretation of a multi-nucleotide variant (MNV) in *USH2A* leading to an initially missed diagnosis.	30](#_TocSupp020)

[Supplemental Figure 16. Delayed diagnosis of X-linked retinoschisis due to atypical late-stage presentation mimicking retinitis pigmentosa.	31](#_TocSupp021)

[Supplemental Figure 17. Molecular re-interpretation enabled by literature update: a case of biallelic *CDK9* variants identified as a novel cause of retinal dystrophy.	32](#_TocSupp022)

[Supplemental Figure 18. Autosomal dominant retinitis pigmentosa segregating with the heterozygous *IMPG2* variant c.3011A>T; p.(Asp1004Val) in family OGI707.	33](#_TocSupp023)

[References	34](#_TocSupp024)

Supplemental Methods

**Sequencing and data analysis**

GS was performed by Ocular Genomics Institute, Mass Eye and Ear, Mass General Brigham (Boston, MA), Department of Laboratory Medicine, Yonsei University College of Medicine (Seoul, South Korea), Theragen Inc., and Macrogen Inc., (Seoul, South Korea). The library preparations were conducted either Illumina DNA Prep or Illumina DNA PCR-free Prep was accomplished using Illumina HiSeq or NovaSeq 6000 platform, and sequenced to a mean target coverage of 30x. GS data process through DRAGEN-GATK4 pipeline.

The field programmable gate array (FPGA) Illumina DRAGEN (v4.0.3) or software version dragmapper (v1.3.0) were used for mapping reads to the alt-mask human genome build 38 (GRCh38). MarkduplicateSpark and DragSTRmodels step was performed, and the pipeline generated single sample gVCFs with Genome Analysis Toolkit (GATK) Haplotypecaller (v.4.4.0.0) with dragen mode. Single nucleotide variants (SNVs) and insertions/deletions (indels) were jointly called using GenomicsDBimport. Default filters were applied to SNV and indel calling using the GATK Variant Quality Score Recalibration (VQSR) approach. Annotation was performed using Variant Effect Predictor (VEP) by Broad Institute hail team, and SNV and small indel variants were uploaded into seqr (https://seqr.broadinstitute.org).^1^ Mitochondrial DNA (mtDNA) single nucleotide and small indel variants were jointly called using Haplotypecaller and were uploaded into seqr with autosomal variants. Large mtDNA deletions were called by MitoSAlt (v1.1.1). STRipy package (https://gitlab.com/andreassh/stripy-pipeline) v2.5 using ExpansionHunter v5.0.0 and REViewer (v0.2.7) were used to call known disease-associated tandem repeat expansion (TREs).

Structural variant (SV) discovery and genotyping was performed with GATK-SV (v0.28.4-beta): an ensemble SV detection tools, which was deployed on the Terra platform (<https://terra.bio>). GATK-SV cohort mode discovers, genotypes, and resolves the diverse classes of SVs that can be captured from GS data, including balanced and unbalanced CNVs, inversions, insertions, translocations, and a spectrum of complex SVs. Briefly, GATK-SV maximizes sensitivity by harmonizing five algorithms, then adjudicating and re-genotyping SVs from raw read evidence. All individuals were grouped into batches based on: their dosage bias score (a metric that quantifies the non-uniformity of coverage for a given GS sample), sex, family status, PCR status, and cohort assignment. After reviewing whole genome dosage (WGD) scores and manual inspection of coverage in Integrative Genomics Viewer (IGV, Broad Institute), 13 samples are considered to be poor quality or insufficient coverage for assessing read depth algorithms due to technical issues during library preparation. These 13 individuals were excluded from GATK-SV cohort-mode analysis, and SVs were called in these samples using only paired-end (PE) and split-read (SR) evidence (Manta and Wham), without read-depth-based callers. Then, based on WGD scores, we divided into two batches (total n= 201, WGD below zero: PCR negative GS, WGD above zero: PCR positive GS). One of these 201 individuals was excluded after SV analysis because the sample was from a family that included only unaffected individuals, leaving 200 individuals analyzed with all SV evidence types; together with the 13 individuals analyzed with PE/SR evidence only, SV calls were evaluated in 213 individuals. GATK-SV considers all SV evidence available from GS, including discordant PE or SR crossing a breakpoint, and normalized read-depth (RD) or B-allele frequencies. Each CRAM file is processed with five algorithms, which currently include two PE/SR algorithms (Manta, Wham),^2,3^ two RD algorithms (cnMOPS and GATK-gCNV)^4,5^ and a mobile element algorithm, SCRAMble.^6^ SV discovery generated five algorithm-specific VCFs per individual that were used as input for GATK-SV, which was run in cohort mode. The GATK-SV pipeline is organized into modules that harmonize predicted SVs across all input algorithms, reduce false positives, resolve overlapping SVs with disparate copy number, identifies complex variants (e.g., inversions flanked by one or more copy number variants [CNVs]), and provides cohort-wide SV VCF for inherited eye diseases Ocular Genomics Institute, Mass Eye Ear, Boston, MA and Severance Hospital, South Korea cohorts, respectively, that was used as input for all downstream analysis. Further details of the GATK-SV methods can be found in Collins et al. 2020.^7^

To evaluate for tandem repeat expansion (TREs), we run STRipy package v2.5 (<https://gitlab.com/andreassh/stripy-pipeline>) on GS samples to genotype 60 known disease- associated tandem repeats.^8^ STRipy package uses ExpansionHunter v5 and REViewer simultaneously to generate variant calling and tandem repeat read visualization. In inherited eye diseases, cone dystrophy is associated with *ATXN7* pathogenic tandem repeats and Fuchs endothelial corneal dystrophy is associated with *TCF4* pathogenic tandem repeats. To identify candidate pathogenic expansions in these genes, we evaluate individuals with the most-expanded genotypes for each locus, comparing them to the pathogenic threshold and population frequencies for this locus in gnomAD tandem repeats resources. We also evaluate genotype qualities based on reviewing read visualization.

To evaluate mtDNA SNVs and indels, autosomal SNVs and small indels calling using DRAGEN-GATK4 pipeline with Haplotypecaller was used, and we add mitochondrial regions into interval list to generate joint-called GenomicsDB. Although a low heteroplasmic level (less than 10-20%) of mitochondrial variant could be missed using Haplotypecaller, GATK-Mutect2 followed by the gnomAD-mitochondrial pipeline^9^ was not used because low heteroplasmic levels of mitochondrial variants are usually not associated with Mendelian phenotype. Then, to identify candidate variants, we search for “confirmed’ variants listed in MITOMAP and pathogenic or likely pathogenic (P/LP) variants listed in ClinVar. We finally review all mitochondrial variants of uncertain significance (VUS) reported in ClinVar and/or with “reported” status in MITOMAP, in addition to unreported variants with pathogenic in silico prediction based on mtDNA-specifications of the American College of Medical Genetics and Genomics/Association for Molecular Pathology (ACMG/AMP) guidelines (APOGEE ≥ 0.5 for missense variants; MitoTIP > 12.66 plus HmtVar ≥ 0.35 for tRNA variants, that are absent at high heteroplasmy level (≥ 80%) or homoplasmy (≥ 95%) in reference databases (gnomAD v3 and HelixMTdb).^9,10^

**Variant annotation and filtering**

Joint-called VCF files were uploaded to the seqr online variant search platform and annotated using the Variant Effect Predictor (VEP). This annotation pipeline incorporates a comprehensive set of in silico prediction tools, including AlphaGenome, AlphaMissense, BayesDel, CADD, REVEL, SpliceAI, and VEST, alongside ClinVar classification data, seqr Global Allele Counts, gnomAD v4.1, and TOPMed minor allele frequencies. The platform enables efficient variant searching and filtering through a web-based interface, supporting analysis at both the individual sample level and the entire cohort level.

Variants were filtered based on gnomAD v4.1 total minor allele frequency (MAF) thresholds according to the inheritance mode of each gene: MAF < 0.005 for autosomal recessive (AR) genes, MAF < 0.001 for X-linked genes, and MAF < 0.0001 for autosomal dominant (AD) genes. Variants previously classified as Pathogenic or Likely Pathogenic in ClinVar were prioritized for review. High-impact variants, including loss-of-function variants (e.g., nonsense, frameshift, and start-loss variants) and canonical splice site variants, were subsequently prioritized for evaluation. Additional variants were identified by filtering for a CADD score ≥ 20, and those variants were further evaluated using AlphaMissense, CADD, REVEL, and VEST4 scores. The AlphaGenome Variant Impact (AVI) and BayesDel_noAF scores were calculated manually for each variant, as these scores were not available in the automated annotation pipeline.^11^ In cases where a single heterozygous variant (one hit) was identified in ABCA4 or in any other AR gene with one strong candidate variant, manual inspection was performed in seqr to search for a potential second hidden variant. For this purpose, the MAF threshold was relaxed to 0.1 to include all variants in the gene of interest, allowing identification of common hypomorphic variants that may have been excluded in the initial filtering step.^12^ For non-coding variants, splicing variants were filtered using a SpliceAI score threshold of ≥ 0.15.^13,14^ For mitochondrial SNVs, gnomAD allele frequency filtering is not currently supported in seqr; therefore, variants were filtered using seqr Global Allele Count (AC), retaining variants with an AC ≤ 100. The seqr Global AC reflect all observed occurrences of a variant across all callsets loaded in seqr. While not all sites may be captured, an upper bound for the total allele number (AN) can be estimated based on the total number of samples loaded in seqr for each genome build: 25,144 for genome sequencing.

Structural variant (SV) calling was performed using the GATK-SV pipeline, applied exclusively to probands and executed through a joint calling workspace. The resulting single joint-called VCF file was annotated using AnnotSV v3.4.1.^15^ Variants were subsequently filtered against an inherited eye disease gene set, and SVs observed in five or more families were excluded from further analysis to remove likely common or artifactual variants. Initial review was focused on variants classified as AnnotSV class 3 (0.89 to -0.89 points, variant of uncertain significance), class 4,(0.90 to 0.98 points, likely pathogenic) and class 5 (≥ 0.99 points, pathogenic), while variants with a class designation of NA were subject to manual review for the detection of complex structural variants. All candidate SVs identified through this pipeline were visually inspected in IGV using BAM files to assess the likelihood of false positives and to confirm variant authenticity.

**Relatedness test**

Relatedness was calculated with hail KING method.^16^ Kinship coefficients (ϕ) were used to infer degrees of relatedness: ϕ>0.45 indicated duplicate samples or monozygotic twins, 0.177≤ϕ≤0.45 indicated first-degree relatives, and 0.0883≤ϕ<0.177 indicated second-degree relatives.

**Sex determination using Hail**

The process of imputing sex was the same as the method used for gnomAD v3.1. We used a rough F-stat cutoff of 0.5 to split samples into the XX and XY categories. The relative X and Y ploidy are normalized based on chr20 coverage. The XX and XY normalized cutoff values for gnomAD v3.1 were 1) XY: normalized X coverage < 1.29 & 0.1 < normalized Y coverage < 1.16 and 2) XX: 1.45 < normalized X coverage < 2.4 & normalized Y coverage < 0.1. No aneuploidies were detected except one patient (OGI1165 proband, a known Trisomy X patient).

**Inferring genetic ancestry using Hail**

For ancestry imputation, we computed principal components (PCs) on high-quality bi-allelic autosomal SNVs in multinational inherited retinal diseases cohorts using the gnomAD v3 method (https://github.com/broadinstitute/gnomad_qc/blob/main/gnomad_qc/example_notebooks/ancestry_classification_using_gnomad_rf.ipynb). The sample score from this projection are input into the gnomAD v3 random forest model and an ancestry assigned to all samples for which probability of that ancestry is > 90%. All samples that do not meet the 90% thresholds are assigned as others.

Supplemental Table 1. Causal, likely causal and candidate (tier 3) variants identified in 103 patients with inherited eye diseases, and the reason each diagnosis was missed by prior testing.

| **Patient ID**  **(Diagnosis, sex)** | **Gene**  **(transcript)** | **Genomic coordinates (hg38)** | **Variant** | **Zyg** | **CADD** | **SpliceAI** | **gnomAD^a^** | **ACMG** | **Segregation & phase^b^** | **Previously reported^c^** | **Reason missed by prior testing^d^** |
| --- | --- | --- | --- | --- | --- | --- | --- | --- | --- | --- | --- |
| **Causal and likely causal variants (n = 94 patients)** | | | | | | | | | | | |
| OGI1573  (STGD, F) | *ABCA4*  (NM_000350.3) | 1:94083375-CA-C  1:94062587-C-T | c.834del; p.(Asp279Ilefs*21)  c.1927G>A; p.(Val643Met) | het  het | 23.9  26.1 | 0  0 | 2/1612892  1446/1614030 | P  LP | NA | Reported  Reported | Reanalysis: misinterpretation, hypomorphic variant filtered out |
| OGI1907  (CRD, M) | *ABCA4*  (NM_000350.3) | 1:94063250-A-G  1:94043413-G-A  1:94008251-C-T | cis[c.1622T>C; p.(Leu541Pro);  c.3113C>T; p.(Ala1038Val)]  c.5882G>A; p.(Gly1961Glu) | het  het  het | 25.6  21.8  26.2 | 0  0  0 | 210/1614014  2983/1614144  5498/1614012 | P  LP  LP | gnomAD  phasing | Reported  Reported  Reported | Reanalysis: misinterpretation, hypomorphic variant filtered out |
| OGI3591  (STGD, F) | *ABCA4*  (NM_000350.3) | 1:94021340-G-A  1:94010911-T-A | c.4918C>T; p.(Arg1640Trp)  c.5603A>T; p.(Asn1868Ile) | het  het | 28.8  23.3 | 0  0 | 87/1614098  90059/1613960 | P  LP | gnomAD  phasing | Reported  Reported | Reanalysis: misinterpretation, hypomorphic variant filtered out |
| OGI655  (STGD, F) | *ABCA4*  (NM_000350.3) | 1:94010911-T-A  1:94009268_94302944del | c.5603A>T; p.(Asn1868Ile)  exon 1-40 del | hemi  het | 23.3  NA | 0  NA | 90059/1613960  Not found | LP  P | BAF | Reported  Novel | Reanalysis: misinterpretation, hypomorphic variant filtered out |
| OGI1341  (RP, M) | *ADGRV1*  (NM_032119.4) | 5:90753705-CA-C  5:90676940-C-G | c.11256del; p.(Gly3753Valfs*13)  c.5443+731C>G | het  het | 23  1.46 | 0.01  0.98 | 1/1613644  2/152142 | P  LP | NA | Novel  Novel | GS only: deep intronic variant |
| OGI1506  (Syndromic RP, F) | *ALPK1*  (NM_025144.4) | 4:112427580-C-T | c.710C>T; p.(Thr237Met) | het | 22.8 | 0.01 | 1/1613644 | LP | - | Reported | Reanalysis: gene–disease association published after testing |
| URD_GH055  (Syndromic optic atrophy, F) | *ARID1B*  (NM_001374828.1) | 6:156776730_156783750del | exon 1 del | het | NA | NA | Not found | LP | - | Novel | GS only: SV not detectable by ES |
| OGI1387  (USH4, F) | *ARSG*  (NM_001267727.2) | 17:68356738-C-T | c.638C>T; p.(Pro213Leu) | hom | 24.5 | 0.02 | 11/1614064 | LP | - | Reported | Reanalysis: VUS reclassified as LP |
| OGI2692  (USH4, M) | *ARSG*  (NM_001267727.2) | 17:68385085-C-T  17:68356371_68360520del | c.1004C>T; p.(Thr335Met)  exon 6 del | het  het | 27.1  NA | 0.12  NA | 103/1613904  3/126092 | LP  VUS | NA | Reported  Novel | GS only: SV not detectable by ES |
| OGI2355  (RP, F) | *BBS10*  (NM_024685.4) | 12:76347713-C-CA  12:76348437-C-CG | c.271dup; p.(Cys91Leufs*5)  c.-80dup | het  het | 28.8  17.1 | 0.07  0 | 1494/1610606  20/1507328 | P  LP | NA | Reported  Reported | Modern ES: regulatory variant |
| URD_GH072  (RP, M) | *CDK9*  (NM_001261.4) | 9:127789286-G-A | c.862G>A; p.(Ala288Thr) | hom | 27.6 | 0 | 37/1613812 | LP | - | Reported | Reanalysis: gene–disease association published after testing |
| IR_SH0006  (LCA/EOSRD, M) | *CEP290*  (NM_025114.4) | 12:88068657-A-T | c.6012-12T>A | hom | 22.7 | 0.95 | 33/1587620 | P | - | Reported | Reanalysis: misinterpretation, non-canonical splice variant |
| OGI3581  (LCA/EOSRD, F) | *CEP290*  (NM_025114.4) | 12:88093902-TA-T  12:88122802-T-C | c.3176del; p.(Ile1059Lysfs*6)  c.1190-1636A>G | het  het | 32  6.62 | 0.01  0.69 | Not found  Not found | P  LP | - | Reported  Novel | GS only: deep intronic variant |
| OGI3585  (RP, M) | *CFAP20*  (NM_013242.3) | 16:58115433-G-A | c.301C>T; p.(Arg101Cys) | hom | 34 | 0 | 16/1614218 | LP | - | Novel | Reanalysis: gene–disease association published after testing |
| OGI1446  (CRD, M) | *CFAP410*  (NM_004928.3) | 21:44339122-A-G  21:44332942-T-C | c.73T>C; p.(Cys25Arg)  c.373+91A>G | het  het | 26.2  0.255 | 0  0.89 | 1/1444296  Not found | LP  LP | Sanger | Patient reported PMID:  39516462 | GS only: deep intronic variant |
| OGI3685  (Choroideremia, M) | *CHM*  (NM_000390.4) | X:85883330_91637578inv91637579_91673941del | exon 1-12 inversion_deletion | hemi | NA | NA | Not found | LP | - | Novel | GS only: SV not detectable by ES |
| URD_GH086  (Corneal dystrophy, M) | *CHST6*  (NM_021615.5) | 16:75479009-C-T  16:75499438_75539706del | c.820G>A; p.(Glu274Lys)  CHST6 upstream del | het  het | 28.2  NA | 0  NA | 8/1611662  47/125794 | P  VUS | NA | Reported  Reported | GS only: SV not detectable by ES |
| OGI1885  (Likely NCL, F) | *CLN3*  (NM_001042432.2) | 16:28487019_28487675del  16:28485964_28486930del | Partial exon 6 and full exon 7 del  exon 8-9 del | het  het | NA  NA | NA  NA | Not found  157/126032 | LP  P | Sequence read-based | Reported  Reported | GS only: SV not detectable by ES |
| URD_GH016  (RP, F) | *CNGB1*  (NM_001297.5) | 16:57964482-C-G  16:57917280-G-A | c.217+5G>C  c.2154C>T; p.(Gly718=) | het  het | 21.6  14.6 | 0.9  0.98 | 31/1614064  124/1613584 | LP  LP | Sanger | Patient reported PMID:  38819824 | Reanalysis: misinterpretation, exonic variant affecting splicing |
| OGI203  (RP, F) | *COQ8B*  (NM_024876.4) | 19:40705323-AC-A  19:40700349-CA-C | c.490+1del  c.995del; p.(Leu332Argfs*7) | het  het | 26.3  31 | 0.99  0 | 36/1590606  123/1614070 | P  P | gnomAD  phasing | Novel  Novel | Reanalysis: gene–disease association published after testing |
| OGI4144  (CD, M) | *CRX*  (NM_000554.6) | 19:47835336_47846316del | exon 3-4 del | het | NA | NA | Not found | LP | - | Reported | GS only: SV not detectable by ES |
| OGI1082  (MD, F) | *CRX*  (NM_000554.6) | 19:47792875_47905001del | whole gene del | het | NA | NA | 4/125016 | P | - | Reported | Reanalysis: SV detectable by ES CNV analysis |
| OGI1178  (CD, F) | *CRX*  (NM_000554.6) | 19:47792875_47905001del | whole gene del | het | NA | NA | 4/125016 | P | - | Reported | Reanalysis: SV detectable by ES CNV analysis |
| OGI656  (CRD, F) | *CRX*  (NM_000554.6) | 19:47823783_47840685del | exon 2-4 del | het | NA | NA | Not found | P | - | Reported | Reanalysis: SV detectable by ES CNV analysis |
| IR_GH0089  (LCA/EOSRD, F) | *DYNC2H1*  (NM_001080463.2) | 11:103147888-G-C  11:103192117-G-C | c.2818+1G>C  c.7561G>C; p.(Asp2521His) | het  het | 33  29.1 | 0.99  0 | 1/1569640  Not found | P  LP | Sanger | Patient reported PMID:  33755199 | Reanalysis: gene–disease association published after testing |
| URD_GH060  (Syndromic optic atrophy, F) | *ECHS1*  (NM_004092.4) | 10:133362880-G-T  10:133315131_133367131dup | c.861C>A; p.(Phe287Leu)  exon 5-8 dup | het  het | 28.6  **NA** | 0  NA | Not found  Not found | LP  VUS | NA | Novel  Novel | Reanalysis: SV detectable by ES CNV analysis |
| IR_GH0097  (RP, F) | *EYS*  (NM_001142800.2) | 6:64081870-C-T  6:65501435_66562890del | c.6557G>A; p.(Gly2186Glu)  exon 1-2 del | het  het | 23.2  NA | 0.01  NA | 23/1532154  Not found | LP  LP | MLPA  Sanger | Patient reported  PMID: 42777796 | GS only: SV not detectable by ES |
| OGI1304  (RP, F) | *EYS*  (NM_001142800.2) | 6:63762478-C-T  6:64388408_64397851dup | c.8054G>A; p.(Gly2685Glu)  exon 29 dup | het  het | 24.3  NA | 0.01  NA | 142/1549818  Not found | LP  VUS | NA | Reported  Reported | GS only: SV not detectable by ES |
| OGI2045  (RP, F) | *EYS*  (NM_001142800.2) | 6:64591510-CAGCTATA-C  6:64039031_64075051del | c.4350_4356del; p.(Ile1451Profs*3)  exon 33 del | het  het | 28.8  NA | 0.01  NA | 147/1551180  4/126092 | P  LP | NA | Reported  Reported | GS only: SV not detectable by ES |
| OGI475  (RP, M) | *EYS*  (NM_001142800.2) | 6:64822812-A-T  6:64994291-C-A | c.3003T>A; p.(Cys1001*)  c.2259+3291G>T | het  het | 35  3.54 | 0  0.95 | 36/1548920  1/152054 | P  P | NA | Reported  Reported | GS only: deep intronic variant |
| URD_GH058  (RP, F) | *EYS*  (NM_001142800.2) | 6:64912597-C-T  6:65612148_65839126del | c.2528G>A; p.(Gly843Glu)  exon 1-2 del | het  het | 23.9  NA | 0.04  NA | 383/1551158  Not found | LP  LP | NA | Patient reported  PMID: 42777796 | GS only: SV not detectable by ES |
| URD_GH069  (RP, M) | *EYS*  (NM_001142800.2) | 6:64902445-G-T  6:65501435_66562890del | c.2697C>A; p.(Cys899*)  exon 1-2 del | het  het | 35  NA | 0.3  NA | 1/1533116  Not found | P  LP | NA | Patient reported  PMID: 42777796 | GS only: SV not detectable by ES |
| URD_GH037  (syndromic INS, F) | *FRMD5*  (NM_032892.5) | 15:43883791-G-T | c.1047C>A; p.(Ser349Arg) | het | 23.1 | 0.02 | Not found | P | de novo | Novel | Reanalysis: gene–disease association published after testing |
| IR_GH0143  (INS, M) | *FRMD7*  (NM_194277.3) | X:132087402-T-C | c.383-1368A>G | hemi | 9.1 | 0.19 | Not found | LP | Sanger | Patient reported PMID:  35762937 | GS only: deep intronic variant |
| IR_GH0173  (INS, M) | *FRMD7*  (NM_194277.3) | X:132097203-A-T | c.284+63T>A | hemi | 8.88 | 0.6 | Not found | LP | Sanger | Patient reported PMID:  35762937 | GS only: deep intronic variant |
| URD_GH079  (INS, M) | *FRMD7*  (NM_194277.3) | X:132097203-A-T | c.284+63T>A | hemi | 8.88 | 0.6 | Not found | LP | Sanger | Patient reported PMID:  35762937 | GS only: deep intronic variant |
| URD_GH068  (syndromic OCA, M) | *HPS6*  (NM_024747.6) | 10:102066552-G-GC  10:102067512-C-T | c.1083dup; p.(Gly362Argfs*5)  c.2038C>T; p.(Gln680*) | het  het | 26.5  36 | 0  0 | 18/1614190  18/1613766 | P  P | gnomAD  phasing | Reported  Reported | Modern ES: gene absent from prior panel |
| OGI2131  (RP, F) | *IMPG2*  (NM_016247.4) | 3:101243615-G-A  3:101267306_101268008del | c.2716C>T; p.(Arg906*)  exon 9 del | het  het | 36  NA | 0  NA | 35/1613634  Not found | P  VUS | NA | Reported  Novel | GS only: SV not detectable by ES |
| URD_GH028  (FEVR, F) | *KIF11*  (NM_004523.4) | 10:92634384_92643635del | exon 15-17 del | het | NA | NA | Not found | LP | - | Novel | Reanalysis: SV detectable by ES CNV analysis |
| OGI499  (RP, M) | *MERTK*  (NM_006343.3) | 2:111929403-C-G  2:111889647_111900448del | c.345C>G; p.(Cys115Trp)  exon 1 del | het  het | 23.1  NA | 0  NA | 42/1613944  Not found | LP  LP | NA | Reported  Novel | GS only: SV not detectable by ES |
| URD_GH051  (IN, F) | *MTSS2*  (NM_138383.3) | 16:70663910-G-A | c.2011C>T; p.(Arg671Trp) | het | 24.2 | 0 | 2/1549794 | P | - | Reported | Reanalysis: gene–disease association published after testing |
| URD_GH025  (RP, M) | *MT-ATP6*  (ENSG00000198899) | M:8993-T-G | m.8993T>G; p.(Leu156Arg)  (het-p: 73%) | het-p | NA^e^ | NA | Not found | LP | - | Patient reported  PMID: 38819824 | Reanalysis: mitochondrial variant |
| URD_GH076  (Optic atrophy, F) | *MT-ND6*  (ENSG00000198695) | M:14459-G-A | m.14459G>A; p.(Ala72Val)  (hom-p) | hom-p | NA^e^ | NA | 1/56432  (het-p: 16.7%) | P | Sanger | Reported | Reanalysis: mitochondrial variant |
| URD_GH056  (CPEO, F) | *Multiple genes* | M:6230_14129del | m.6230_14129del (size: 7900bp)  (het-p: 16.07%) | het-p | NA | NA | Not found | LP | - | Reported | GS only: SV not detectable by ES |
| URD_SH002  (Syndromic optic atrophy, M) | *NBAS*  (NM_015909.4) | 2:15379697-GA-G  2:15238671-G-A | c.3494del; p.(Val1165Serfs*31)  c.5740C>T; p.(Arg1914Cys) | het  het | 32  27.7 | 0  0 | Not found  11/1592052 | P  LP | ES | Patient reported PMID:  34110364 | Reanalysis: gene–disease association published after testing |
| URD_SH004  (LCA/EOSRD, F) | *NMNAT1*  (NM_022787.4) | 1:9982570-C-T  1:9943536-C-T | c.709C>T; p.(Arg237Cys)  c.-57+21C>T | het  het | 27.4  4.84 | 0  0 | 78/1614152  1/152330 | P  VUS | Trio GS | Reported  Reported | Modern ES: regulatory variant |
| URD_SH005  (LCA/EOSRD, M) | *NMNAT1*  (NM_022787.4) | 1:9982570-C-T  1:9943536-C-T | c.709C>T; p.(Arg237Cys)  c.-57+21C>T | het  het | 27.4  4.84 | 0  0 | 78/1614152  1/152330 | P  VUS | Trio GS | Reported  Reported | Modern ES: regulatory variant |
| OGI3582  (ESCS, F) | *NR2E3*  (NM_014249.4) | 15:71811481-A-C  15:71815241-G-A | c.119-2A>C  c.1100+1124G>A | het  het | 23.9  0.216 | 0.95  0.65 | 1026/1555058  2/152194 | P  LP | - | Reported  Reported | GS only: deep intronic variant |
| IR_SH0028  (FH, F) | *PAX6*  (NM_001368894.2) | 11:31802732-C-G | c.113G>C; p.(Arg38Pro) | het | 29.5 | 0 | Not found | P | Sanger | Patient reported PMID:  29145603 | Reanalysis: misinterpretation, incomplete penetrance |
| URD_GH090  (Aniridia, F) | *PAX6*  (NM_001368894.2) | 11:31810830-TTA-T | c.-133_-132del | het | 17.44 | 0.01 | Not found | LP | Sanger | Patient reported PMID:  32920601 | Modern ES: regulatory variant |
| URD_GH091  (Aniridia, F) | *PAX6*  (NM_001368894.2) | 11:31802826-C-A | c.19G>T; p.(Gly7*) | het | 36 | 0.01 | Not found | P | - | Reported | Reanalysis: misinterpretation, other |
| URD_GH092  (Aniridia, F) | *PAX6*  (NM_001368894.2) | 11:31806844-C-T | c.-52+5G>A | het | 22.9 | 0.56 | Not found | LP | - | Patient reported PMID:  32920601 | Modern ES: regulatory variant |
| OGI1440  (RP, M) | *PDE6B*  (NM_000283.4) | 4:660579-T-C  4:663772_663818delinsTCTGGG | c.1580T>C; p.(Leu527Pro)  c.1923_1969delinsTCTGGG; p.(Asn643Glyfs*29) | het  het | 28.9  34 | 0  0.48 | 72/1613706  111/1611678 | LP  P | gnomAD  phasing | Reported  Reported | Reanalysis: misinterpretation, multi-nucleotide variant |
| OGI1486  (RP, M) | *PDE6B*  (NM_000283.4) | 4:662231-C-T  4:663772_663818delinsTCTGGG | c.1712C>T; p.(Thr571Met)  c.1923_1969delinsTCTGGG; p.(Asn643Glyfs*29) | het  het | 22.9  34 | 0  0.48 | 12/1550100  111/1611678 | P  P | NA | Reported  Reported | Reanalysis: misinterpretation, multi-nucleotide variant |
| OGI773  (RP, F) | *PDE6B*  (NM_000283.4) | 4:663772_663818delinsTCTGGG  4:670404_677860del | c.1923_1969delinsTCTGGG; p.(Asn643Glyfs*29)  3’UTR (partial exon 22) and downstream del | het  het | 34  NA | 0.48  NA | 111/1611678  Not found | P  VUS | Trio GS | Patient reported PMID:  36376065 | GS only: SV not detectable by ES^†^ |
| URD_GH074  (MD, M) | *PRDM13*  (NM_021620.4) | 6:99598926-G-A | chr6:g.99598926G>A | het | 4.38 | NA | Not found | LP | Sanger | Patient reported PMID:  38601016 | Modern ES: regulatory variant |
| OGI1786  (MD, F) | *PROM1*  (NM_006017.3) | 4:15987683-G-A | c.2110C>T; p.(Arg704Cys) | het | 21.3 | 0.04 | 8/1611294 | LP | - | Reported | Reanalysis: misinterpretation, other |
| OGI1332  (RP, F) | *PRPF31*  (NM_015629.4) | 19:54124558-G-C | c.757G>C; p.(Gly253Arg) | het | 27 | 0 | Not found | P | - | Reported | Reanalysis: misinterpretation, incomplete penetrance |
| OGI1490  (RP, F) | *PRPF8*  (NM_006445.4) | 17:1653571-ACTT-A | c.6337_6339del; p.(Lys2113del) | het | 21.2 | 0 | Not found | LP | - | Reported | Reanalysis: misinterpretation, other |
| OGI1870  (RP, M) | *PRPF8*  (NM_006445.4) | 17:1651123-T-C | c.6838A>G; p.(Asn2280Asp) | het | 30 | 0 | Not found | LP | - | Reported | Reanalysis: misinterpretation, other |
| OGI1474  (RP, M) | *PRPH2*  (NM_000322.5) | 6:42721913-T-C | c.422A>G; p.(Tyr141Cys) | het | 29.4 | 0 | 1/1614174 | P | - | Reported | Reanalysis: misinterpretation, other |
| URD_GH057  (RP, M) | *PRPH2*  (NM_000322.5) | 6:42700774-G-A | c.829-2267C>T | het | 2.29 | 0.36 | Not found | LP | - | Novel | GS only: deep intronic variant |
| OGI2166  (RP, F) | *RNU4-2*  (NR_003137.2) | 12:120291848-A-G | n.56T>C | het | 19.08 | 0.02 | Not found | P | - | Patient reported PMID:  41513982 | GS only: snRNA gene variant |
| OGI1547  (RP, F) | *RNU6-8*  (NR_104088.1) | 14:32203214-T-TC | n.55_56insG | het | 11.59 | 0 | Not found | P | - | Patient reported PMID:  41513982 | GS only: snRNA gene variant |
| URD_GH008  (MD, F) | *RP1*  (NM_006269.2) | 8:54629679-C-T  8:54627934_54627935ins[281] | c.5797C>T; p.(Arg1933*)  c.4052_4053ins328; p.(Tyr1352Alafs*9) | het  het | 36  NA | 0  NA | 237/1613452  1/125906 | P  P | Sanger | Patient  reported  PMID:  34183725 | Reanalysis: mobile element insertion |
| URD_SH001  (CRD, M) | *RP1*  (NM_006269.2) | 8:54628077-TG-T  8:54627934_54627935ins[281] | c.4196del; p.(Cys1399Leufs*5)  c.4052_4053ins328; p.(Tyr1352Alafs*9) | het  het | 21.2  NA | 0  NA | 7/1614054  1/125906 | P  P | Sanger | Patient reported PMID:  34183725 | Reanalysis: mobile element insertion |
| IR_GH0002  (LCA/EOSRD, M) | *RP2*  (NM_006915.3) | X:46853712-CT-C | c.340del; p.(Cys114Alafs*42) | hemi | 25.8 | 0 | Not found | P | - | Patient reported PMID:  31972715 | Modern ES: gene absent from prior panel |
| OGI3111  (RP, F) | *RP2*  (NM_006915.3) | X:46235433_46862503inv | exon 1-3 inv | hemi | NA | NA | Not found | LP | Trio GS | Novel | GS only: SV not detectable by ES (copy-neutral inversion) |
| OGI1575  (CRD, F) | *RPGR*  (NM_001034853.2) | X:38286781-C-A | c.2218G>T; p.(Glu740*) | het | 33 | 0 | Not found | P | - | Reported | Reanalysis: misinterpretation, other |
| OGI2075  (RP, M) | *RPGR*  (NM_001034853.2) | X:38321027-C-T | c.310G>A; p.(Glu104Lys) | hemi | 34 | 0.94 | Not found | P | - | Patient reported PMID:  34906470 | Reanalysis: misinterpretation, exonic variant affecting splicing |
| OGI3487  (RP, F) | *RPGR*  (NM_001034853.2) | X:38286592-CCT-C | c.2405_2406del; p.(Glu802Glyfs*32) | het | 18.92 | 0.05 | 4/1109434 | P | - | Reported | Modern ES: poorly captured region (repetitive) |
| OGI585  (RP, M) | *RPGR*  (NM_001034853.2) | X:38286761-TTC-T | c.2236_2237del; p.(Glu746Argfs*23) | hemi | 23.3 | 0 | 5/1156656 | P | - | Reported | Modern ES: poorly captured region (repetitive) |
| IR_GH0099  (LCA/EOSRD, M) | *RPGRIP1*  (NM_020366.4) | 14:21314184_21333648dup  14:21321635-G-T | exon 11-20 dup  c.1612-219G>T | het  het | NA  3.48 | NA  0.34 | Not found  3/1014200 | LP  LP | BAF | Novel  Novel | GS only: deep intronic variant^†^ |
| IR_GH0100  (LCA/EOSRD, F) | *RPGRIP1*  (NM_020366.4) | 14:21345139-CAAGGCCG-C  14:21321635-G-T | c.3565_3571del; p.(Arg1189Glyfs*7)  c.1612-219G>T | het  het | 28.8  3.48 | 0.01  0.34 | 7/1613294  3/1014200 | P  LP | NA | Reported  Novel | GS only: deep intronic variant |
| URD_GH053  (RP, M) | *RS1*  (NM_000330.4) | X:18642032-A-G | c.647T>C; p.(Leu216Pro) | hemi | 28.6 | 0 | Not found | P | - | Reported | Reanalysis: misinterpretation, other |
| URD_GH009  (Optic nerve disorder, M) | *SACS*  (NM_014363.6) | 13:23336604-G-T  13:23332554-CCTT-C | c.7272C>A; p.(Cys2424*)  c.11319_11321del; p.(Arg3774del) | het  het | 36  17.92 | 0  0 | Not found  5/1613908 | P  VUS | NA | Patient reported PMID:  34162189 | Reanalysis: misinterpretation, other |
| URD_GH005  (LCA/EOSRD, F) | *SCLT1*  (NM_144643.4) | 4:128942997-T-C  4:128968796_129045332dup | c.1631A>G; p.(Lys544Arg)  exon 3-10 dup | het  het | 35  NA | 0.95  NA | 32/1602268  Not found | P  VUS | BAF | Patient reported PMID:  41963357 | Reanalysis: SV detectable by ES CNV analysis |
| URD_GH033  (RP, M) | *SCLT1*  (NM_144643.4) | 4:128942997-T-C  4:129036309-T-C | c.1631A>G; p.(Lys544Arg)  c.290+2732A>G | het  het | 35  10.82 | 0.95  0.16 | 32/1602268  Not found | P  LP | Family  GS | Patient reported PMID:  41963357 | GS only: deep intronic variant |
| IR_GH0162  (FH, M) | *SLC38A8*  (NM_001080442.3) | 16:84029502-C-T  16:84013052-C-A | c.682G>A; p.(Gly228Arg)  c.1163G>T; p.(Gly388Val) | het  het | 27.4  33 | 0.09  0.25 | 46/1613894  1/1613662 | LP  VUS | Sanger | Reported  Reported | Modern ES: gene absent from prior panel |
| IR_GH0038  (OCA, M) | *SLC45A2*  (NM_016180.5) | 5:33984364-A-G | c.220T>C; p.(Trp74Arg) | het | 29.8 | 0 | Not found | P | Sanger | Patient reported PMID:  41705770 | Reanalysis: misinterpretation, novel mode of inheritance |
| OGI1000  (RP, M) | *SNRNP200*  (NM_014014.5) | 2:96277136-G-A | c.6037C>T; p.(Arg2013Cys) | het | 33 | 0.01 | 12/1614212 | LP | - | Reported | Reanalysis: VUS reclassified as LP |
| OGI1851  (LCA/EOSRD, F) | *SNRNP200*  (NM_014014.5) | 2:96293479-C-T | c.1873G>A; p.(Gly625Ser) | het | 28.8 | 0 | Not found | LP | Family GS | Novel | Reanalysis: VUS reclassified as LP |
| URD_GH044  (Optic atrophy, M) | *SSBP1*  (NM_003143.3) | 7:141745545-A-G | c.364A>G; p.(Lys122Glu) | het | 24.8 | 0.02 | Not found | LP | Sanger | Patient reported PMID:  35946466 | Modern ES: poorly captured region |
| OGI1254  (RP, F) | *TMEM216*  (NM_001173990.3) | 11:61392563-G-T | c.-69G>T | hom | 1.7 | 0.07 | 407/1485934 | LP | - | Patient reported PMID:  39191256 | Modern ES: regulatory variant |
| OGI1653  (RP, F) | *TMEM216*  (NM_001173990.3) | 11:61392563-G-T | c.-69G>T | hom | 1.7 | 0.07 | 407/1485934 | LP | - | Patient reported PMID:  39191256 | Modern ES: regulatory variant |
| OGI1683  (RP, M) | *TMEM216*  (NM_001173990.3) | 11:61392563-G-T | c.-69G>T | hom | 1.7 | 0.07 | 407/1485934 | LP | - | Patient reported PMID:  39191256 | Modern ES: regulatory variant |
| OGI2191  (RP, F) | *TMEM216*  (NM_001173990.3) | 11:61392563-G-T | c.-69G>T | hom | 1.7 | 0.07 | 407/1485934 | LP | - | Patient reported PMID:  39191256 | Modern ES: regulatory variant |
| OGI295  (MD, microcephaly, developmental delay, M) | *TUBGCP4*  (NM_014444.5) | 15:43401705-A-G  15:43403697-G-T | c.1597-11A>G  c.1746G>T; p.(Leu582=) | het  het | 23.2  12.6 | 0.69  0.23 | 4/1612190  1108/1612466 | VUS  P | NA | Novel  Reported | Reanalysis: misinterpretation, exonic variant affecting splicing |
| OGI1476  (RP, F) | *USH2A*  (NM_206933.4) | 1:215817143-C-A  1:215674563-GAGAGTCCATGTTC-GCAAG | c.9424G>T; p.(Gly3142*)  c.13335_13347del13insCTTG; p.(Glu4445_Ser4449delinsAspLeu) | het  het | 45  35 | 0  0.04 | 14/1612630  59/1614018 | P  LP | gnomAD  phasing | Reported  Reported | Reanalysis: misinterpretation, multi-nucleotide variant |
| OGI2133  (RP, F) | *USH2A*  (NM_206933.4) | 1:216289412-T-C  1:215965466-G-A | c.1841-2A>G  c.6971C>T; p.(Thr2324Ile) | het  het | 34  24.4 | 0.99  0.01 | 34/1613732  Not found | P  VUS | NA | Patient reported PMID:  34906470 | Reanalysis: VUS with a pathogenic allele |
| OGI2148  (RP, F) | *USH2A*  (NM_206933.4) | 1:215640723-G-A  1:215817154-C-G | c.14803C>T; p.(Arg4935*)  c.9413G>C; p.(Gly3138Ala) | het  het | 51  25 | 0.03  0 | 47/1613098  2/1612596 | P  VUS | NA | Reported  Reported | Reanalysis: VUS with a pathogenic allele |
| OGI2292  (RP, F) | *USH2A*  (NM_206933.4) | 1:215798944-A-C  1:215673198_215711436dup | c.9921T>G; p.(Cys3307Trp)  exon 62-63 dup | het  het | 17.6  NA | 0.03  NA | 32/1613886  Not found | P  VUS | NA | Reported  Novel | GS only: SV not detectable by ES |
| OGI2599  (RP, M) | *USH2A*  (NM_206933.4) | 1:216247094-TC-T  1:215867824-G-C | c.2299del; p.(Glu767Serfs*71)  c.8682-654C>G | het  het | 23.8  12.2 | 0  0.5 | 1529/1613920  1/152212 | P  LP | NA | Reported  Reported | GS only: deep intronic variant |
| URD_GH001  (RP, F) | *USH2A*  (NM_206933.4) | 1:215877882-T-C | c.8559-2A>G | hom | 34 | 0.99 | 16/1613600 | P | - | Reported | Reanalysis: misinterpretation, other |
| **Candidate diagnoses, tier 3 (n = 9 patients)** | | | | | | | | | | | |
| OGI2030  (RP, unknown syndromic status, F) | *BBS9*  (NM_198428.3) | 7:33351326-A-G  7:33375896-A-G | c.1537+3A>G  c.1790-7770A>G | het  het | 22.7  8.29 | 0.51  0.12 | 2/1574256  51/152148 | VUS  VUS | NA | Novel  Novel | GS only: deep intronic variant |
| OGI3596  (MD, F) | *IMPDH1*  (NM_000883.4) | 7:128400537-C-G | c.582G>C; p.(Lys194Asn) | het | 22.2 | 0.60 | Not found | VUS | - | Reported | Reanalysis: candidate VUS |
| IR_GH0098  (RP, F) | *IMPG1*  (NM_001563.4) | 6:76034778-T-G | c.311A>C; p.(Glu104Ala) | het | 26.4 | 0 | 5/1613994 | VUS | - | Novel | Reanalysis: candidate VUS |
| OGI2730  (RP, F) | *IMPG1*  (NM_001563.4) | 6:75947517-C-G | c.1841G>C; p.(Arg614Pro) | het | 20.4 | 0.18 | 9/1612924 | VUS | - | Novel | Reanalysis: candidate VUS |
| OGI707  (RP, F) | *IMPG2*  (NM_016247.4) | 3:101242699-T-A | c.3011A>T:p.(Asp1004Val) | het | 27.7 | 0 | Not found | VUS | Family | Novel | Reanalysis: candidate VUS |
| OGI1470  (RP, M^g^) | *MT-ATP6*  (ENSG00000198899) | M:9044-T-C | m.9044T>C; p.(Leu173Pro)  (het-p: 49%) | het-p | NA^e^ | NA | 1/56430  (het-p: 27.6%) | VUS | Not detected in maternal blood | Novel | Reanalysis: mitochondrial variant |
| OGI335  (USH1, F) | *PCDH15*  (NM_033056.4) | 10:53840338-TC-T  10:54008607-T-C | c.3964del; p.(Asp1322Ilefs*39)  c.2751+11585A>G | het  het | 33  5.63 | 0  0.74 | 2/1614074  1/152114 | P  VUS | NA | Reported  Novel | GS only: deep intronic variant |
| OGI1295^f^  (MD, seizures, F) | *TPP1*  (NM_000391.4) | 11:6617040-G-T  11:6615309-G-T | c.622C>T; p.(Arg208*)  c.1287C>A; p.(Phe429Leu) | het  het | 39  22.5 | 0.24  0.05 | 494/1613976  Not found | P  VUS | NA | Reported  Novel | Reanalysis: gene–disease association published after testing |
| OGI2071  (RP, unknown syndromic status, F) | *VPS13B*  (NM_152564.5) | 8:99156707-CCTGCTTCATTATTGTTATGTACA-C  8:99038406-A-G | c.2178_2200del; p.(His727Serfs*2)  c.148-17A>G | het  het | 33  17 | 0.34  0.6 | Not found  8/1584696 | P  VUS | NA | Patient reported as 1 hit in PMID:  34906470 | Reanalysis: misinterpretation, non-canonical splice variant |

Abbreviations: ACMG/AMP, American College of Medical Genetics and Genomics/Association for Molecular Pathology; BAF, B-allele frequency; CD, cone dystrophy; CNV, copy-number variant; CPEO, chronic progressive external ophthalmoplegia; CRD, cone-rod dystrophy; EOSRD, early-onset severe retinal dystrophy; ES, exome sequencing; ESCS, enhanced S-cone syndrome; FEVR, familial exudative vitreoretinopathy; FH, foveal hypoplasia; GS, genome sequencing; hemi, hemizygous; het, heterozygous; het-p, heteroplasmy; hom, homozygous; hom-p, homoplasmy; INS, infantile nystagmus syndrome; LCA, Leber congenital amaurosis; LP, likely pathogenic; MD, macular dystrophy; MLPA, multiplex ligation-dependent probe amplification; NA, not available; NCL, neuronal ceroid lipofuscinosis; OCA, oculocutaneous albinism; P, pathogenic; RP, retinitis pigmentosa; snRNA, small nuclear RNA; STGD, Stargardt disease; SV, structural variant; URD, unspecified retinal dystrophy; USH, Usher syndrome; VUS, variant of uncertain significance; Zyg, zygosity.

^a^Minor allele frequencies are from gnomAD v4.1 (hg38), including mitochondrial variants.

^b^Phase was inferred from trio genome sequencing, exome sequencing of a parent, Sanger sequencing of a parent or sibling, direct read inspection in the Integrative Genomics Viewer, B-allele frequency where the second variant lies within a copy-number gain or loss, or gnomAD variant co-occurrence.^17^ A dash indicates that segregation analysis was not required.

^c^Novel, not previously reported; Reported, variant previously reported in the literature; PMID, the index patient was previously reported by our group.

^d^GS only, variant not detectable by exome or panel sequencing; Modern ES, variant covered by current exome designs but missed by the older technology used; Reanalysis, variant present in the original data and detectable by reanalysis. ^†^Two hidden variants were identified in this patient; to avoid double counting, the case was classified under one representative reason.

^e^APOGEE2 scores: m.8993T>G, 0.974; m.14459G>A, 0.925; m.9044T>C, 0.893.

^f^Bull’s-eye macular dystrophy with symptom onset in the early 30s and a history of epilepsy.

^g^Historical sample whose recorded sex conflicted with the genetically inferred sex; the recorded value is presumed to be an enrolment error, and the inferred sex is given here.

Supplemental Table 2. *In silico* predictions and minor allele frequency of novel missense variants

| **Gene** | **Transcript** | **Variant** | **Domain** | **Alpha**  **Missense** | **CADD** | **REVEL** | **VEST** | **Alpha**  **Genome^d^** | **SpliceAI** | **gnomAD^a^** |
| --- | --- | --- | --- | --- | --- | --- | --- | --- | --- | --- |
| *CFAP20* | NM_013242.3 | c.301C>T ; p.(Arg101Cys) | CFAP20 | 0.957 | 34.0 | 0.469 | 0.910 | 26.97 | 0.00 | 16/1614218 |
| *ECHS1* | NM_004092.4 | c.861C>A ; p.(Phe287Leu) | Enoyl-CoA hydratase | 0.986 | 28.6 | 0.380 | 0.795 | 30.39 | 0.00 | Not found |
| *FRMD5* | NM_032892.5 | c.1047C>A; p.(Ser349Arg) | FERM, adjacent | 0.990 | 23.1 | 0.446 | 0.614 | 25.52 | 0.02 | Not found |
| *IMPG1* | NM_001563.4 | c.311A>C; p.(Glu104Ala) | IPMP | 0.896 | 26.4 | 0.846 | 0.910 | 26.39 | 0.00 | 5/1613994 |
| *IMPG1* | NM_001563.4 | c.1841G>C; p.(Arg614Pro) | IPMP, SEA | 0.821 | 20.4 | 0.334 | 0.688 | 20.85 | 0.18 | 9/1612924 |
| *IMPG2* | NM_016247.4 | c.3011A>T; p.(Asp1004Val) | IPMP, SEA | 0.880 | 27.7 | 0.638 | 0.866 | 26.97 | 0.00 | Not found |
| *MT-ATP6* | NC_012920.1 | m.9044T>C; p.(Leu173Pro)^c^ | NA | 0.981 | NA | NA | NA | NA | NA | 1/56430^b^ |
| *SNRNP200* | NM_014014.5 | c.1873G>A; p.(Gly625Ser) | DEAD box | 0.993 | 28.8 | 0.525 | 0.958 | 30.11 | 0.00 | Not found |
| *TPP1* | NM_000391.4 | c.1287C>A; p.(Phe429Leu) | Peptidase | 0.970 | 22.5 | 0.424 | 0.510 | 25.86 | 0.05 | Not found |

Cell shading denotes ACMG/AMP–calibrated evidence strength: light green, BP4 supporting; gray, indeterminate; orange, PP3 supporting; red, PP3 moderate; and dark red, PP3 strong.

Abbreviations: FERM, Protein 4.1/Ezrin/Radixin/Moesin; IPMP, interphotoreceptor matrix proteoglycan; NA, not available; SEA, Sperm protein/Enterokinase/Agrin.

^a^gnomAD v4.1 minor allele frequency

^b^1 out of 56,430 heteroplasmic allele count (number of individuals in the population with a variant at heteroplasmy level 0.10-0.95) was observed in gnomAD v4.1, and no homoplasmic allele count was found.

^c^The heteroplasmy level of this mitochondrial variant (m.9044T>C) in the proband was 49%.

^d^AlphaGenome Variant Impact (AVI) scores combine AlphaGenome regulatory predictions with AlphaMissense, protein-truncation annotations, splicing, and conservation to score both coding and non-coding SNVs. The PHRED score ranks the raw score against all possible hg38 SNVs: 10 is the top 10%, 20 the top 1%, and 30 the top 0.1%.^11,18^

Supplemental Table 3. Causative structural variants (n = 28) in 27 patients, with ACMG/ClinGen copy-number scores and supporting evidence.

| **Patient ID** | **Gene** | **Genomic coordinates (hg38)** | **Structural variant** | **Zyg** | **ACMG/ClinGen score^a^** | **ACMG** | **Novel** | **Algorithms** | **Evidence** |
| --- | --- | --- | --- | --- | --- | --- | --- | --- | --- |
| OGI655 | *ABCA4* | 1:94009268_94302944del | Exon 1-40 del | het | 1.0 | P | Novel | Depth, Manta | BAF, PE, RD, SR |
| URD_GH055 | *ARID1B* | 6:156776730_156783750del | Exon 1 del | het | 0.9 | LP | Novel | Manta, Wham | PE, RD |
| OGI2692 | *ARSG* | 17:68356371_68360520del | Exon 6 del | het | 0.55 | VUS | Novel | Manta | PE, RD, SR |
| OGI3685 | *CHM* | X:85883330_91637578inv  91637579_91673941del | Inverted del | hemi | 0.9 | LP | Novel | Manta | PE, SR |
| URD_GH086 | *CHST6* | 16:75499438_75539706del | Upstream del | het | -0.36 | VUS | Reported | Depth | RD |
| OGI1885 | *CLN3* | 16:28487019_28487675del | Partial Exon 6 and full Exon 7 del | het | 0.9 | LP | Reported | Manta | PE, RD, SR |
| OGI1885 | *CLN3* | 16:28485964_28486930del | Exon 8-9 del | het | 1.05 | P | Reported | Manta | PE, SR |
| OGI4144 | *CRX* | 19:47835336_47846316del | Exon 3-4 del | het | 0.9 | LP | Reported | Depth, Manta | BAF, PE, RD, SR |
| OGI1082 | *CRX* | 19:47792875_47905001del | Whole gene del | het | 1.0 | P | Reported | Depth | BAF, RD |
| OGI1178 | *CRX* | 19:47792875_47905001del | Whole gene del | het | 1.0 | P | Reported | Depth | BAF, RD |
| OGI656 | *CRX* | 19:47823783_47840685del | Exon 2-4 del  (whole coding region) | het | 1.0 | P | Reported | Manta | PE |
| URD_GH060 | *ECHS1* | 10:133315131_133367131dup | Exon 5-8 dup | het | -0.06 | VUS | Novel | Depth | RD |
| IR_GH0097 | *EYS* | 6:65501435_66562890del | Exon 1-2 del | het | 0.3 | LP | Reported | Depth, Manta | BAF, PE, RD, SR |
| OGI1304 | *EYS* | 6:64388408_64397851dup | Exon 29 dup | het | 0.45 | VUS | Reported | Depth, Manta | BAF, PE, RD, SR |
| OGI2045 | *EYS* | 6:64039031_64075051del | Exon 33 del | het | 0.9 | LP | Reported | Depth | RD |
| URD_GH058 | *EYS* | 6:65612148_65839126del | Exon 1-2 del | het | 0.3 | LP | Reported | Depth, Manta | BAF, PE, RD, SR |
| URD_GH069 | *EYS* | 6:65501435_66562890del | Exon 1-2 del | het | 0.3 | LP | Reported | Depth, Manta | BAF, PE, RD, SR |
| OGI2131 | *IMPG2* | 3:101267306_101268008del | Exon 9 del | het | 0.45 | VUS | Novel | Manta | PE, SR |
| URD_GH028 | *KIF11* | 10:92634384_92643635del | Exon 15-17 del | het | 0.9 | LP | Novel | Depth, Manta | PE, RD, SR |
| OGI499 | *MERTK* | 2:111889647_111900448del | Upstream & Exon 1 del | het | 0.9 | LP | Novel | Depth, Manta | BAF, PE, RD, SR |
| URD_GH056 | Multiple genes^b^ | M:6230_14129del | m.6230_14129del | het-p | NA | LP | Reported | MitoSAlt | PE, RD |
| OGI773 | *PDE6B* | 4:670404_677860del | Partial Exon 22 (3’UTR) and downstram del | het | 0 | VUS | Reported | Manta | PE, RD, SR |
| URD_GH008 | *RP1* | 8:54627934_54627935ins[281] | Alu ins in Exon 4 | het | NA | P | Reported | Scramble | SR |
| URD_SH001 | *RP1* | 8:54627934_54627935ins[281] | Alu ins in Exon 4 | het | NA | P | Reported | Scramble | SR |
| OGI3111 | *RP2* | X:46235433_46862503inv | Exon 1-3 inv | hemi | 0.9 | LP | Novel | Manta, Rescan | PE |
| IR_GH0099 | *RPGRIP1* | 14:21314184_21333648dup | Exon 11-20 dup | het | 0.45 | LP | Novel | Depth, Manta | BAF, PE, RD, SR |
| URD_GH005 | *SCLT1* | 4:128968796_129045332dup | Exon 3-10 dup | het | 0.3 | VUS | Reported | Depth, Manta | BAF, PE, RD, SR |
| OGI2292 | *USH2A* | 1:215673198_215711436dup | Exon 62-63 dup | het | 0.45 | VUS | Novel | Depth, Manta | BAF, PE, RD, SR |

Abbreviations: ACMG, American College of Medical Genetics and Genomics; BAF, B-allele frequency; del, deletion; dup, duplication; hemi, hemizygous; het, heterozygous; het-p, heteroplasmy; ins, insertion; inv, inversion; LP, likely pathogenic; NA, not applicable; P, pathogenic; PE, paired-end; RD, read depth; SR, split read; VUS, variant of uncertain significance; Zyg, zygosity.

^a^ACMG/ClinGen score interpretation: pathogenic, ≥0.99 points; likely pathogenic, 0.90 to 0.98; uncertain significance, 0.89 to −0.89; likely benign, −0.90 to −0.98; benign, ≤−0.99.

^b^The deletion removes *MT-CO1* (partial), *MT-CO2*, *MT-ATP8*, *MT-ATP6*, *MT-CO3*, *MT-ND3*, *MT-ND4L*, *MT-ND4* and *MT-ND5* (partial), with the intervening tRNA genes.

Supplemental Table 4. Variants affecting pre-mRNA splicing (23 variants in 23 patients): deep intronic, non-canonical splice site and exonic variants, with in silico predictions and functional evidence.

| **Gene**  **(transcript)** | **Variant** | **Patient(s)** | **Status** | **Distance from exon (bp)** | **SpliceAI** | **Alpha-Genome^a^** | **Functional evidence** |
| --- | --- | --- | --- | --- | --- | --- | --- |
| **Deep intronic variants (>50 bp from the nearest exon) (13 variants, 15 patients)** | | | | | | | |
| *ADGRV1*  (NM_032119.4) | c.5443+731C>G | OGI1341 | Solved | +731 | Acc. gain 0.85 (-181bp), Don. gain 0.98 (-1bp) | 23.6 | Minigene: 181-bp cryptic exon (Supp. Fig. 11) |
| *BBS9*  (NM_198428.3) | c.1790-7770A>G | OGI2030 | Tier 3 | −7,770 | Acc. gain 0.08 (-277bp), Don. gain 0.12 (-5bp) | 9.31 | Not tested |
| *CEP290*  (NM_025114.4) | c.1190-1636A>G | OGI3581 | Solved | −1,636 | Acc. gain 0.55 (165bp), Don. gain 0.69 (1bp) | 22.68 | Minigene: cryptic exon inclusion (Supp. Fig. 10) |
| *CFAP410*  (NM_004928.3) | c.373+91A>G | OGI1446 | Solved | +91 | Acc. gain 0.89 (-1bp), Don. gain 0.51 (-200bp) | 23.73 | Previously validated (PMID: 39516462) |
| *EYS*  (NM_001142800.2) | c.2259+3291G>T | OGI475 | Solved | +3,291 | Acc. gain 0.65 (60bp), Don. gain 0.95 (2bp) | 22.60 | Previously reported |
| *FRMD7*  (NM_194277.3) | c.284+63T>A | IR_GH0173, URD_GH079 | Solved | +63 | Acc. gain 0.60 (-2bp), Don. gain 0.57 (-143bp) | 12.28 | Previously validated (PMID: 35762937) |
| *FRMD7*  (NM_194277.3) | c.383-1368A>G | IR_GH0143 | Solved | −1,368 | Acc. gain 0.19 (49bp), Don. gain 0.19 (-30bp) | 8.70 | Previously validated (PMID: 35762937) |
| *NR2E3*  (NM_014249.4) | c.1100+1124G>A | OGI3582 | Solved | +1,124 | Acc. gain 0.65 (2bp), Don. gain 0.39 (90bp) | 12.42 | Previously reported |
| *PCDH15*  (NM_033056.4) | c.2751+11585A>G | OGI335 | Tier 3 | +11,585 | Acc. gain 0.74 (75bp), Don. gain 0.70 (5bp) | 23.33 | Minigene: 71-bp cryptic exon, also included from reference construct; inconclusive (Supp. Fig. 13) |
| *PRPH2*  (NM_000322.5) | c.829-2267C>T | URD_GH057 | Solved | −2,267 | Acc. gain 0.36 (-9bp), Don. gain 0.34 (-161bp) | 10.81 | Minigene: 153-bp cryptic exon (Supp. Fig. 9) |
| *RPGRIP1*  (NM_020366.4) | c.1612-219G>T | IR_GH0099, IR_GH0100 | Solved | −219 | Acc. loss 0.03 (222bp), Don. gain 0.34 (-6bp) | 18.76 | Minigene with amplicon sequencing: cryptic exon (Figure 4) |
| *SCLT1*  (NM_144643.4) | c.290+2732A>G | URD_GH033 | Solved | +2,732 | Acc. gain 0.16 (13bp), Don. gain 0.15 (-31bp) | 10.65 | Previously validated (PMID: 41963357) |
| *USH2A*  (NM_206933.4) | c.8682-654C>G | OGI2599 | Solved | −654 | Acc. gain 0.36 (131bp), Don. gain 0.50 (3bp) | 10.42 | Previously reported |
| **Non-canonical splice site variants in coding introns (±3 to ±50 bp) (5 variants, 5 patients)** | | | | | | | |
| *BBS9*  (NM_198428.3) | c.1537+3A>G | OGI2030 | Tier 3 | +3 | 0.51 (max Δ) | 25.59 | Not tested |
| *CEP290*  (NM_025114.4) | c.6012-12T>A | IR_SH0006 | Solved | −12 | Acc. loss 0.95 (-12bp), Acc. gain 0.34 (45bp) | 25.36 | Published RNA analysis: 58-nt intron retention, p.(Arg2004Serfs*7) (Itoh et al. Brain Dev 2018.) |
| *CNGB1*  (NM_001297.5) | c.217+5G>C | URD_GH016 | Solved | +5 | 0.90 (max Δ) | 25.29 | Previously reported (PMID: 38819824) |
| *TUBGCP4*  (NM_014444.5) | c.1597-11A>G | OGI295 | Solved | −11 | Acc. loss 0.65 (15bp), Acc. gain 0.69 (1bp) | 24.22 | Minigene: complete in-frame exon 15 skipping, p.(Val533_Pro577del) (Supp. Fig. 12) |
| *VPS13B*  (NM_152564.5) | c.148-17A>G | OGI2071 | Tier 3 | −17 | Acc. loss 0.16 (17bp), Acc. gain 0.60 (1bp) | 16.46 | Not tested |
| **Non-canonical splice site variants in 5′UTR introns (2 variants, 3 patients)** | | | | | | | |
| *NMNAT1*  (NM_022787.4) | c.-57+21C>T | URD_SH004, URD_SH005 | Solved | +21 | 0.00 (max Δ) | 8.98 | Previously reported |
| *PAX6*  (NM_001368894.2) | c.-52+5G>A | URD_GH092 | Solved | +5 | 0.56 (max Δ) | 33.97 | Previously reported (PMID: 32920601) |
| **Exonic variants affecting splicing (3 variants, 3 patients)** | | | | | | | |
| *CNGB1*  (NM_001297.5) | c.2154C>T; p.(Gly718=) | URD_GH016 | Solved | Exonic | 0.98 (max Δ) | 23.18 | Previously reported (PMID: 38819824) |
| *RPGR*  (NM_001034853.2) | c.310G>A; p.(Glu104Lys) | OGI2075 | Solved | Exonic | 0.94 (max Δ) | 34.48 | Previously reported (PMID: 34906470) |
| *TUBGCP4*  (NM_014444.5) | c.1746G>T; p.(Leu582=) | OGI295 | Solved | Exonic | 0.23 (max Δ) | 18.53 | Patient fibroblast RNA: partial in-frame exon 16 skipping (PMID: 25817018) |

Abbreviations: Acc., acceptor; Don., donor; max Δ, highest SpliceAI delta score (event detail not shown).

Distances are given relative to the nearest exon boundary. Population frequencies, CADD scores and ACMG/AMP classifications are listed in Supplemental Table 1. Three patients carry both of their alleles in this table and appear in two classes: OGI2030 (*BBS9*; deep intronic and non-canonical), URD_GH016 (*CNGB1*; non-canonical and exonic) and OGI295 (*TUBGCP4*; non-canonical and exonic).

^a^AlphaGenome Variant Impact (AVI) PHRED-scaled scores, combining AlphaGenome regulatory predictions with AlphaMissense, protein-truncation, splicing and conservation annotations; 10, 20 and 30 correspond to the top 10%, 1% and 0.1% of all possible hg38 SNVs.

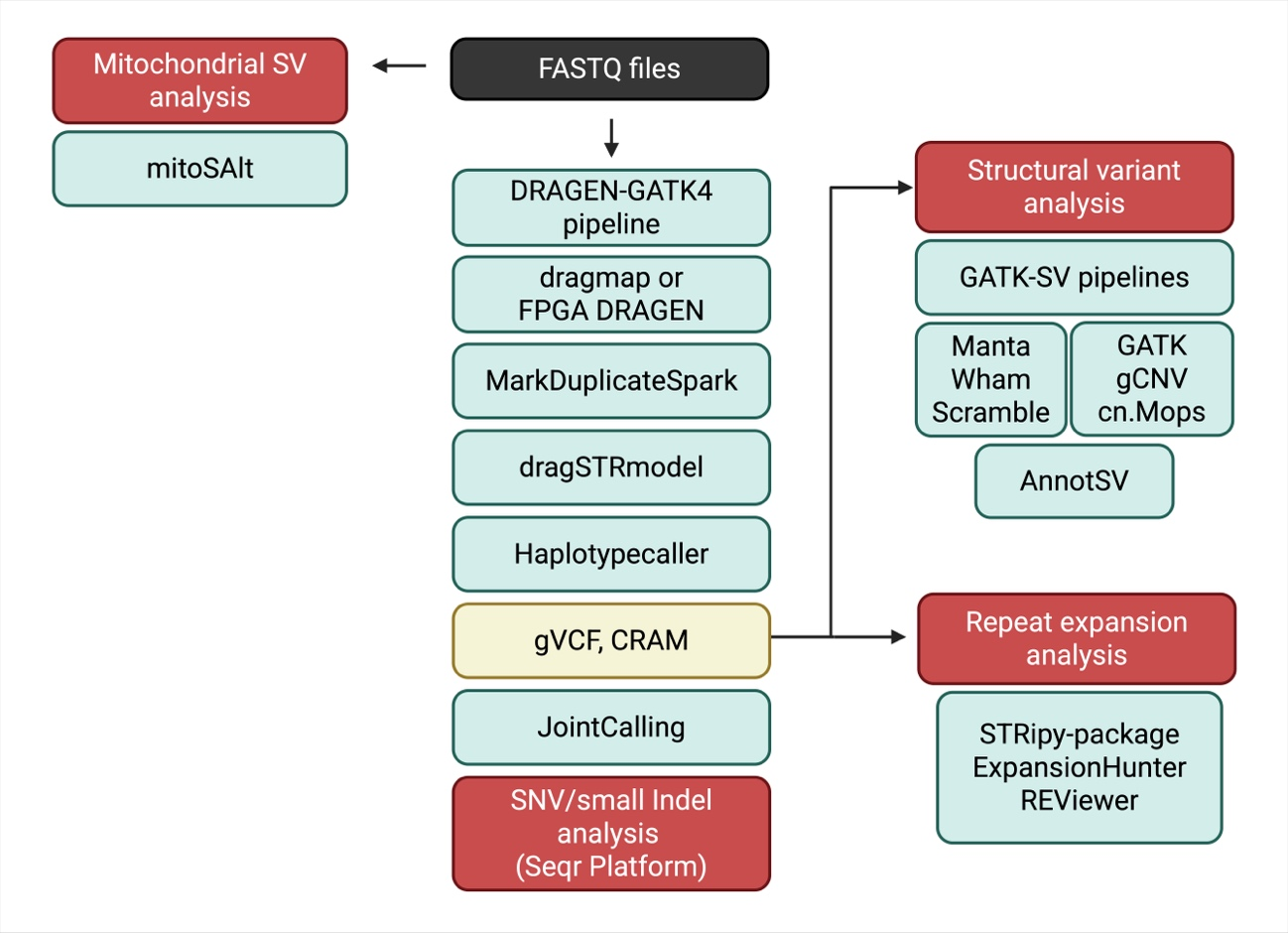

Supplemental Figure 1. Schematic diagram of the next-generation sequencing analysis workflow.

Overview of the bioinformatics pipeline applied to genome sequencing data across three parallel analytical streams: SNP & small indel calling, structural variant (SV) calling, and repeat expansion detection, with an additional dedicated pipeline for large mitochondrial deletions. Large mitochondrial deletions (left): Mitochondrial large-scale deletions were identified from FASTQ files using mitoSAlt (v1.1.1).^19^ SNP & small indel calling (middle): Raw sequencing reads (FASTQ files) were processed using the DRAGEN-GATK4 pipeline (v4.4.0.0) with alignment performed via dragmap (v1.3.0) or FPGA-accelerated DRAGEN. Duplicate reads were flagged using MarkDuplicateSpark, followed by STR model estimation (dragSTRmodel) and variant calling with HaplotypeCaller to generate per-sample gVCF files. Joint genotyping was performed across all samples, and variants were uploaded to seqr for annotation with Variant Effect Predictor (VEP). Structural variant calling (right): CRAM and gVCF files were processed through the GATK-SV pipeline (v0.28.4-beta). Sample-level evidence was gathered using three different callers — Manta, Wham, and SCRAMble — capturing split-read positions (SR) and discordant read pairs (PE).^2,3,6^ Batch-level copy number evidence was derived using GATK-gCNV and cn.MOPS based on read depth (RD),^4,5^ followed by copy number calling, B-allele frequency generation, and aggregation of calls and evidence across the cohort. Repeat expansions (lower right): Short tandem repeat (STR) expansions were detected from CRAM files using STRipy package (v2.5), ExpansionHunter (v5.0.0), and visualized with REViewer (v0.2.7).^20,21^

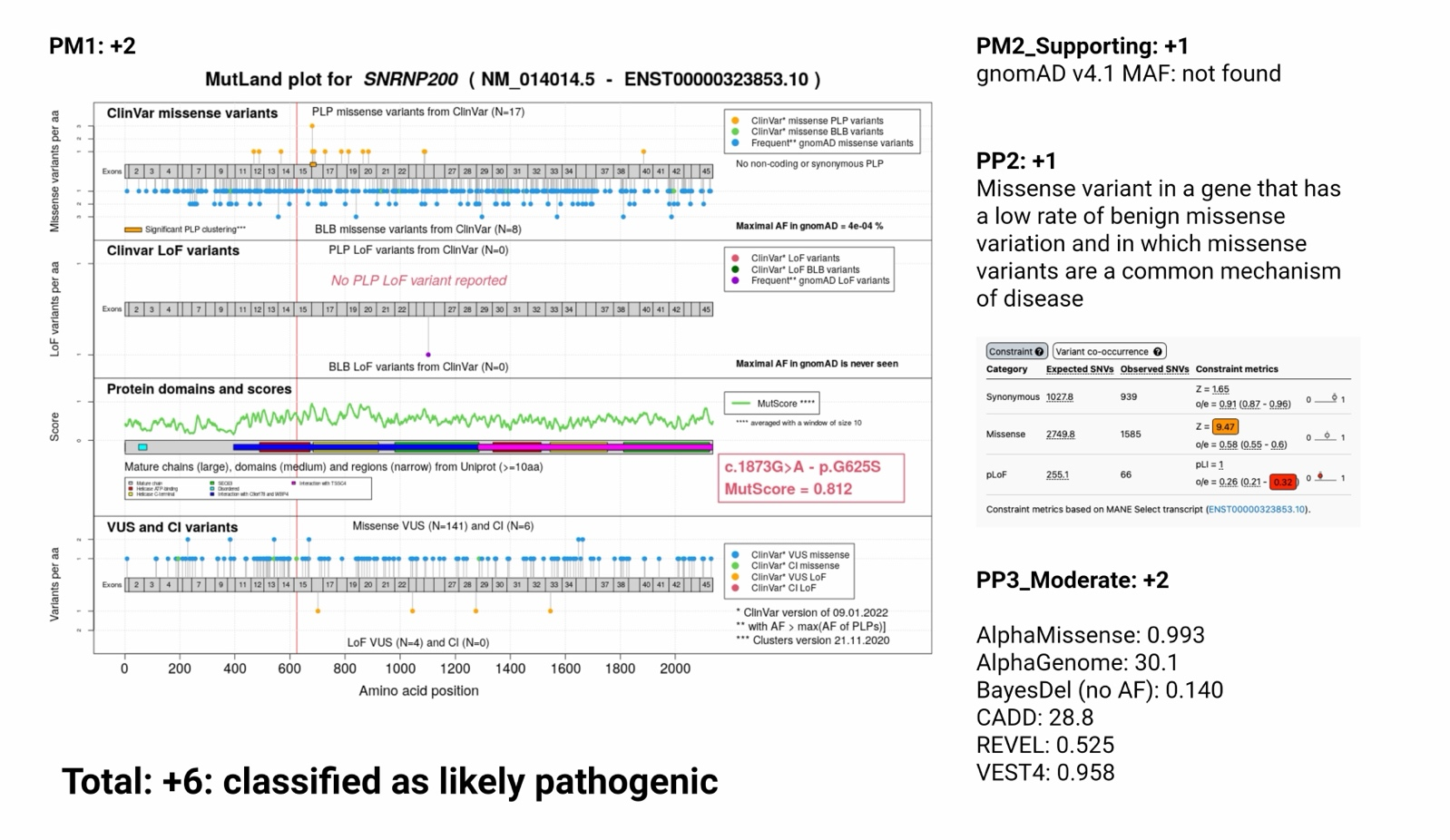

Supplemental Figure 2. The ACMG/AMP ClinGen SVI guidelines for *SNRNP200* c.1873G>A:p.(Gly625Ser) using MutLand visualization and evidence-based scoring.

MutLand graphical output for SNRNP200 (NM_014014.5; ENST00000323853.10), displaying the distribution of ClinVar missense variants along the protein sequence (2,136 amino acids).^22^ Orange dots represent pathogenic or likely pathogenic (P/LP) missense variants; green dots represent benign or likely benign (B/LB) missense variants; blue dots indicate frequent gnomAD missense variants. The orange bar below the exon track denotes a statistically significant P/LP clustering region. The middle panel shows ClinVar loss-of-function (LoF) variants (no P/LP LoF variants reported). The protein domain panel illustrates annotated UniProt features including the mature chain, two helicase cassettes (Helicase ATP-binding and Helicase C-terminal domains), Sec63 domains, and interaction regions. The green line represents the smoothed MutScore (averaged over a window of 10 amino acids), reflecting the positional likelihood of pathogenicity. The red vertical line marks the position of the variant of interest, c.1873G>A (p.Gly625Ser; MutScore = 0.812), located within the first helicase cassette. The bottom panel shows ClinVar variants of uncertain significance (VUS; n = 141) and variants with conflicting interpretations (CI; n = 6). Summary of ACMG/AMP evidence criteria applied to the variant, scored according to the Bayesian point-based framework.^23^ **PM1 (+2):** The variant resides within a significant P/LP mutational cluster in the Helicase ATP-binding domain of SNRNP200, as evidenced by the MutLand clustering analysis. **PM2_Supporting (+1):** The variant is absent from gnomAD v4.1 (MAF: not detected). **PP2 (+1):** *SNRNP200* exhibits a low rate of benign missense variation (observed/expected ratio = 0.58; Z = 9.47) and missense variants represent the predominant disease mechanism for autosomal dominant retinitis pigmentosa 33 (RP33; OMIM #610359). **PP3_Moderate (+2):** Multiple computational prediction tools consistently support pathogenicity, including AlphaMissense = 0.993, AlphaGenome = 30.1, BayesDel (no AF) = 0.140, CADD = 28.8, REVEL = 0.525, and VEST4 = 0.958. The cumulative evidence score of **+6** supports classification of this variant as LP in accordance with the ACMG/AMP guidelines.^24,25^

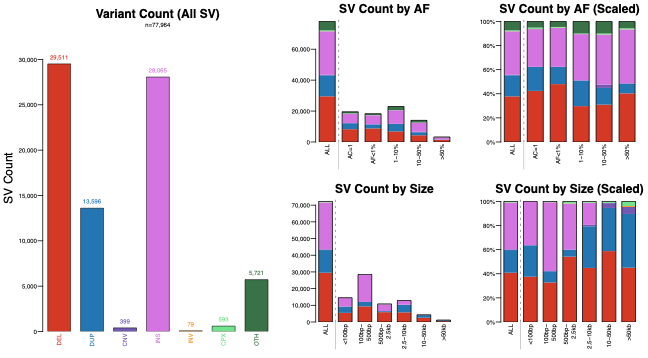

Supplemental Figure 3. Structural variant (SV) counts from GATK-SV pipeline quality control.

Overall SV counts by type. Bar chart displaying the total number of SVs identified across all samples (n = 77,964), stratified by SV type: deletions (DEL, red; n = 29,511), duplications (DUP, blue; n = 13,596), multi-allelic copy number variants (CNV, purple; n = 399), insertions (INS, pink; n = 28,065), inversions (INV, orange; n = 70), complex SVs (CPX, light green; n = 593), and other SVs (OTH, dark green; n = 5,721). The upper middle and upper right panel show SV counts by allele frequency (AF). Stacked bar charts showing the distribution of SV types across allele frequency bins: ALL, singleton (AC = 1), rare (AF < 1%), low-frequency (1–10%), common (10–50%), and high-frequency (> 50%). The upper middle panel shows absolute counts and the upper right panel shows proportional (scaled) distributions. The lower middle and lower right panel show SV counts by variant size. Stacked bar charts showing the distribution of SV types across size categories: ALL, < 100 bp, 100–500 bp, 500 bp–2.5 kb, 2.5–10 kb, 10–50 kb, and > 50 kb. The middle panel shows absolute counts and the right panel shows proportional (scaled) distributions. Colors represent SV types as described.

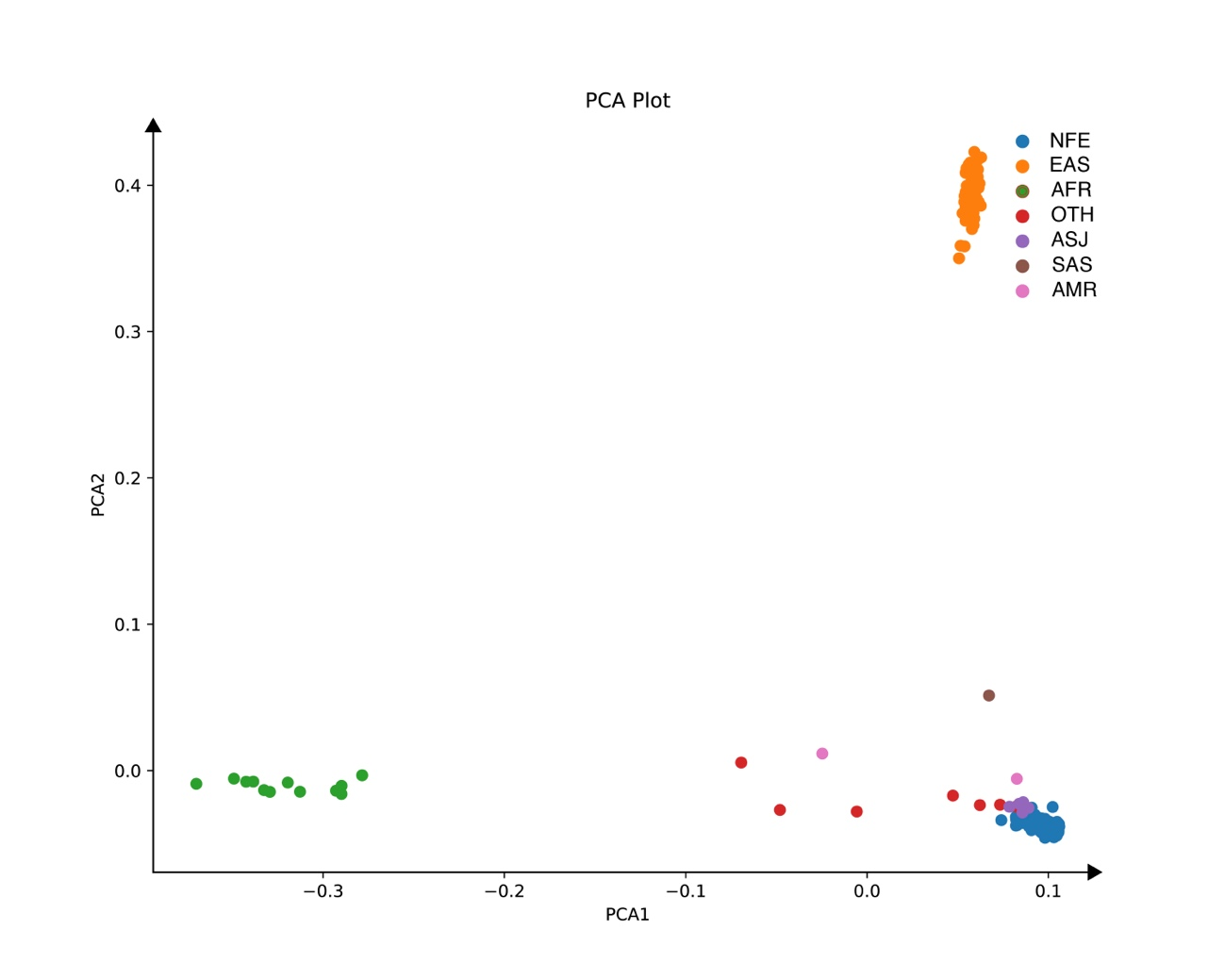

Supplemental Figure 4. Inferred genetic ancestry using gnomAD genetic ancestry principal component analysis loadings and random forest classifier.

Scatter plot of the first two principal components (PC1 and PC2) derived from projected genotype data, used to infer the genetic ancestry of all 213 samples. Principal components were computed on high-quality bi-allelic autosomal SNVs using the gnomAD v3 method, projecting study samples onto gnomAD v3 reference population loadings (https://github.com/broadinstitute/gnomad_qc). Sample scores were subsequently input into the gnomAD v3 random forest classifier, and ancestry was assigned to samples for which the posterior probability of a given ancestry exceeded 90%. Samples not meeting this threshold were classified as "Other" (OTH). Inferred ancestry groups are colour-coded as follows: Non-Finnish European (NFE, blue; n=102), East Asian (EAS, orange; n=85), African/African American (AFR, green; n=11), Other (OTH, red; n=9), Ashkenazi Jewish (ASJ, light purple; n=3), Latino/Admixed American (AMR, pink; n=2), and South Asian (SAS, brown; n=1). The two major clusters reflect the cohort composition: the EAS cluster (upper right) corresponds predominantly to the Korean cohort (Severance Hospital; n=82/85), and the NFE cluster (lower right) corresponds predominantly to the US cohort (OGI, MEE; n=102/131).

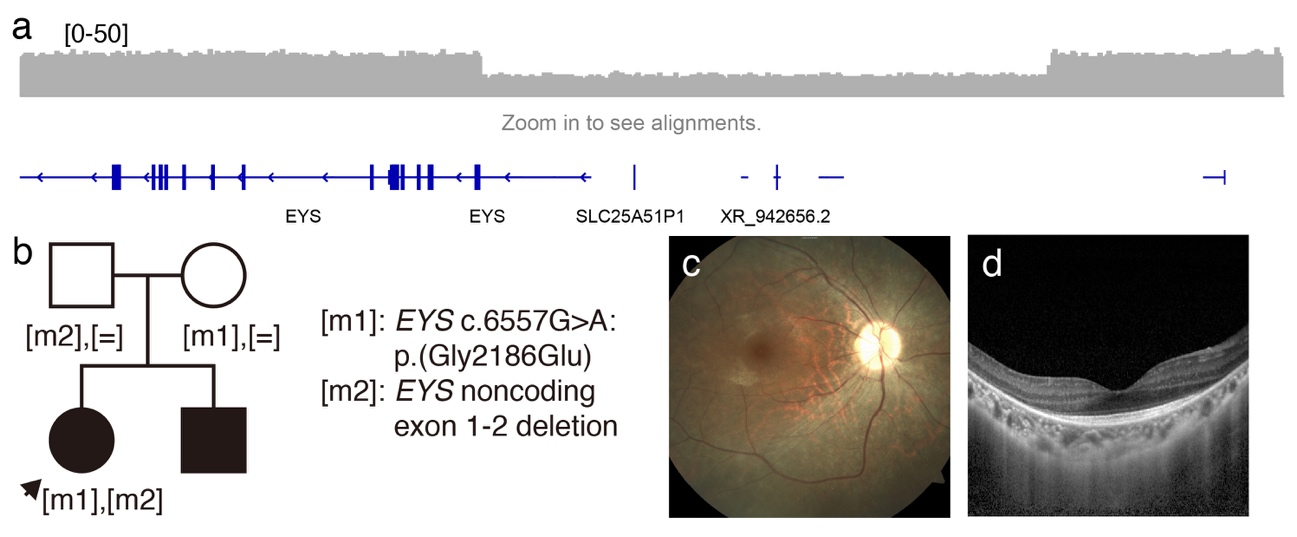

Supplemental Figure 5. Identification of a pathogenic *EYS* non-coding exon 1–2 deletion as the second allele in a patient with autosomal recessive retinitis pigmentosa.

**(a)** Integrative Genomics Viewer (IGV) screenshot displaying the coverage track across the *EYS* genomic locus. A marked reduction in read depth is evident over the region spanning *EYS* non-coding exons 1–2, consistent with a heterozygous large deletion (chr6:65,501,435_66,562,890del, size: 1,061,455bp). The coverage scale is set to [0–50]. The gene track below shows the *EYS* transcript (two isoforms), with the neighboring genes *SLC25A51P1* and *XR_942656.2* visible in the deletion interval, indicating that the deleted region extends beyond the non-coding exons of *EYS* into the upstream intergenic region. **(b)** Pedigree of the proband's family. The proband (filled circle, arrow) carries compound heterozygous *EYS* variants: [m1] *EYS* c.6557G>A; p.(Gly2186Glu), inherited from the mother, and [m2] the *EYS* non-coding exon 1–2 deletion, inherited from the father, confirmed by SALSA MLPA kit (MRC Holland, the Netherlands). **(c)** Color fundus photograph of the proband demonstrating granular retinal dystrophy, retinal vessel attenuation, and waxy pallor of the optic disc, consistent with advanced retinitis pigmentosa. **(d)** Optical coherence tomography of the proband showing loss of the ellipsoid zone.

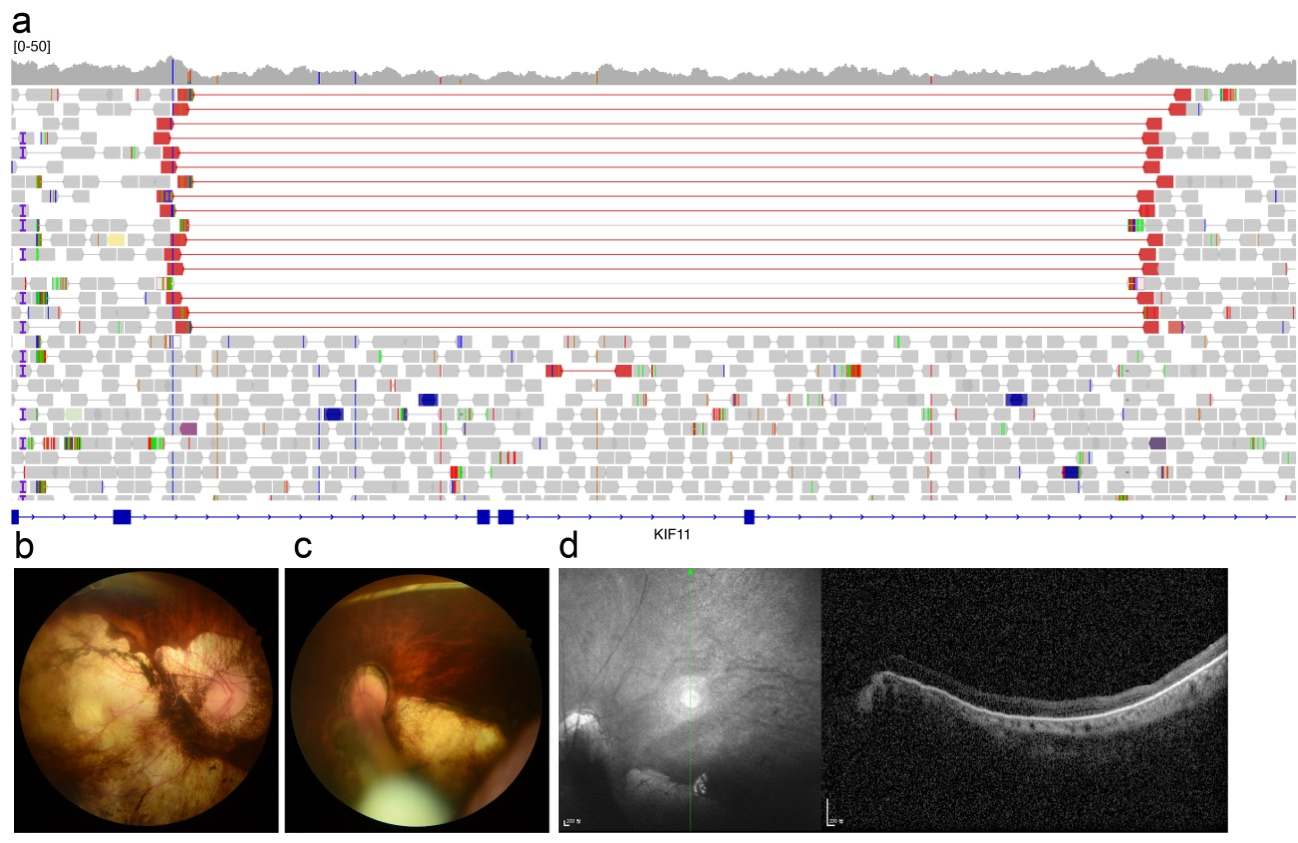

Supplemental Figure 6. Identification of a *KIF11* exon 15–17 deletion in a patient with familial exudative vitreoretinopathy, microcephaly, and mild intellectual disability.

**(a)** Integrative Genomics Viewer (IGV) screenshot of the *KIF11* genomic locus (coverage scale [0–50]). The upper coverage track demonstrates a focal reduction in read depth over the region corresponding to exons 15–17, consistent with a heterozygous deletion (chr10:92,634,384–92,643,635del, size: ~9,251 bp). Red lines connecting read pairs flanking the deletion breakpoints represent discordant paired-end reads supporting the deletion call. **(b, c)** Color fundus photograph of both eyes demonstrating severe chorioretinal degeneration, fibrovascular stalk in the left eye, and temporal dragging of the major retinal vessels, consistent with familial exudative vitreoretinopathy (FEVR). **(d)** Although accurate foveal centration was limited by the patient's nystagmus, the OCT demonstrates thinning of the retina and diffuse disruption of the outer retinal layers. This case illustrates the syndromic presentation of *KIF11*-related disease (OMIM #152950), in which heterozygous loss-of-function variants cause a phenotypic spectrum encompassing FEVR, microcephaly, and neurodevelopmental delay—a combination previously described as Microcephaly with or without Chorioretinopathy, Lymphedema, or Intellectual Disability (MCLEFD) syndrome. Although this deletion spanned three exons (exons 15–17), it was missed by prior exome-based read-depth CNV analysis, possibly because the close proximity of exons 15 and 16 limited the number of independent capture targets. This highlights the importance of GS with comprehensive SV calling.

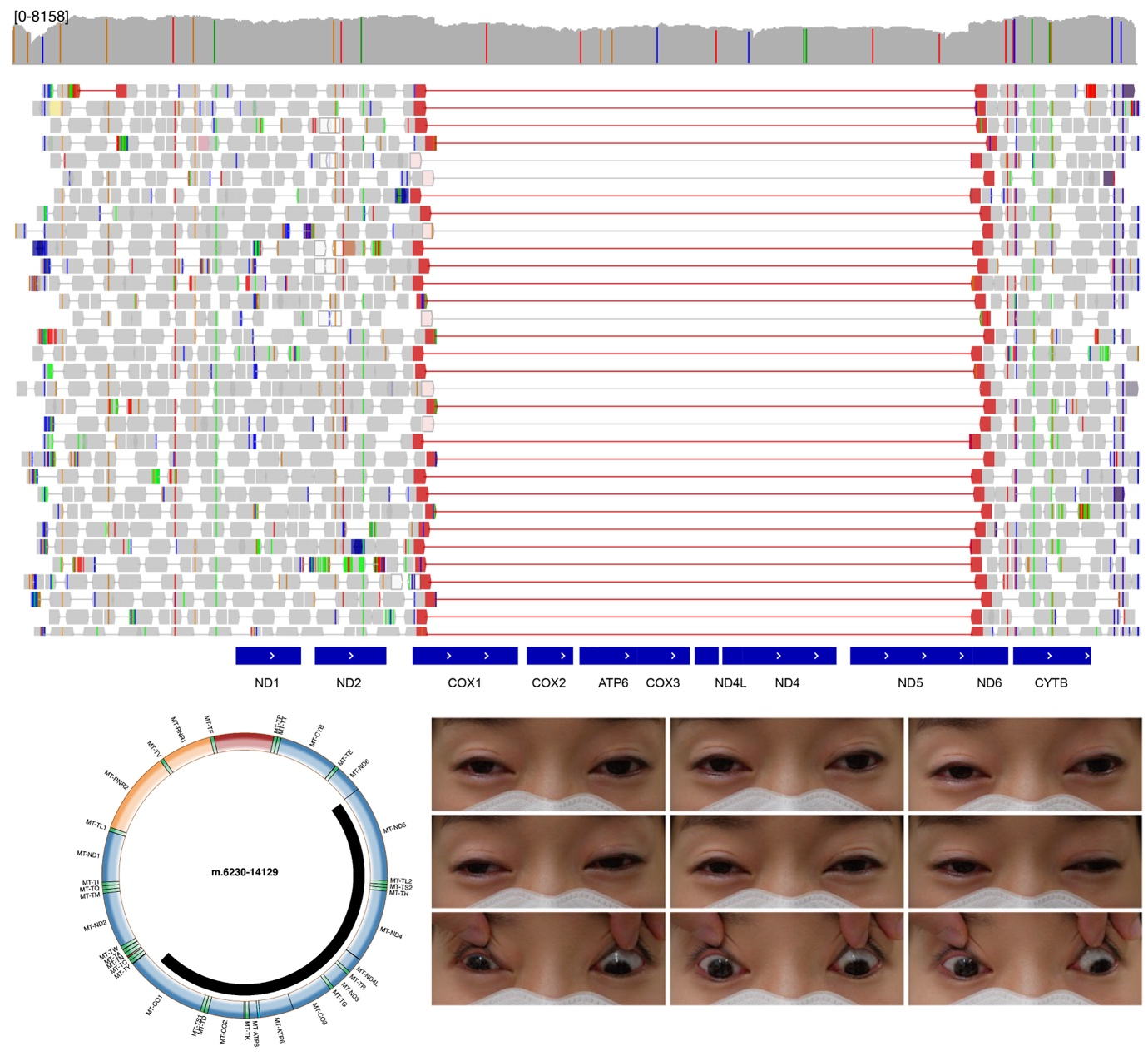

Supplemental Figure 7. Large mitochondrial deletion (m.6230_14129del) identified by mitoSAlt in a patient with chronic progressive external ophthalmoplegia.

**(Top)** Integrative Genomics Viewer (IGV) screenshot displaying whole-genome sequencing read alignments across the mitochondrial genome. The central region of white space flanked by red discordant read pairs (red lines) represents the large heteroplasmic deletion spanning mitochondrial positions 6,230 to 14,129 (size: 7,900 bp), detected using the mitoSAlt structural variant caller at a heteroplasmy level of 16.07%.^19^ The deleted segment encompasses multiple mitochondrial protein-coding genes including *MT-CO1* (partial), *MT-CO2*, *MT-ATP6*, *MT-CO3*, *MT-ND3*, *MT-ND4L*, *MT-ND4*, *MT-ND5*, and *MT-ND6* (partial) as indicated by the gene track (blue bar) at the bottom. Red-colored read pairs denote an inferred insert size greater than the expected distribution, consistent with the presence of a **deletion.** **(Bottom left)** Circular schematic of the human mitochondrial genome (16,569 bp). The thick black arc indicates the extent of the deletion (m.6230_14129del), demonstrating involvement of multiple genes of the mitochondrial genome. Mitochondrial gene annotations are labelled around the perimeter. **(Bottom right)** Nine-cardinal gaze photographs demonstrating the patient's ocular motility. Severely restricted extraocular movements are evident in all directions of gaze, consistent with chronic progressive external ophthalmoplegia (CPEO). Bilateral mild ptosis is also observed.

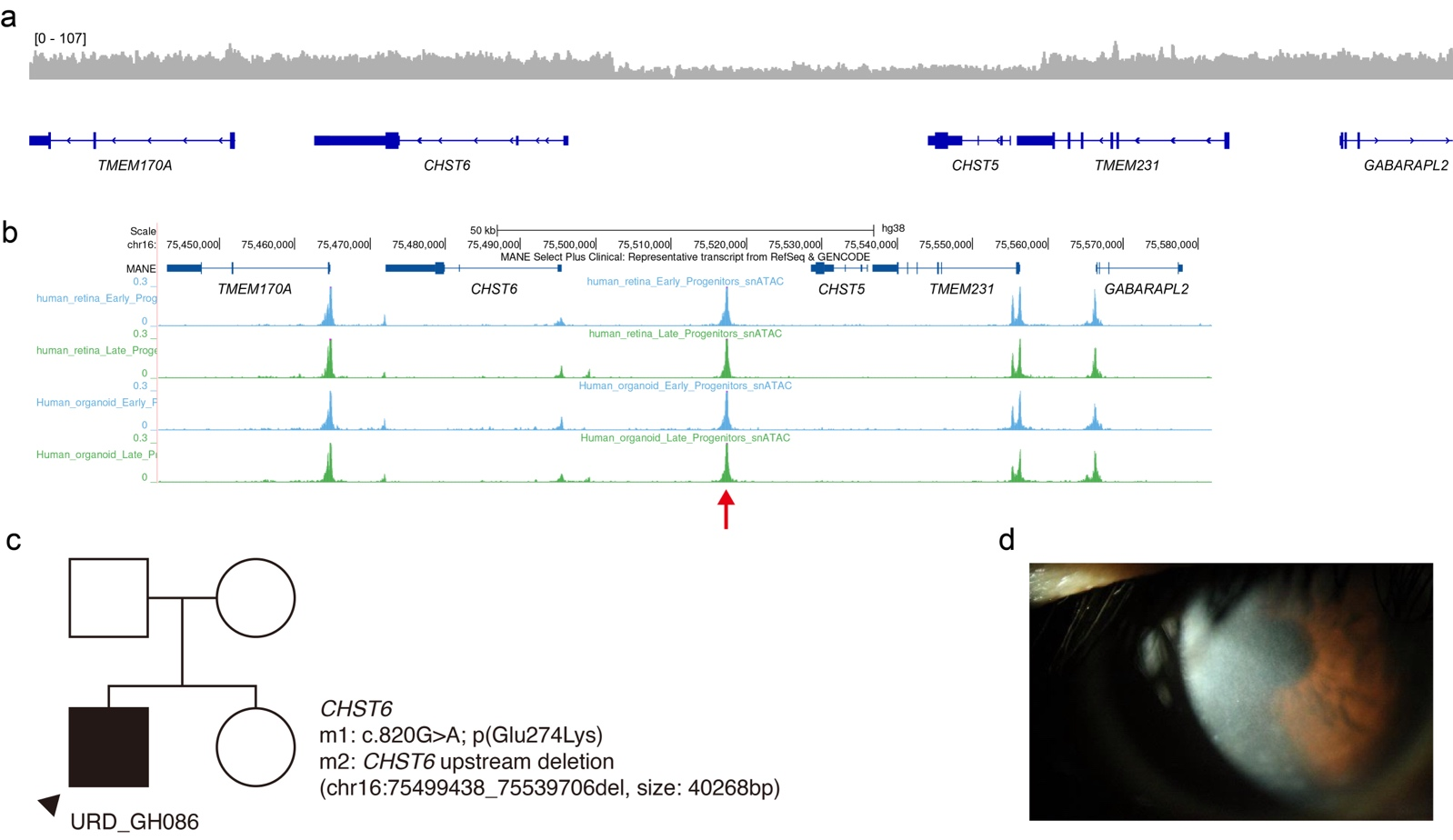

Supplemental Figure 8. Identification of an upstream structural variant in *CHST6* in a patient with macular corneal dystrophy.

**(a)** Genome browser view showing the genomic region on chromosome 16 encompassing *TMEM170A*, *CHST6*, *CHST5*, *TMEM231*, and *GABARAPL2*, with read coverage displayed in the upper track. Genome sequencing identified *CHST6* upstream deletion (chr16:75,499,438–75,539,706del, 40,268 bp). Although an upstream 5'UTR variant of *CHST6* has been previously reported, this is the first report of its exact breakpoint.^26^ **(b)** Single-nucleus ATAC-seq (snATAC-seq) tracks from the Cherry Lab Eye Browser displaying chromatin accessibility across human retinal early progenitors, late progenitors, and corresponding human retinal organoid cell populations.^27^ A prominent open chromatin peak in the upstream regulatory region of *CHST6* (red arrow) is consistently observed across all cell populations, suggesting the presence of an active regulatory element in this region. **(c)** Pedigree of the proband (URD_GH086, arrowhead) showing an unaffected father and mother. The proband was found to be compound heterozygous for two *CHST6* variants: a missense variant (m1: c.820G>A; p.Glu274Lys) and a large upstream deletion encompassing the regulatory region identified in panel (b) (m2: chr16:75,499,438–75,539,706del, 40,268 bp). **(d)** Slit-lamp photograph of the proband demonstrating diffuse corneal stromal clouding with multiple grayish-white round opacities with indistinct borders, consistent with the clinical diagnosis of macular corneal dystrophy.

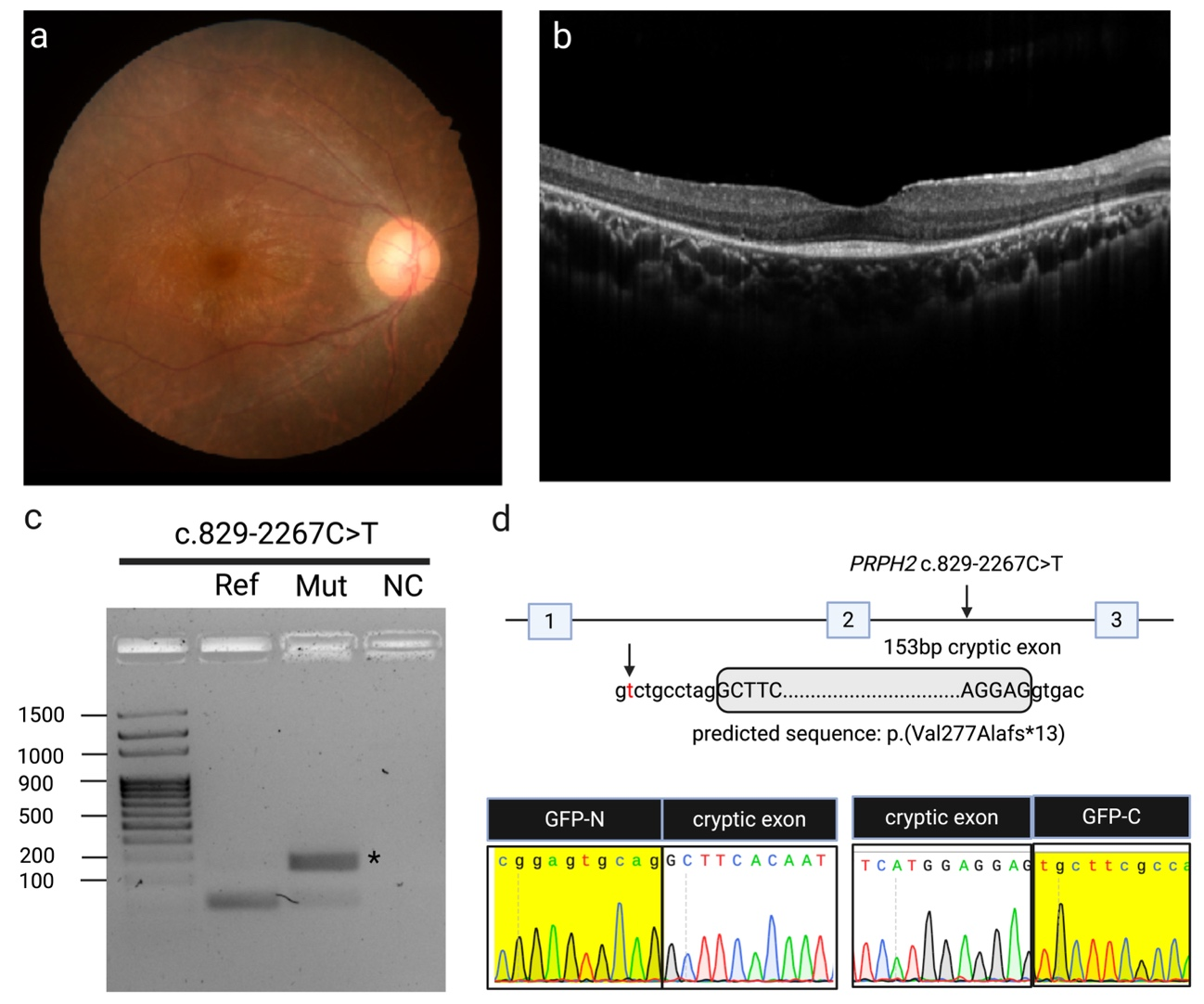

Supplemental Figure 9. Clinical findings and functional validation of the *PRPH2* deep intronic variant c.829-2267C>T.

**(a)** Color fundus photograph of the patient showing findings consistent with retinitis pigmentosa, including granular retinal pigment epithelium mottling and attenuation of the retinal vasculature; the optic disc and macula are relatively preserved. **(b)** Optical coherence tomography of the macula demonstrating ellipsoid zone loss outside the fovea. **(c)** Minigene splicing assay gel electrophoresis for *PRPH2* c.829-2267C>T. RT-PCR products from cells transfected with the reference (Ref) and mutant (Mut) minigene constructs are shown alongside a no-template negative control (NC) and a molecular weight ladder (bp). The mutant construct produces an additional, larger aberrant transcript (asterisk, ~150 bp), consistent with inclusion of a cryptic exon. **(d)** Schematic of the *PRPH2* minigene construct spanning exons 1–3, with the intronic variant c.829-2267C>T located between exons 2 and 3. The variant creates a novel splice acceptor site that activates a 153-bp cryptic exon. Genomic sequence flanking the cryptic exon is shown, with intronic sequence in lowercase and the cryptic exon in uppercase (gray box); the variant nucleotide is highlighted in red. Inclusion of the cryptic exon introduces a premature stop codon, predicted to result in a frameshifted, truncated protein. Below, Sanger sequencing chromatograms of the aberrant RT-PCR product confirm the splice junctions, showing sequential reads spanning GFP-N–cryptic exon and cryptic exon–GFP-C boundaries.

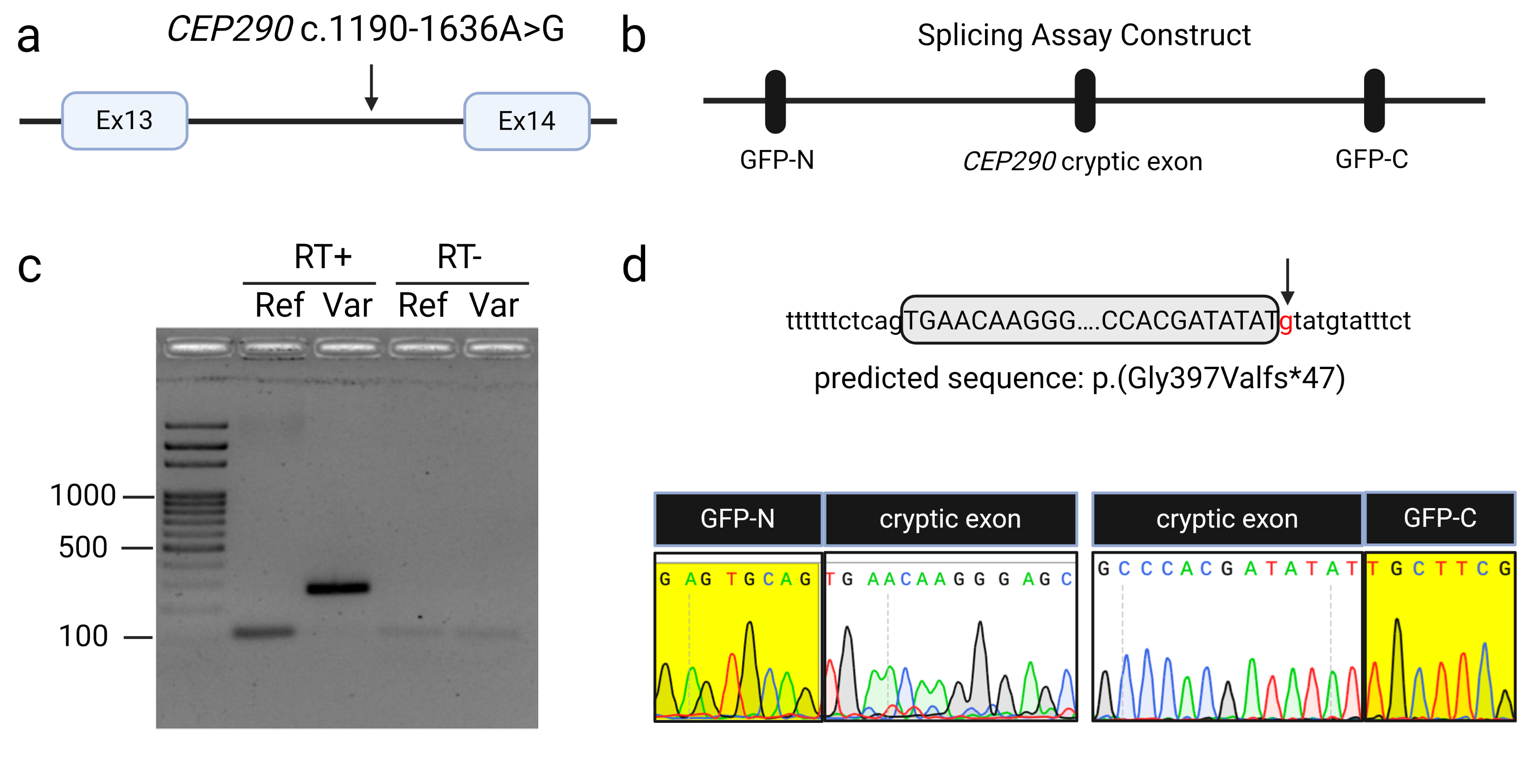

Supplemental Figure 10. Minigene splicing assay validation of the *CEP290* deep intronic variant c.1190-1636A>G.

(a) Location of the c.1190-1636A>G variant (arrow) in intron 13 of *CEP290*, between exons 13 and 14. (b) Design of the splicing assay construct. The *CEP290* cryptic exon, with its flanking intronic sequence containing the variant, was cloned between the N-terminal (GFP-N) and C-terminal (GFP-C) exons of a split-GFP reporter. (c) RT-PCR of transcripts from cells transfected with the reference (Ref) or variant (Var) construct, with (RT+) or without (RT−) reverse transcriptase. The RT− reactions rule out amplification from residual plasmid DNA. The reference construct gave a single product of about 110 bp, the expected size for GFP-N spliced directly to GFP-C. The variant construct gave only a larger product, consistent with inclusion of the cryptic exon. (d) Top: sequence of the cryptic exon (uppercase, boxed) and its flanking intronic sequence (lowercase). The variant nucleotide (red, arrow) sits right after the cryptic exon and creates a new GT donor splice site. Inclusion of the cryptic exon is predicted to cause a frameshift, p.(Gly397Valfs*47). Bottom: Sanger sequencing of the RT-PCR product from the variant construct shows the cryptic exon correctly spliced to both GFP-N and GFP-C.

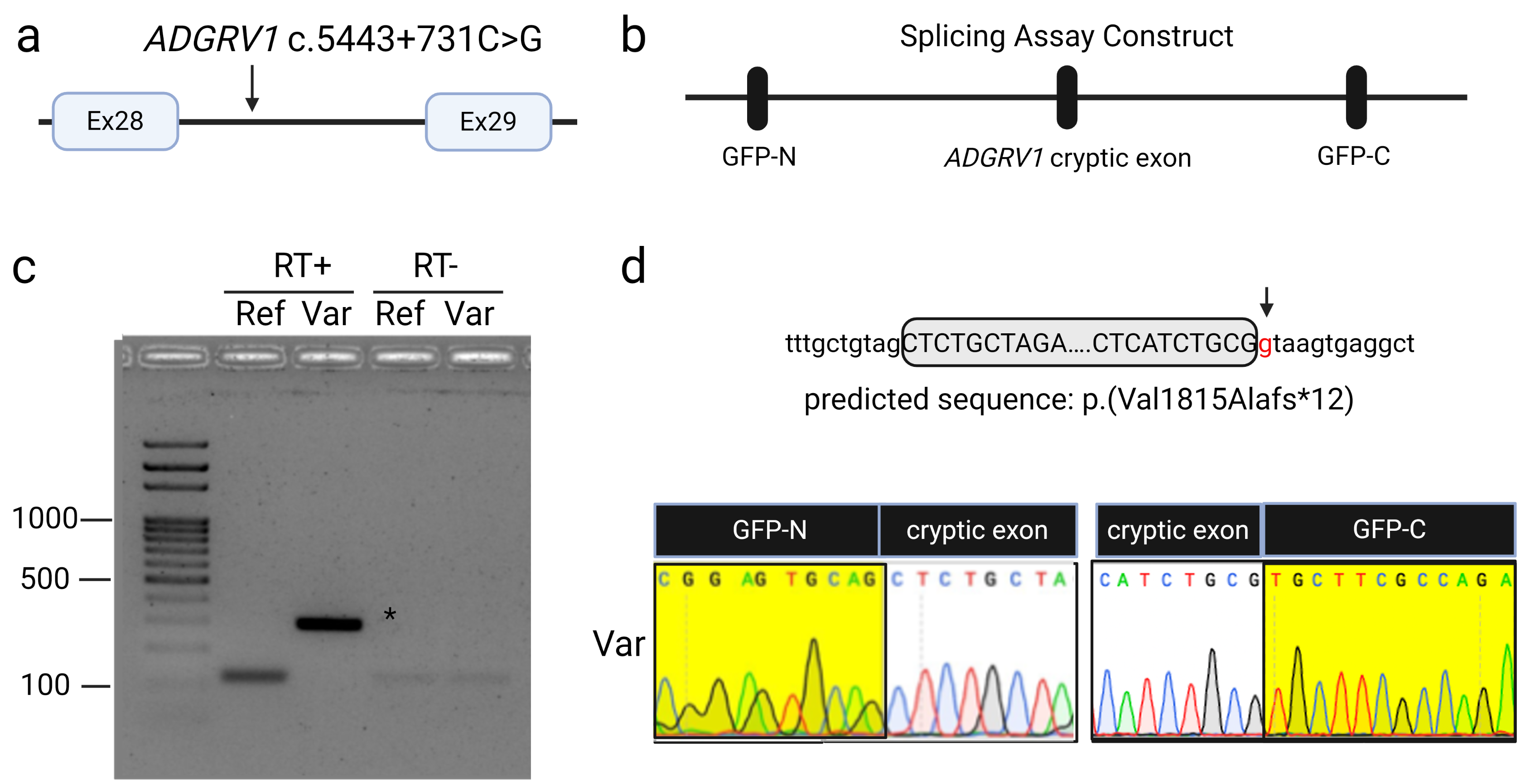

****Supplemental Figure 11. Minigene splicing assay validation of the**** ADGRV1 ****deep intronic variant c.5443+731C>G.****

(a) Location of the c.5443+731C>G variant (arrow) in intron 28 of *ADGRV1*, between exons 28 and 29. (b) Design of the splicing assay construct. The 181-bp *ADGRV1* cryptic exon, with its flanking intronic sequence containing the variant, was cloned between the GFP-N and GFP-C exons of a split-GFP reporter. (c) RT-PCR of transcripts from cells transfected with the reference (Ref) or variant (Var) construct, with (RT+) or without (RT−) reverse transcriptase. The RT− reactions rule out amplification from residual plasmid DNA. The reference construct gave a single product of the expected size (about 110 bp). The variant construct gave only a larger product (asterisk, about 290 bp), consistent with inclusion of the cryptic exon. (d) Top: sequence of the cryptic exon (uppercase, boxed) and its flanking intronic sequence (lowercase). The variant nucleotide (red, arrow) sits right after the cryptic exon and creates a new GT donor splice site. Inclusion of the cryptic exon is predicted to introduce a premature stop codon, p.(Val1815Alafs*12). Bottom: Sanger sequencing of the RT-PCR product from the variant construct shows the cryptic exon correctly spliced to both GFP-N and GFP-C.

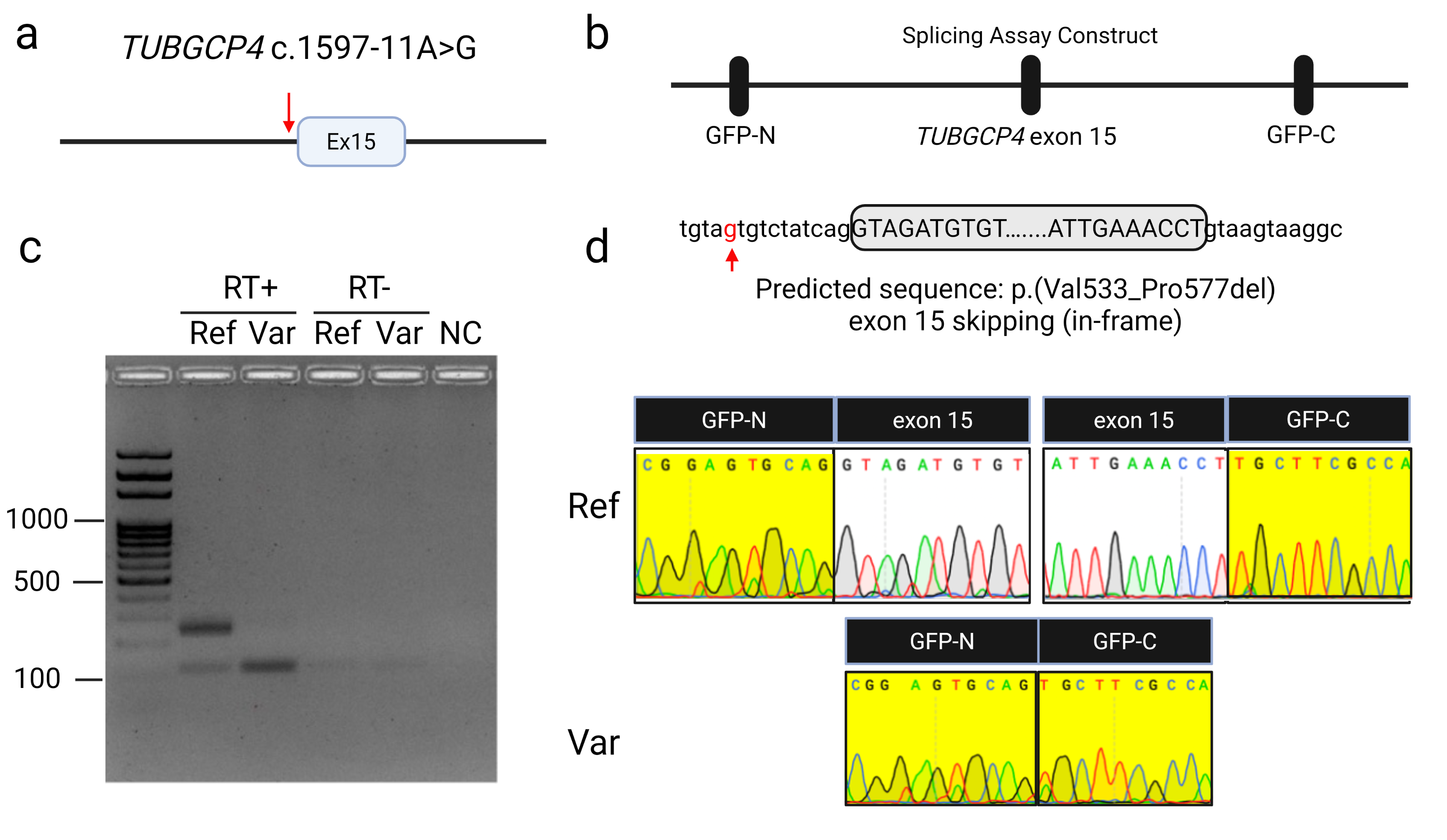

Supplemental Figure 12. Minigene splicing assay shows that TUBGCP4 c.1597-11A>G causes skipping of exon 15.

(a) Location of the c.1597-11A>G variant (red arrow) in intron 14 of *TUBGCP4*, 11 nucleotides upstream of the exon 15 acceptor splice site. (b) Design of the splicing assay construct. *TUBGCP4* exon 15 (135 bp), with its flanking intronic sequences, was cloned between the GFP-N and GFP-C exons of a split-GFP reporter. (c) RT-PCR of transcripts from cells transfected with the reference (Ref) or variant (Var) construct, with (RT+) or without (RT−) reverse transcriptase. NC, no-template negative control. The reference construct mainly gave the full-length product containing exon 15 (upper band), plus a faint product with exon 15 skipped (lower band). The variant construct gave only the exon 15-skipped product. The two products differ by 135 bp, the length of exon 15. (d) Top: sequence around the exon 15 acceptor site, with intronic sequence in lowercase and exon 15 in uppercase (boxed). The variant nucleotide is in red and marked by an arrow. Skipping of exon 15 is predicted to delete 45 amino acids in frame, p.(Val533_Pro577del). Bottom: Sanger sequencing of the RT-PCR products. The reference product shows exon 15 correctly spliced to GFP-N and GFP-C. The variant product shows GFP-N spliced directly to GFP-C, with no exon 15.

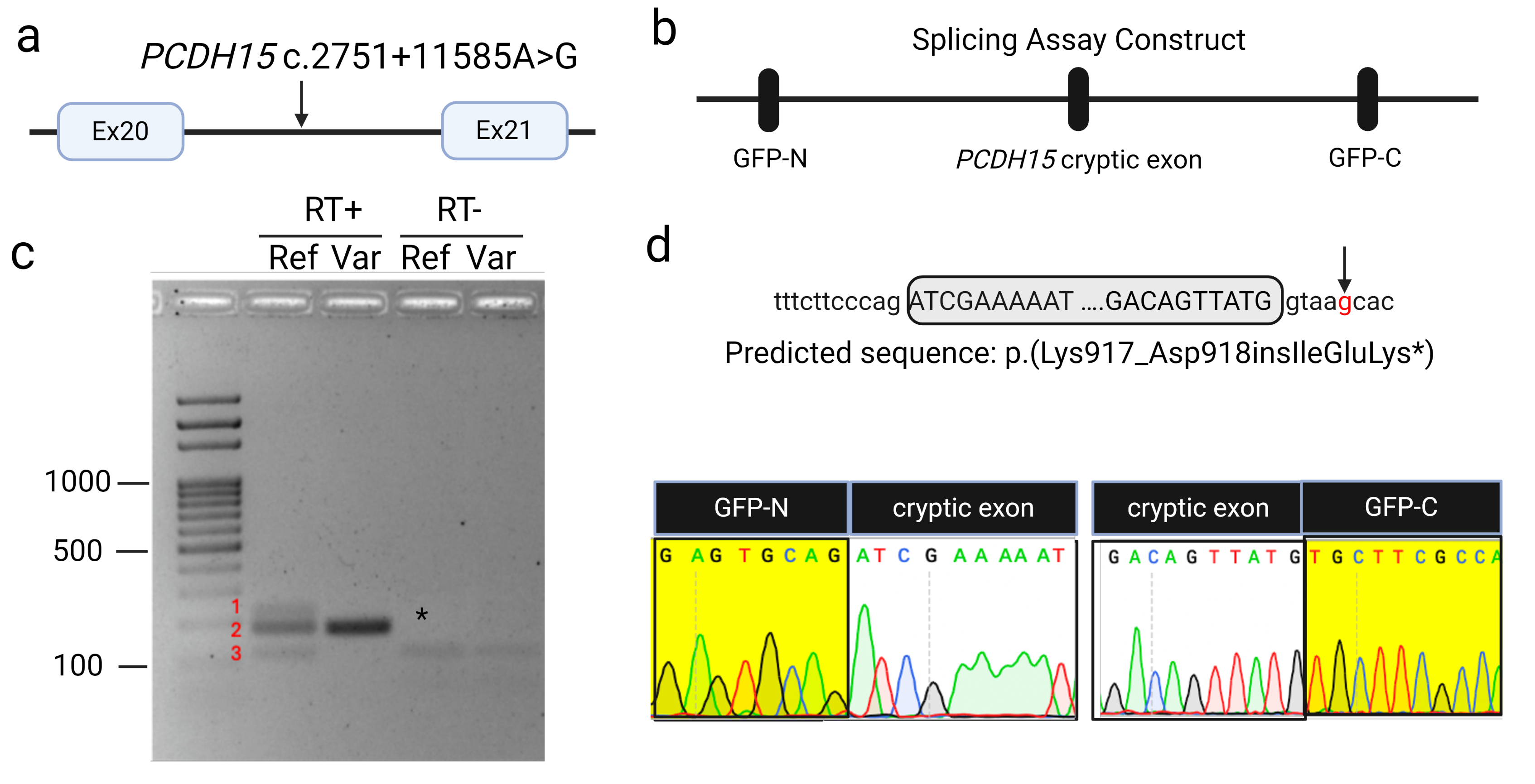

Supplemental Figure 13. Minigene splicing assay shows that the deep intronic *PCDH15* variant c.2751+11585A>G strengthens inclusion of a 71-bp cryptic exon.

(a) Location of the c.2751+11585A>G variant (arrow) in intron 20 of *PCDH15*, between exons 20 and 21. (b) Design of the splicing assay construct. Intron 20 is too long to clone together with its native flanking exons. Only the cryptic exon and its flanking intronic sequence were placed between the GFP-N and GFP-C exons of a split-GFP reporter. (c) RT-PCR of transcripts from cells transfected with the reference (Ref) or variant (Var) construct, with (RT+) or without (RT−) reverse transcriptase. The RT− reactions served as negative controls. The reference construct gave three weak products (bands 1–3), so the cryptic exon is included at a low level even from the wild-type sequence. The variant construct gave a single strong product corresponding to cryptic exon inclusion (band 2, asterisk). (d) Top: sequence of the 71-bp cryptic exon (uppercase, boxed) and its flanking intronic sequence (lowercase). The variant nucleotide (red) is at position +5 of the cryptic exon’s donor splice site and is predicted to strengthen it. Inclusion of the cryptic exon between exons 20 and 21 is predicted to insert three amino acids followed by a premature stop codon, p.(Lys917_Asp918insIleGluLys*). Bottom: Sanger sequencing of band 2 shows the cryptic exon (ATCGAAAAAT…GACAGTTATG) correctly spliced to both GFP-N and GFP-C. Because the reference construct also includes the cryptic exon, the assay was considered inconclusive, and this variant was classified as a tier 3 candidate diagnostic variant.

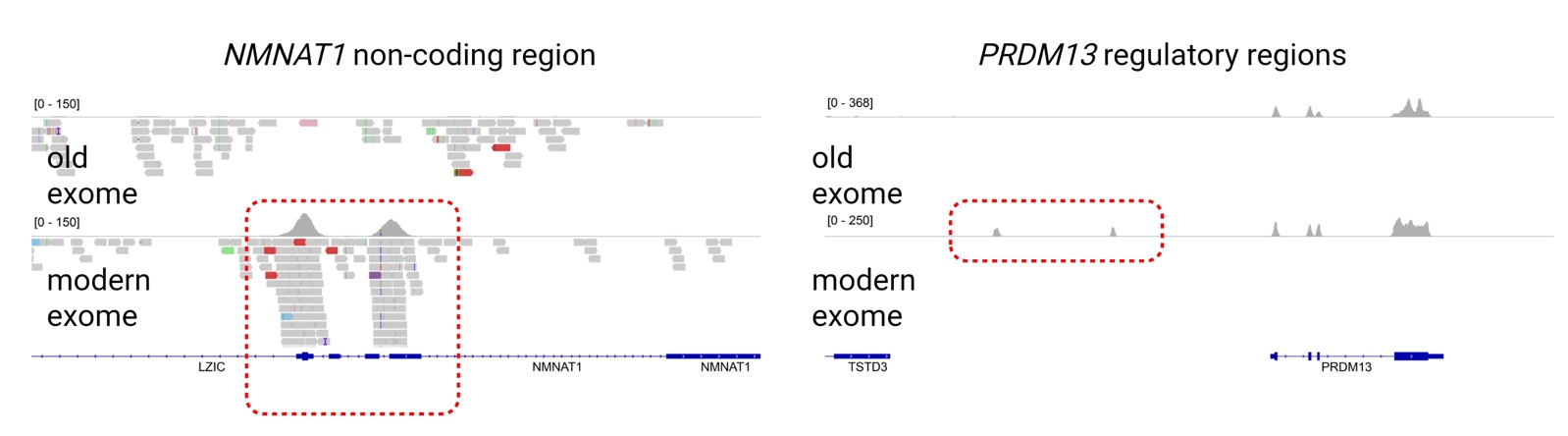

Supplemental Figure 14. Coverage comparison between older and modern exome capture designs at clinically relevant non-coding regions.

Integrative Genomics Viewer (IGV) screenshots comparing sequencing read coverage between (upper panel) an older exome capture kit (IDT exome v1.0) and (lower panel) a modern exome capture kit (Twist Bioscience Exome v2.0) at two non-coding regions harboring causative variants identified in this cohort. Red dashed boxes indicate regions of interest. The genomic reference track (hg38) is shown at the bottom of each panel. (Left) The 5′ untranslated region (5′UTR) and proximal non-coding region of *NMNAT1* (chr1), encompassing the non-coding exon 1 and upstream regulatory elements. The region highlighted by the red dashed box demonstrates adequate read depth in the modern exome (coverage scale [0–150]) but markedly reduced or absent coverage in the older exome capture design (coverage scale [0–150]), explaining why causative variants in this region were not detected by prior exome sequencing. (Right) The upstream regulatory region of *PRDM13* (chr6), encompassing mutation hotspots 1 and 2 previously associated with North Carolina macular dystrophy. The red dashed box highlights the hotspot region, which shows substantially reduced coverage in the older exome design (coverage scale [0–368]) relative to the modern exome capture kit (coverage scale [0–250]), consistent with its location outside the standard exome capture territory. Neighboring gene *TSTD3* is shown for positional reference.
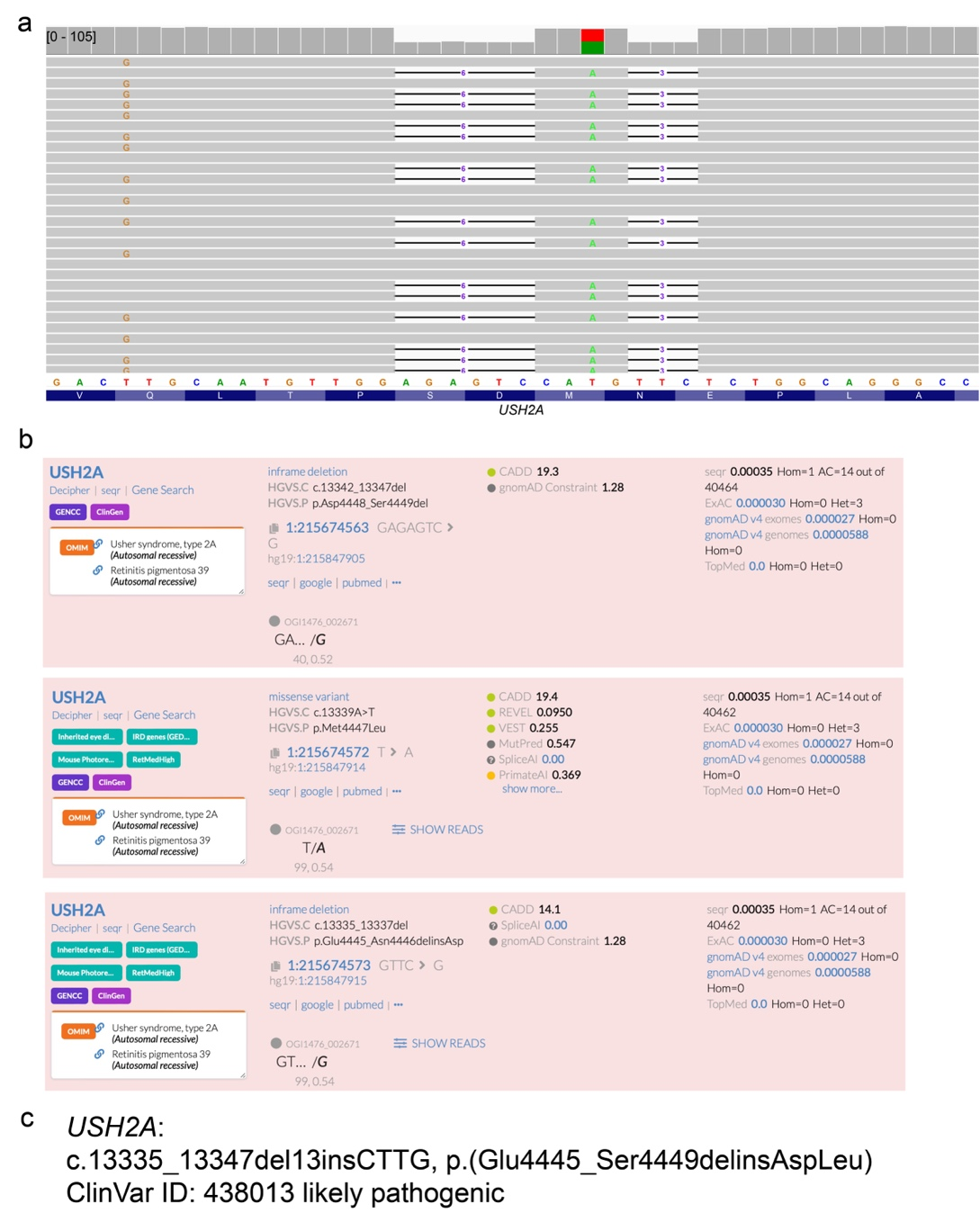

Supplemental Figure 15. Misinterpretation of a multi-nucleotide variant (MNV) in *USH2A* leading to an initially missed diagnosis.

**(a)** Integrative Genomics Viewer (IGV) visualization of sequence reads at the *USH2A* locus, displaying a complex variant region. The read pile-up demonstrates a multi-nucleotide variant (MNV) that spans multiple consecutive nucleotide positions, with the affected reads highlighted in the coverage track. **(b)** Seqr variant browser output showing the same MNV erroneously decomposed into three separate constituent variants by the standard variant calling pipeline: (i) an in-frame deletion (c.13342_13347del; p.Asp4448_Ser4449del), (ii) a missense variant (c.13339A>T; p.Met4447Leu), and (iii) an in-frame deletion (c.13335_13337del; p.Glu4445_Asn4446delinsAsp). Each individual component variant displayed low-to-moderate in silico prediction scores and was not independently flagged as pathogenic, resulting in the variant being overlooked during initial analysis. **(c)** Correct interpretation of the complex variant as a single MNV: *USH2A* c.13335_13347delinsCTTG; p.(Glu4445_Ser4449delinsAspLeu), which corresponds to ClinVar ID: 438013, classified as Likely Pathogenic. This case illustrates the diagnostic pitfall of MNV decomposition by standard variant callers and underscores the importance of manual inspection of raw reads to accurately characterize complex variants that may otherwise be missed in routine genomic analysis pipelines.

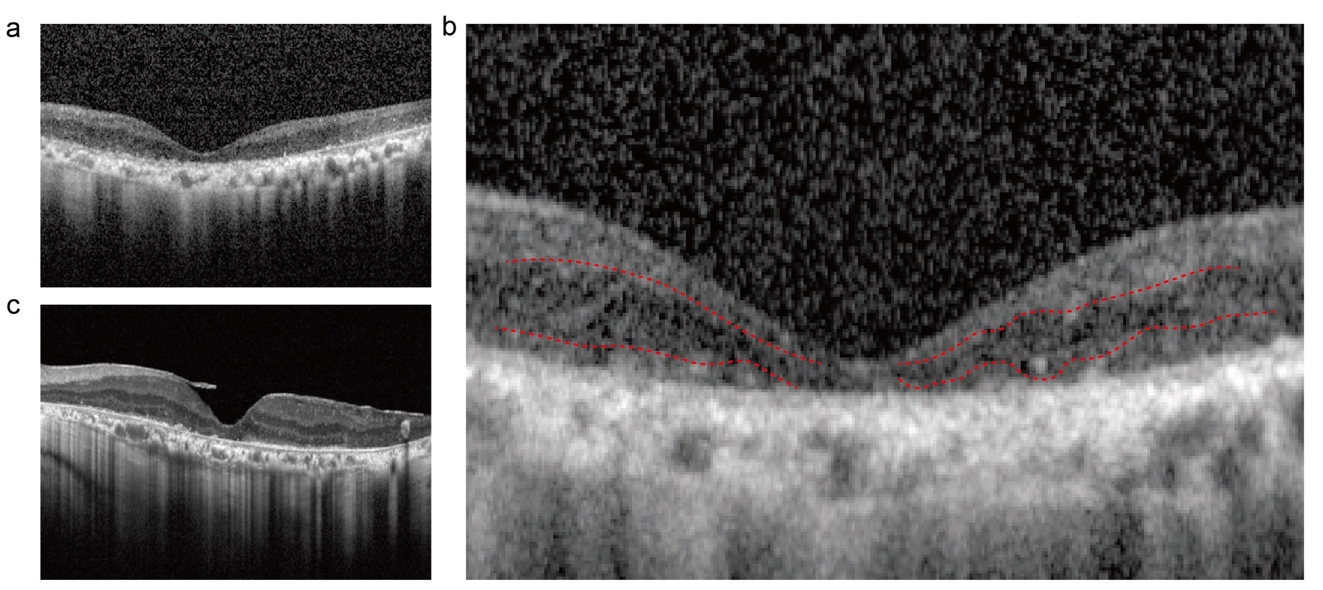

Supplemental Figure 16. Delayed diagnosis of X-linked retinoschisis due to atypical late-stage presentation mimicking retinitis pigmentosa.

(a) Optical coherence tomography (OCT) of the left eye (OS) of a male patient in his 50s harboring an *RS1* variant (c.647T>C; p.Leu216Pro). At the time of initial presentation, the patient was diagnosed with retinitis pigmentosa (RP) based on clinical appearance, and the identified *RS1* variant was considered unlikely to be causative given the perceived phenotypic discordance, although this variant is previously reported as a causative variant of X-linked retinoschisis (XLRS). (b) Magnified OCT image of the same left eye, with red dotted lines delineating numerous cystic changes within the inner retinal layers. These numerous tiny cystic cavities could be associated with XLRS, a finding that may be subtle and easily overlooked in older patients in whom the classical foveal schisis of XLRS has partially resolved and the overall retinal appearance has evolved to resemble end-stage RP. (c) OCT of an age-matched male patient with RP caused by biallelic *EYS* variants, demonstrating generalized photoreceptor layer atrophy without evidence of intraretinal cystic changes, illustrating the phenotypic distinction between typical RP and the late-stage XLRS presentation shown in panels (a) and (b). This case highlights the diagnostic challenge posed by late-presenting XLRS, in which advanced retinal degeneration can obscure the characteristic features of the disease. The *RS1* variant was initially deprioritized during exome sequencing analysis due to clinical misclassification as RP. Re-evaluation through genome sequencing combined with deep phenotyping enabled the correct reclassification of this patient as XLRS, underscoring the importance of integrating detailed retinal imaging with genomic data in the diagnostic workup of inherited retinal diseases.

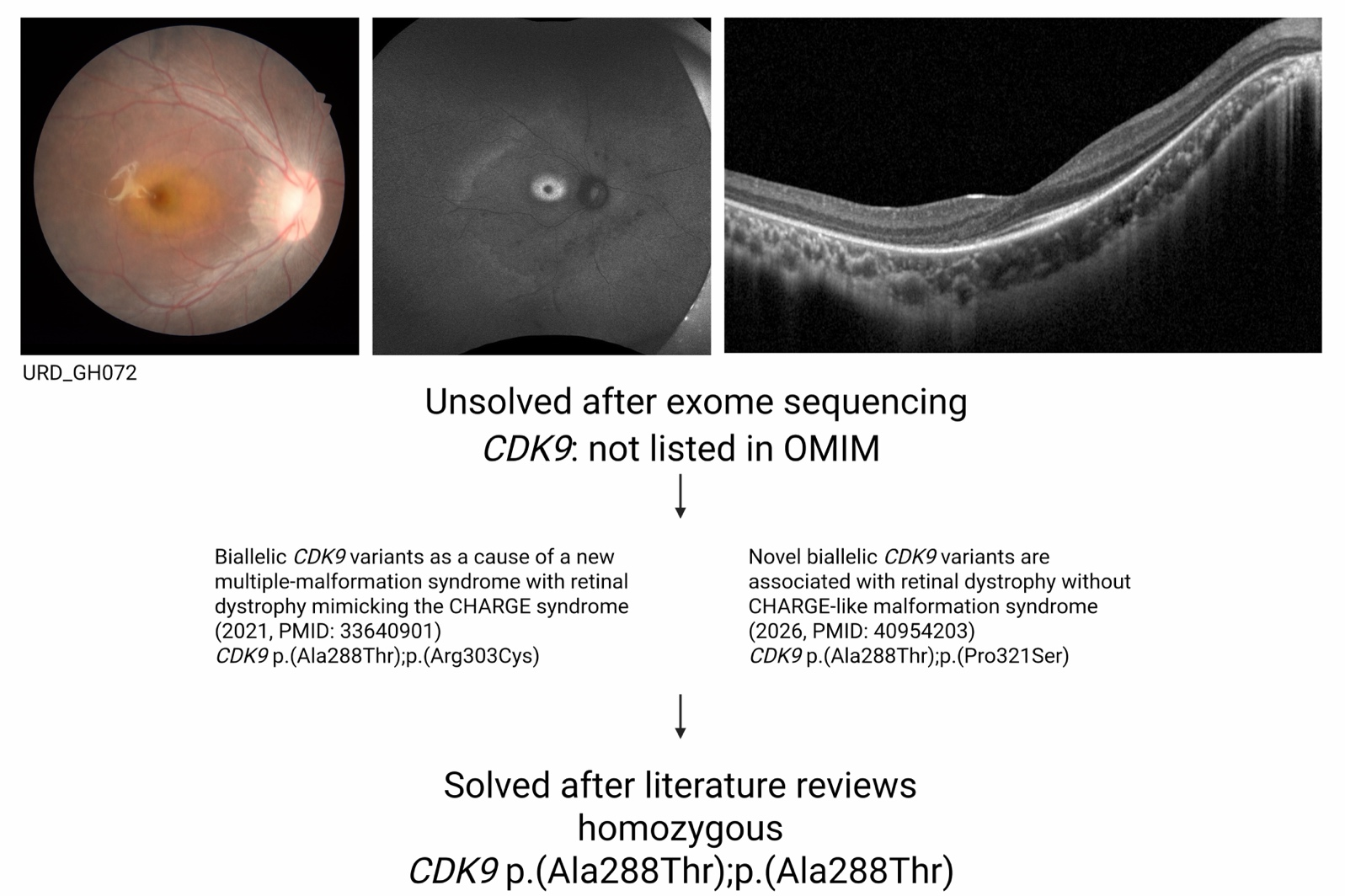

Supplemental Figure 17. Molecular re-interpretation enabled by literature update: a case of biallelic *CDK9* variants identified as a novel cause of retinal dystrophy.

(Top) Multimodal retinal imaging of patient URD_GH072. From left to right: color fundus photograph showing granular retinal dystrophy with fovea sparing; fundus autofluorescence image demonstrating a ring of increased autofluorescence surrounding the fovea, with generalized hypofluorescence and patchy dark hypo-lesions in the retina; and optical coherence tomography demonstrating extrafoveal loss of the ellipsoid zone with preserved outer nuclear layer architecture at the fovea, consistent with a rod-predominant retinal dystrophy phenotype. (Bottom) Schematic of the diagnostic journey. The patient (URD_GH072) remained unsolved after exome sequencing, as *CDK9* was not listed in OMIM as a disease-causing gene at the time of initial analysis. Compound heterozygous *CDK9* variants p.(Ala288Thr);p.(Arg303Cys) were subsequently reported in 2021 (PMID: 33640901) as causative of a novel multiple-malformation syndrome with retinal dystrophy mimicking CHARGE syndrome. A further publication in 2026 (PMID: 40954203) described novel biallelic *CDK9* variants p.(Ala288Thr);p.(Pro321Ser) associated with retinal dystrophy without CHARGE-like features, broadening the phenotypic spectrum. In light of these literature updates, the homozygous *CDK9* p.(Ala288Thr);p.(Ala288Thr) variant identified in this patient was re-interpreted as the likely molecular diagnosis, resolving the case.

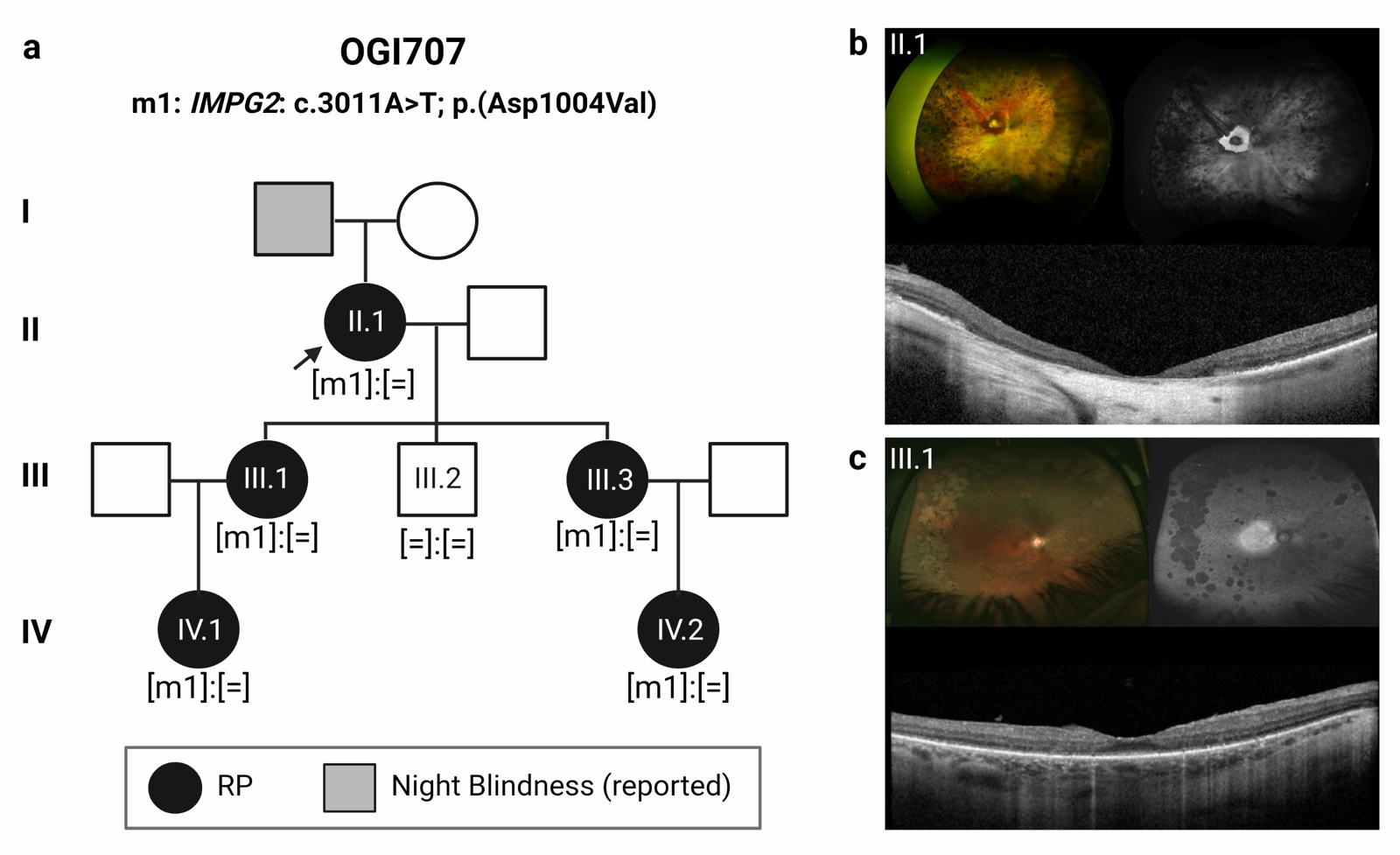

Supplemental Figure 18. Autosomal dominant retinitis pigmentosa segregating with the heterozygous *IMPG2* variant c.3011A>T; p.(Asp1004Val) in family OGI707.

(a) Pedigree of family OGI707. The proband (II.1, arrow) and four affected relatives diagnosed with RP (III.1, III.3, IV.1 and IV.2) are heterozygous for *IMPG2* c.3011A>T; p.(Asp1004Val) (m1), whereas the unaffected III.2 carries two reference alleles. The proband's father (I.1) reportedly had night blindness but was not examined or genotyped. Filled symbols, RP; grey symbol, reported night blindness; [=], reference allele. (b) Ultra-widefield fundus photograph (left), fundus autofluorescence (FAF, right) and optical coherence tomography (OCT; bottom) of the proband (II.1) in her 70s. The images show widespread bone-spicule pigmentation and vessel attenuation, diffuse loss of autofluorescence with a remaining perifoveal autofluorescent ring, and severe outer retinal thinning with loss of the ellipsoid zone on OCT. (c) Corresponding images of III.1 in her 50s. The images show mid-peripheral bone spicules and patches of chorioretinal atrophy, a macular hyperautofluorescent region on FAF with an unusual lattice-like peripheral pattern, and ellipsoid zone attenuation on OCT.
